# Identifying the climate and ecological drivers to forecast dengue at infra-municipal scales

**DOI:** 10.64898/2026.12.27.26371367

**Authors:** Gabriel Vian, Denise Cammarota, Renato Mendes Coutinho, Karina Ramos dos Santos, Lincoln Suesdek, Roberto André Kraenkel

## Abstract

**Background:** Dengue control is deployed neighbourhood by neighbourhood, but surveillance data are rarely available at that scale, and which local factors should guide it remains uncertain. Using a multivariable approach at the intra-municipal scale, we aimed to identify factors associated with dengue incidence in Santos, Brazil.

**Methods:** We assembled a neighbourhood–month panel (48 spatial units; 2012–21) of notified dengue cases, *Aedes aegypti* trap counts, minimum temperature, a susceptibility index, land surface temperature and vegetation (NDVI) anomalies, and eight census indicators. Because many of these factors are correlated, we fitted 12 zero-inflated negative binomial Bayesian hierarchical models built from alternative sets of non-collinear covariates, and compared their fit, cross-validated prediction, and stability of relative risks (RRs).

**Findings:** The two leading models were statistically indistinguishable. In the best model, the susceptibility index (RR per SD 2·653 [95% CrI 2·466–2·850]), lack of a sewage connection (1·441 [1·334–1·553]), mosquito abundance at a three-month lag (1·238 [1·159–1·320]), and minimum temperature at a one-month lag (1·213 [1·011–1·442]) were associated with higher incidence, and population density with lower incidence (0·840 [0·788–0·895]). Lack of a sewage connection was the most stable socioeconomic association. In the second-ranked model, NDVI (0·821 [0·761–0·885]) and household income (0·808 [0·761–0·856]) were associated with lower incidence. The best model detected high-incidence neighbourhood–months with an area under the ROC curve of 0·884.

**Interpretation:** Sanitation deficits indicate where dengue concentrates, whereas the susceptibility index and climatic and vector indicators indicate when transmission rises. Combining both could help to target surveillance and vector control within cities.

**Funding:** Fundação Butantan; CAPES; CNPq; FAPESP.

Research in context

Evidence before this study
We searched PubMed, Europe PMC (including preprints), Scopus, LILACS, and SciELO from database inception to Dec 2, 2026, without language restrictions, for titles and abstracts containing “dengue” AND (“intra-urban” OR “intraurban” OR “neighbourhood(s)” OR “neighborhood(s)” OR “census tract(s)” OR “intra-municipal”) AND (“socioeconomic” OR “sanitation” OR “sewage” OR “land surface temperature” OR “vegetation” OR “NDVI” OR “entomological” OR “mosquito abundance”) AND “incidence”. We included primary studies relating human dengue cases or infection in sub-municipal units to at least one socioeconomic, environmental, climatic, or vector covariate. Of 71 unique records (163 before deduplication), 43 studies were eligible (38 from Latin America, 27 from Brazil), 14 of which were retrieved only from databases other than PubMed. Most were ecological analyses of a single outbreak or pooled period; 24 considered a single domain of covariates, and 11 analysed incidence over both space and time. Higher incidence in more deprived areas was the most frequent finding, but socioeconomic associations were null or reversed in several settings, and the few environmental associations depended on local context. Vector data entered nine studies; three combined them with socioeconomic indicators over time, and only one, a preprint, also included environmental and climatic covariates. Few studies examined whether associations persisted across alternative models. We did not apply a formal risk-of-bias tool, but most studies relied on notified cases in ecological designs, which are prone to ecological bias and to under-ascertainment that may follow socioeconomic gradients; heterogeneity in designs, spatial units, and covariates precluded a pooled estimate. A previous causal analysis in Santos identified the roles and optimal lags of climate, mosquito abundance, and susceptibility, but only for the municipality as a whole.

Added value of this study
Dengue control is allocated within cities, but the evidence to guide that allocation is fragmented. We combined a decade of trap-based vector surveillance at neighbourhood resolution with census, satellite, climatic, and susceptibility data in a single Bayesian hierarchical framework. Because urban factors are strongly correlated, we did not rely on one model: we fitted 12 models built from alternative sets of non-collinear covariates and assessed how stable each association was across them. This separates associations that persist across models from those that depend on covariate choice. Among the covariates, the susceptibility index had the largest association with incidence; lack of a sewage connection was the strongest and most stable association among neighbourhood characteristics; and, as expected, greener neighbourhoods had lower incidence and hotter neighbourhoods had higher incidence.

Implications of all the available evidence
Even in an endemic city with near-universal sanitation coverage, the residual sanitation deficit and the wider socioeconomic gradient indicate where dengue concentrates, whereas the susceptibility index and climatic and vector data indicate when transmission rises. Intra-municipal risk stratification could therefore consider sanitation and socioeconomic indicators alongside case, vector, and climate data. The approach can be applied in other cities with neighbourhood-level surveillance, and its value for prospective targeting should be tested.

## Introduction

Dengue is the most prevalent arboviral infection worldwide. It caused an estimated 37·5 million symptomatic infections and 52 700 deaths in 2023, with more than 70% of those infections in Latin America and the Caribbean. ^1^ In 2024, the highest burden on record, cases were reported from more than 100 countries, and Brazil alone reported over 10 million. ^2^

Dengue is monitored nationally but controlled locally. Traps are installed, breeding sites removed, insecticides applied, and *Wolbachia*-carrying mosquitoes released in particular neighbourhoods, and resources rarely allow the same intensity of control across a whole city. Risk stratification within cities, to concentrate sustained efforts where transmission risk is highest, has therefore been proposed as an alternative to reactive control, ^3^ and Brazil has incorporated intra-municipal stratification into its national guidelines. ^4^ Such targeting depends on a question that municipal data cannot answer: which measurable characteristics of a neighbourhood indicate where, and when, dengue incidence will be high?

Current evidence answers this question only in part. Over time, dengue responds to temperature, which governs mosquito survival and viral transmission; ^5^ to rainfall, which creates larval habitats but can also wash them out; ^6^ and to population susceptibility, which conditions the effect of both. ^7^ Across neighbourhoods, it has been associated with heat islands, ^8,9^ population density and verticalisation, ^9,10^ poverty,^10,11^ and access to sewerage. ^10,12^ Many of these neighbourhood characteristics can be acted upon. Investment in sanitation, piped water, and housing can remove larval habitats and reduce contact between people and the vector; ^13,14^ better management of urban vegetation has been proposed to reduce dengue risk, particularly in vulnerable neighbourhoods; ^14^ and vector control can be concentrated where traps capture the most mosquitoes. Climate and susceptibility can signal when to intensify these efforts. However, few studies have examined these temporal and spatial drivers together,^15^ partly because open surveillance data in Brazil are aggregated by municipality.^16^ Moreover, urban disadvantages tend to cluster in the same places, so an association found in one model might reflect the choice of covariates rather than a consistent pattern. Cities therefore lack consistent evidence on which of these actions to prioritise, and in which neighbourhoods.

Santos, Brazil, has the data needed to address this question. The city is endemic for dengue and has maintained about 400 georeferenced mosquito traps for more than 10 years. It also harbours the country’s largest port, where the genetic diversity of *Aedes aegypti* suggests recent introductions of the vector,^17^ in line with the proposed role of Brazilian harbours in its spread; ^18^ seaports have been highlighted as priority sites for arboviral surveillance. ^19^ A previous study in Santos identified the optimal lags of climate, susceptibility, and mosquito abundance in dengue transmission, but only for the municipality as a whole. ^20^

In this study, we aimed to identify which elements of the urban ecology of Santos are associated with dengue incidence at the intra-municipal scale. We brought together, for each neighbourhood and month over a decade, notified dengue cases, mosquito trap counts, satellite-derived land surface temperature (LST; a proxy for heat islands) and normalised difference vegetation index (NDVI; a proxy for vegetation cover), and census socioeconomic indicators, along with municipal minimum temperature and a susceptibility index. Because many of these factors are strongly correlated, we did not rely on a single model: we designed a framework to fit and rank Bayesian hierarchical models built from alternative sets of non-collinear covariates, and to assess how stable each association is across them. This shows which associations hold when the other covariates change, and can help cities to decide where to invest first in sanitation, urban greening, and vector control.

## Methods

### Study design and setting

We did an ecological spatiotemporal study in Santos, a coastal municipality in São Paulo State with 418 608 inhabitants in the 2022 census ^21^ and a tropical climate of hot, rainy summers and drier winters. Its urban, insular region contains 60 official neighbourhoods and most of the population, dengue cases, and vector surveillance, ^22^ so the analysis was restricted to these neighbourhoods over 2012–21 (120 months). The structure of the trap network is detailed in Supplementary Section S1.4. Ethics approval was not required because the study used only secondary surveillance data aggregated by neighbourhood and month, with no individual-level or identifiable information, in accordance with Resolution 510/2016 of the Brazilian National Health Council.

### Data sources and spatial units

All sources were assembled into a single neighbourhood–month panel (table 1). Monthly dengue cases notified to the Notifiable Diseases Information System (SINAN) and monthly *Ae aegypti* trap counts, with the number of traps in operation, were obtained for each neighbourhood from the Santos municipal health surveillance service. Neither dataset is publicly available at this resolution; the vector data were provided on request and have also been analysed at the municipal level. ^20^ Population and socioeconomic indicators were extracted from the 2010 census of the Brazilian Institute of Geography and Statistics (IBGE), ^23^ and the neighbourhood shapefile was obtained from the municipality.^22^ LST and NDVI were derived from Landsat imagery,^24^ and minimum temperature was obtained from the Mosqlimate platform (ERA5 reanalysis). ^25^ The susceptibility index was taken from Cammarota and colleagues. ^20^ The calculation and sources of the socioeconomic indicators are given in Supplementary Section S1.1 (Supplementary Tables S1 and S2). Neighbourhood names were standardised for exact matching, and every join was audited for unmatched records, including areas left with zero or missing population (Supplementary Section S1.3). The module-by-module pipeline is described in Supplementary Sections S1.1, S1.4, S1.5, S1.6, and S1.7.

**Table 1.** Predictors entering the model.

| Predictor | Role | Variation | Source |
|---|---|---|---|
| *Outcome* |  |  |  |
| Dengue cases | Outcome | Neighbourhood–month | Municipal surveillance (SINAN) |
| *Population* |  |  |  |
| Population | Offset | Neighbourhood | IBGE 2010 census<sup>23</sup> |
| *Entomological* |  |  |  |
| Mosquito abundance (trap count) | Covariate, 3-month lag | Neighbourhood–month | Municipal surveillance |
| *Climatic* |  |  |  |
| Minimum temperature | Covariate, 1-month lag | Municipality–month | Mosqlimate/ERA5<sup>25</sup> |
| *Susceptibility* |  |  |  |
| Proxy-for-susceptibility index Λ | Covariate, 2-month lag | Municipality–month | Previous study of Santos<sup>20</sup> |
| *Environmental (time-invariant spatial anomalies)* |  |  |  |
| NDVI anomaly | Covariate | Neighbourhood | Landsat C2 L2<sup>24</sup> |
| Land surface temperature anomaly | Covariate | Neighbourhood | Landsat C2 L2<sup>24</sup> |
| *Socioeconomic (time-invariant, IBGE 2010 census)* |  |  |  |
| Population density | Covariate | Neighbourhood | IBGE<sup>23</sup> |
| Mean household income | Covariate | Neighbourhood | IBGE<sup>23</sup> |
| Residents per household | Covariate | Neighbourhood | IBGE<sup>23</sup> |
| Illiteracy | Covariate | Neighbourhood | IBGE<sup>23</sup> |
| Black and mixed-race residents | Covariate | Neighbourhood | IBGE<sup>23</sup> |
| No sewage connection | Covariate | Neighbourhood | IBGE<sup>23</sup> |
| No piped water | Covariate | Neighbourhood | IBGE<sup>23</sup> |
| No waste collection | Covariate | Neighbourhood | IBGE<sup>23</sup> |

Time-invariant covariates are assigned identically to every month of a neighbourhood. NDVI=normalised difference vegetation index. SINAN=Notifiable Diseases Information System. IBGE=Brazilian Institute of Geography and Statistics.

Neighbourhoods with no recorded population, which cannot enter an incidence-rate model because the offset diverges, and those created administratively after the 2010 census were merged recursively into the adjacent neighbourhood sharing the longest border. Composite units sum the cases, population, and extensive covariates of their constituents, and average intensive covariates weighted by population or households. This reduced the 60 neighbourhoods to 48 spatial units (Supplementary Section S1.2; Supplementary Table S3). Case counts entered untransformed as the outcome, and 2010 population as an offset, log(population*/*10^5^), whose construction and audit are described in Supplementary Section S1.3.

### Covariates

Many of the candidate covariates are strongly correlated, because urban disadvantages tend to cluster in the same neighbourhoods. Entering them together would inflate the uncertainty of their coefficients and make individual associations difficult to interpret. We therefore built alternative sets in which socioeconomic covariates were only weakly correlated with one another (absolute Pearson and Spearman correlations both below 0·4) and in which LST and NDVI never appeared together, fitted one model to each set, and assessed how stable each association was across models (see Statistical analysis).

For neighbourhoods without a trap (as distinct from a trap recording zero mosquitoes), the monthly count was imputed as the mean of contiguous neighbourhoods with a trap in the same month; this is an explicit study assumption (Supplementary Section S1.4). Mosquito abundance, the most direct available proxy for vector pressure, entered as log(count + 1) at a three-month lag, identified as optimal in a previous causal analysis of Santos; ^20^ estimates under lags of zero to five months are reported in Supplementary Section S5.3 and Supplementary Table S21.

Higher minimum temperatures accelerate larval development, increase biting frequency, and shorten the extrinsic incubation period of the virus. ^5,26^ Minimum temperature is available as a single municipal series and entered at a one-month lag, following Cammarota and colleagues; ^20^ its sensitivity to the lag is examined in Supplementary Section S5.3 and Supplementary Table S22.

Because the susceptible pool is not directly observable, we used a proxy-for-susceptibility index, Λ, taken unchanged from Cammarota and colleagues. ^20^ Λ(*t*) is calculated from municipal case counts in months *t* − 12 to *t* and reflects the susceptible fraction of the population when measured in inter-epidemic periods. ^27^ It entered at a two-month lag, so that the other covariates are estimated conditional on recent transmission history. Because the index derives partly from the outcome series, results without it and at lags of zero to four months are reported in Supplementary Section S5.2.

LST and NDVI were derived from USGS Landsat Collection 2 Level-2 Science Products (Tier 1). LST is the operational USGS surface temperature product, ^28^ and NDVI was computed from surface reflectance as (*ρ*_nir_ − *ρ*_red_)*/*(*ρ*_nir_ + *ρ*_red_).^29^ Cloud, shadow, snow, water, and fill pixels were masked with CFMask, ^30^ and scenes were screened for completeness, cloud cover, overlap, and plausibility (Supplementary Section S1.5); inter-sensor agreement and the reliability of the resulting anomaly are quantified in Supplementary Section S1.5.7. Because about half of the neighbourhood–months lacked a valid reading (Supplementary Figure S6) and monthly values would be collinear with the temperature series, both indices entered as time-invariant spatial anomalies. In each month, the value of each neighbourhood was expressed as its deviation from the city-wide mean of the same overpass, 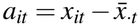, cancelling seasonal and acquisition-specific bias (two artefactual months were excluded). These anomalies were averaged with weights given by the number of valid pixels, 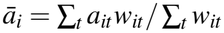 (Supplementary Section S1.5.11; Supplementary Figures S6 and S7), and standardised to a z score. The resulting spatial ordering is persistent over time (Supplementary Figure S8); the LST covariate is mapped in Supplementary Figure S9 and its NDVI counterpart in Supplementary Figure S13. We expected lower incidence in greener neighbourhoods (RR below 1 for NDVI) and higher incidence in hotter ones (RR above 1 for LST).

The eight census covariates (population density, mean household income, residents per household, illiteracy, proportion of Black and mixed-race residents, and proportions of households without a sewage connection, piped water, or regular waste collection; Supplementary Section S1.1, Supplementary Tables S1 and S2) were standardised to z scores. They represent three mechanisms behind the inverse socioeconomic gradient reported for urban dengue: ^9,11,12,31,32^ sanitation indicators index larval habitat in stored water and discarded receptacles; ^33^ income, illiteracy, and racial composition index wider deprivation, linked to exposure and to access to health care and vector control; ^10,11^ and density and residents per household index crowding, whose net effect is not settled. ^10,31^ Their common gradient is examined in Supplementary Section S2.4.

### Statistical analysis

Dengue cases *y*_*it*_ in unit *i* and month *t* were modelled with a Bayesian hierarchical spatiotemporal model fitted with integrated nested Laplace approximations (INLA) in R-INLA.^34,35^ Denoting the zero-inflated negative binomial distribution by 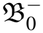,

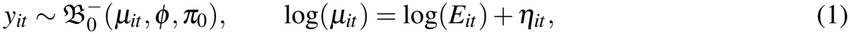

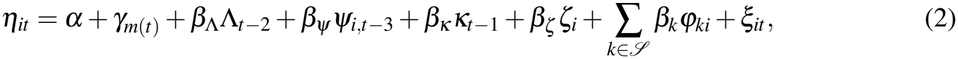

where *ϕ* is the overdispersion, *π*_0_ the probability of a structural zero, log(*E*_*it*_) the population offset, *m*(*t*) the calendar month, *ψ* log mosquito abundance, *κ* minimum temperature, *ζ*_*i*_ the environmental anomaly, and *φ*_*ki*_ the socioeconomic covariates in the retained set *S* . *ζ*_*i*_ is either LST or NDVI, which are strongly negatively correlated; *β*_*ζ*_ = 0 in models without either, including the highest-ranked one. Covariates were standardised, so each relative risk (RR), exp(*β* ), refers to a 1 SD increase. Zero-inflated and standard negative binomial likelihoods fit equivalently and return the same RRs (Supplementary Section S5.5).

Seasonality, *γ*, was a scaled cyclic second-order random walk over calendar month (a descriptive seasonal curve and the definition of the epidemiological month are given in Supplementary Section S1.7), and *ξ* a Knorr-Held type II interaction, *ξ*_*it*_ ∼ RW1(*m*(*t*)) ⊗iid(*i*), with sum-to-zero constraints, giving each unit its own smooth trajectory without imposing spatial dependence. As Λ summarises recent transmission history, no autoregressive term or year effect was included. We used penalised-complexity priors for the precisions (*U* = 1; tail probabilities 0·5, 0·01, and 0·3 for the seasonal, space–time, and overdispersion terms) and Gaussian priors with mean 0 for the intercept (precision 0·1), fixed effects (1·0), and zero-inflation parameter (0·4). Posterior hyperparameters are given in Supplementary Table S24.

Formally, the set of socioeconomic covariates admitted to each model satisfied

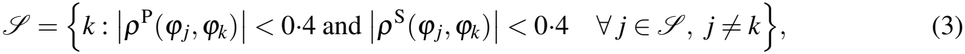

where *ρ*^P^ and *ρ*^S^ are Pearson and Spearman correlations. The correlation matrices are given in Supplementary Section S2.2 (Supplementary Figure S14; Supplementary Table S10) and the variance inflation that the rule avoids in Supplementary Section S2.3.

Twelve pre-specified covariate combinations satisfying this rule (table 2) were fitted under an identical pipeline with all structural components fixed. Their construction, the composite score, and the cross-validation procedure are described in Supplementary Section S3. Models were compared by a composite score averaging 12 min–max normalised fit and predictive metrics, including mean absolute error (MAE), root mean squared error (RMSE), and interval coverage. They were also compared by expected log predictive density (elpd) computed from conditional predictive ordinates, with paired SEs, and by the stability of each RR across models, summarised by the range and coefficient of variation (CV) of posterior means, the consistency of direction, and whether the 95% credible interval (CrI) excluded 1. Predictive metrics came from leave-one-year-out cross-validation. Detection of high-incidence months (above the 75th percentile of observed counts) was summarised by the area under the ROC curve (AUC), hit rate, and false-alarm rate. Components were also added sequentially to quantify their contribution to the deviance information criterion (DIC) and Bayesian *R*^2^. Complete results are reported in Supplementary Sections S4.1 and S4.2. Analyses used R (terra, sf, and R-INLA packages), with modular pipelines run in a Singularity container to fix library versions.

**Table 2.** Covariates included in each of the 12 candidate specifications.

| Covariate | M1 | M2 | M3 | M4 | M5 | M6 | M7 | M8 | M9 | M10 | M11 | M12 | *n* |
|---|---|---|---|---|---|---|---|---|---|---|---|---|---|
| *Socioeconomic* |  |  |  |  |  |  |  |  |  |  |  |  |  |
| Population density |  | • |  |  |  |  |  |  |  |  | • |  | 2 |
| Residents per household | • | • |  |  |  |  |  | • |  |  |  |  | 3 |
| No piped water |  |  | • | • | • |  |  |  | • |  | • | • | 6 |
| No sewage connection | • | • |  |  |  | • | • | • |  | • |  |  | 6 |
| No waste collection | • | • | • |  |  |  |  |  |  |  | • |  | 4 |
| Black and mixed-race residents |  |  |  | • |  | • |  |  |  |  |  |  | 2 |
| Mean household income |  |  |  |  | • |  | • |  | • | • |  |  | 4 |
| Illiteracy |  |  |  |  |  |  |  |  |  |  |  | • | 1 |
| *Environmental* |  |  |  |  |  |  |  |  |  |  |  |  |  |
| LST | • |  | • | • | • | • | • |  |  |  |  |  | 6 |
| NDVI |  |  |  |  |  |  |  | • | • | • |  |  | 3 |

•=included. *n* is the number of models containing each covariate, which is the sample size underlying its across-model stability assessment. Structural components (cyclic seasonal term, susceptibility index at a 2-month lag, mosquito abundance at a 3-month lag, minimum temperature at a 1-month lag, population offset, and space–time interaction) are identical in all models. LST=land surface temperature. NDVI=normalised difference vegetation index.

## Results

All 12 models converged, with composite scores ranging from 0·78 to 0·28 (Supplementary Tables S15 and S16). The two highest-ranked models were M2, with population density, residents per household, and lack of sewage connection and of waste collection, and no satellite-derived term, and M10, with NDVI, mean household income, and lack of sewage connection (table 3). They could not be distinguished (elpd difference −4·38, SE 8·22), and nine of the 12 models were within two SEs of the highest-ranked model (Supplementary Section S4.1); the sensitivity of the ordering to the composite score, and the separation between leading and trailing models, are examined in Supplementary Sections S4.1.1 and S4.1.2. M2 and M10 differed by 0·12 cases in MAE and by no more than 0·002 in Spearman correlation and AUC; their difference in composite score (0·776 *vs* 0·625) accumulated from small differences rather than from any single metric.

**Table 3.**
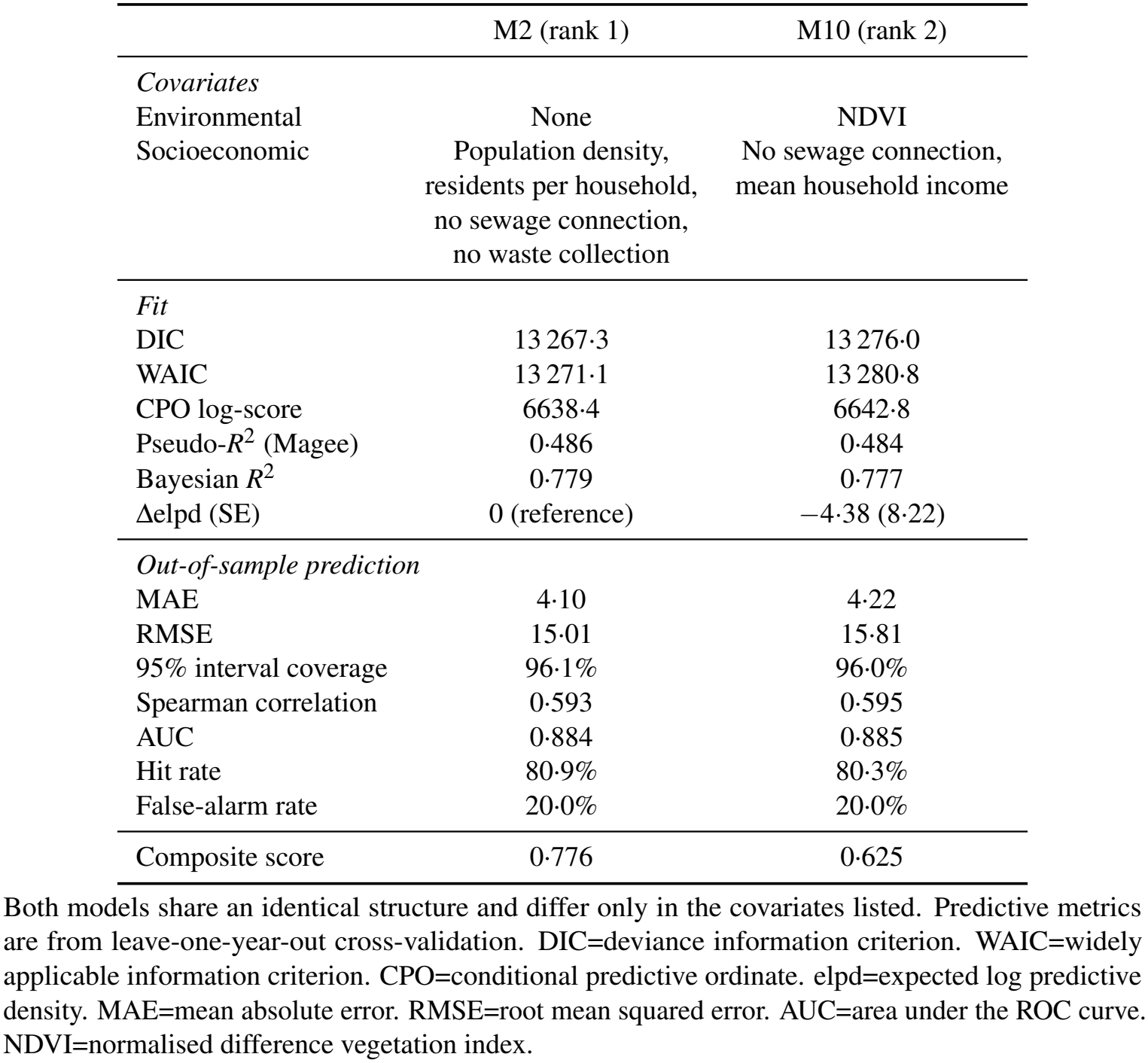
Composition and performance of the two highest-ranked specifications.

|  | M2 (rank 1) | M10 (rank 2) |
|---|---|---|
| *Covariates* |  |  |
| Environmental | None | NDVI |
| Socioeconomic | Population density, residents per household, no sewage connection, no waste collection | No sewage connection, mean household income |
| *Fit* |  |  |
| DIC | 13 267·3 | 13 276·0 |
| WAIC | 13 271·1 | 13 280·8 |
| CPO log-score | 6638·4 | 6642·8 |
| Pseudo-*R*<sup>2</sup> (Magee) | 0·486 | 0·484 |
| Bayesian *R*<sup>2</sup> | 0·779 | 0·777 |
| Δelpd (SE) | 0 (reference) | −4·38 (8·22) |
| *Out-of-sample prediction* |  |  |
| MAE | 4·10 | 4·22 |
| RMSE | 15·01 | 15·81 |
| 95% interval coverage | 96·1% | 96·0% |
| Spearman correlation | 0·593 | 0·595 |
| AUC | 0·884 | 0·885 |
| Hit rate | 80·9% | 80·3% |
| False-alarm rate | 20·0% | 20·0% |
| Composite score | 0·776 | 0·625 |

Both models share an identical structure and differ only in the covariates listed. Predictive metrics are from leave-one-year-out cross-validation. DIC=deviance information criterion. WAIC=widely applicable information criterion. CPO=conditional predictive ordinate. elpd=expected log predictive density. MAE=mean absolute error. RMSE=root mean squared error. AUC=area under the ROC curve. NDVI=normalised difference vegetation index.

Most of the improvement in fit came from two components (table 4). For M2, the cyclic seasonal term lowered the DIC by 2209 units relative to the intercept-only model and the susceptibility index by a further 877; the space–time interaction contributed 366 units and the socioeconomic block 154, whereas minimum temperature and mosquito abundance each changed it by less than 2 units. The Bayesian *R*^2^ rose from 0·102 to 0·779, with the largest single increase (0·412 to 0·731) on adding the susceptibility index. The other models showed the same pattern.

**Table 4.** Stepwise construction of the highest-ranked specification (M2)

| Step | DIC | ΔDIC | Cumulative ΔDIC | Pseudo-*R*<sup>2</sup> | Bayesian *R*<sup>2</sup> |
|---|---|---|---|---|---|
| Intercept only | 16 876·0 | .. | .. | 0·000 | 0·102 |
| + Seasonality | 14 666·8 | −2209·2 | −2209·2 | 0·326 | 0·400 |
| + Minimum temperature | 14 666·1 | −0·7 | −2209·9 | 0·327 | 0·402 |
| + Mosquito abundance | 14 664·5 | −1·6 | −2211·5 | 0·327 | 0·412 |
| + Susceptibility index | 13 787·5 | −877·0 | −3088·6 | 0·424 | 0·731 |
| + Socioeconomic block | 13 633·4 | −154·0 | −3242·6 | 0·440 | 0·729 |
| + Space–time interaction | 13 267·3 | −366·1 | −3608·7 | 0·486 | 0·779 |

ΔDIC is relative to the preceding step; cumulative values are relative to the intercept-only model. Negative values indicate improved fit. DIC=deviance information criterion.

Posterior RRs for the two leading models are shown in table 5 and figure 1; estimates for every covariate in every model are given in Supplementary Table S17 and Supplementary Section S4.2. In M2, the susceptibility index had the largest association (RR 2·653 [95% CrI 2·466–2·850] per SD), followed by mosquito abundance (1·238 [1·159–1·320]) and minimum temperature (1·213 [1·011–1·442]), whose interval approached the null. Lack of a sewage connection had the strongest socioeconomic association (1·441 [1·334–1·553]); population density (0·840 [0·788–0·895]) and lack of waste collection (0·923 [0·868–0·982]) had RRs below 1, and the interval for residents per household included the null (1·066 [0·997–1·137]).

**Figure 1.**
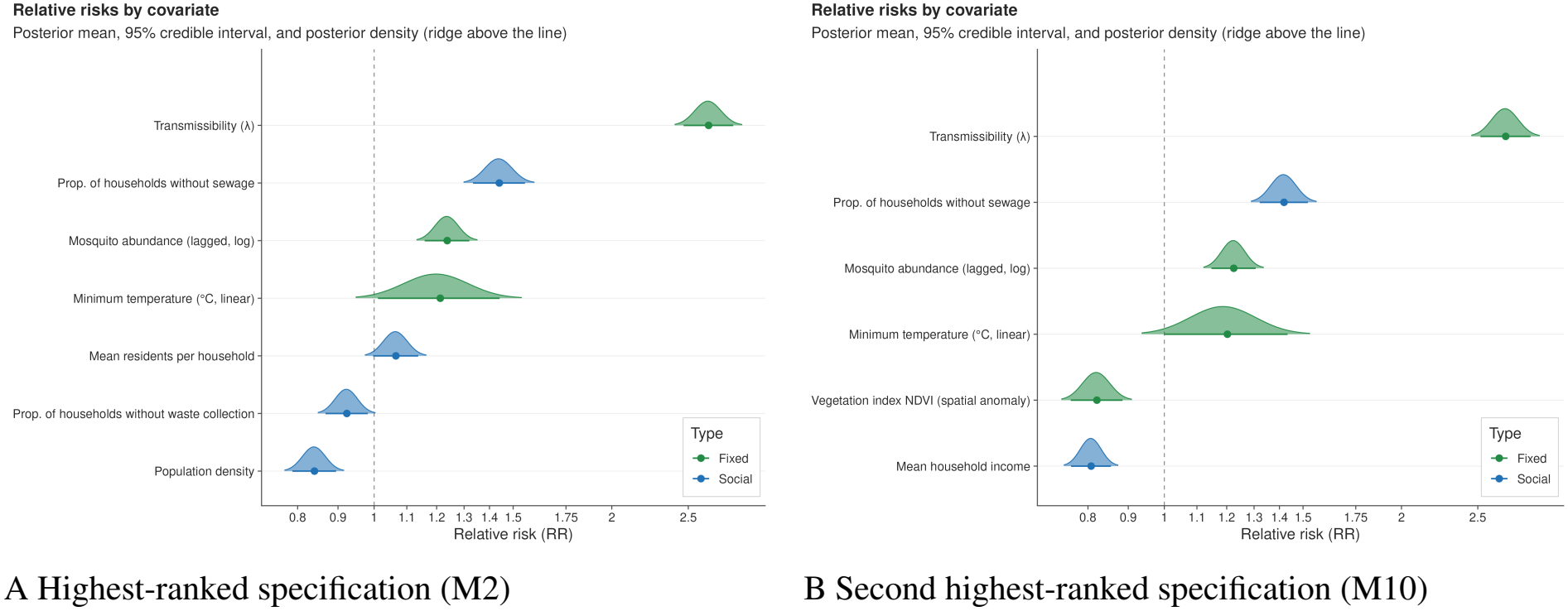
Posterior relative risks for the two highest-ranked specifications Points are posterior means and horizontal bars 95% credible intervals; the density above each bar is the posterior distribution of the relative risk. The dashed vertical line marks the null value of 1. The panels do not contain the same covariates: M2 carries four socioeconomic terms and no satellite-derived covariate, whereas M10 carries NDVI, absence of a sewage connection, and mean household income. NDVI=normalised difference vegetation index.

**Table 5:** Posterior relative risks for the two highest-ranked specifications.

| Covariate | M2 (rank 1) | M10 (rank 2) |
|---|---|---|
| Susceptibility index (Λ, lag 2) | 2·653 (2·466–2·850) | 2·712 (2·519–2·917) |
| Mosquito abundance (log, lag 3) | 1·238 (1·159–1·320) | 1·225 (1·148–1·306) |
| Minimum temperature (lag 1) | 1·213 (1·011–1·442) | 1·203 (0·9996–1·434) |
| No sewage connection | 1·441 (1·334–1·553) | 1·419 (1·322–1·521) |
| Residents per household | 1·066 (0·997–1·137) | .. |
| No waste collection | 0·923 (0·868–0·982) | .. |
| Population density | 0·840 (0·788–0·895) | .. |
| Mean household income | .. | 0·808 (0·761–0·856) |
| NDVI | .. | 0·821 (0·761–0·885) |

Data are relative risk (95% credible interval), computed as E[exp(*β*)] from the transformed posterior marginal, per 1 SD increase in the covariate. ..=covariate not included in that specification. NDVI=normalised difference vegetation index.

M10 closely reproduced every shared term, with each point estimate inside the other model’s CrI: susceptibility index 2·712 (2·519–2·917), mosquito abundance 1·225 (1·148–1·306), and lack of a sewage connection 1·419 (1·322–1·521). Minimum temperature was almost identical (1·203 [0·9996–1·434]), but its lower limit fell just below 1, so whether its interval excludes 1 depends on the model, although the estimate hardly changes. Mean household income (0·808 [0·761–0·856]) and NDVI (0·821 [0·761–0·885]) both had RRs below 1.

Across models (table 6; Supplementary Sections S4.2.1, S4.2.2, and S4.2.3; Supplementary Table S18), the susceptibility index was the least variable term (CV 1·3% across 12 models), followed by lack of a sewage connection (2·5% across six models). Both environmental terms were associated with incidence in the expected direction, and their intervals excluded 1 in every model containing them: incidence was higher in hotter neighbourhoods (LST: mean RR 1·156, range 1·123–1·203, six models) and lower in greener ones (NDVI: 0·816, 0·781–0·845, three models). Minimum temperature (1·199–1·274, 12 models), residents per household, and mosquito abundance (1·014–1·238, 12 models) had RRs above 1 in every model, but their intervals did not always exclude 1. Lack of waste collection was the only covariate whose direction changed (0·923–1·083, four models), and its RR below 1 in M2 was contrary to expectation. Its estimates, and the reasons for not interpreting it, are set out in Supplementary Section S4.2.4. Covariates entering only one or two models are reported in Supplementary Section S4.2.5.

**Table 6:** Variation of each covariate’s relative risk across the specifications in which it appears.

| Covariate | *n* | Mean RR | Range | CV | Same direction | CrI excludes 1 in all models |
|---|---|---|---|---|---|---|
| Susceptibility index | 12 | 2·687 | 2·626–2·735 | 1·3% | Yes | Yes |
| No sewage connection | 6 | 1·457 | 1·419–1·521 | 2·5% | Yes | Yes |
| Minimum temperature | 12 | 1·235 | 1·199–1·274 | 2·6% | Yes | No |
| Land surface temperature | 6 | 1·156 | 1·123–1·203 | 2·7% | Yes | Yes |
| NDVI | 3 | 0·816 | 0·781–0·845 | 4·0% | Yes | Yes |
| Population density | 2 | 0·815 | 0·789–0·840 | 4·4% | Yes | Yes |
| Residents per household | 3 | 1·127 | 1·066–1·173 | 4·9% | Yes | No |
| Mean household income | 4 | 0·800 | 0·742–0·857 | 5·9% | Yes | Yes |
| Black and mixed-race residents | 2 | 1·198 | 1·139–1·257 | 6·9% | Yes | Yes |
| Mosquito abundance | 12 | 1·149 | 1·014–1·238 | 7·0% | Yes | No |
| No waste collection | 4 | 0·989 | 0·923–1·083 | 7·1% | No | No |
| No piped water | 6 | 1·293 | 1·159–1·391 | 7·8% | Yes | Yes |

*n* is the number of models containing the covariate. Mean, range, and coefficient of variation (CV) refer to the posterior means across those models, not to any credible interval (CrI). Covariates are ordered by increasing dispersion; the horizontal rule separates those whose point estimates varied by less than 5% from those that varied by more, a presentational convention with no inferential meaning. RR=relative risk. NDVI=normalised difference vegetation index.

In cross-validation, the highest-ranked model had an MAE of 4·10 cases per neighbourhood–month, an RMSE of 15·01, 96·1% empirical coverage of the 95% predictive interval (slightly above nominal), and a Spearman correlation of 0·593 between observed and predicted counts. For high-incidence months, the AUC was 0·884, the hit rate 80·9%, and the false-alarm rate 20·0%. When predictions were aggregated across the study area, the two leading models were almost indistinguishable (figure 2). In 2020, both predicted more cases than were notified.

**Figure 2.**
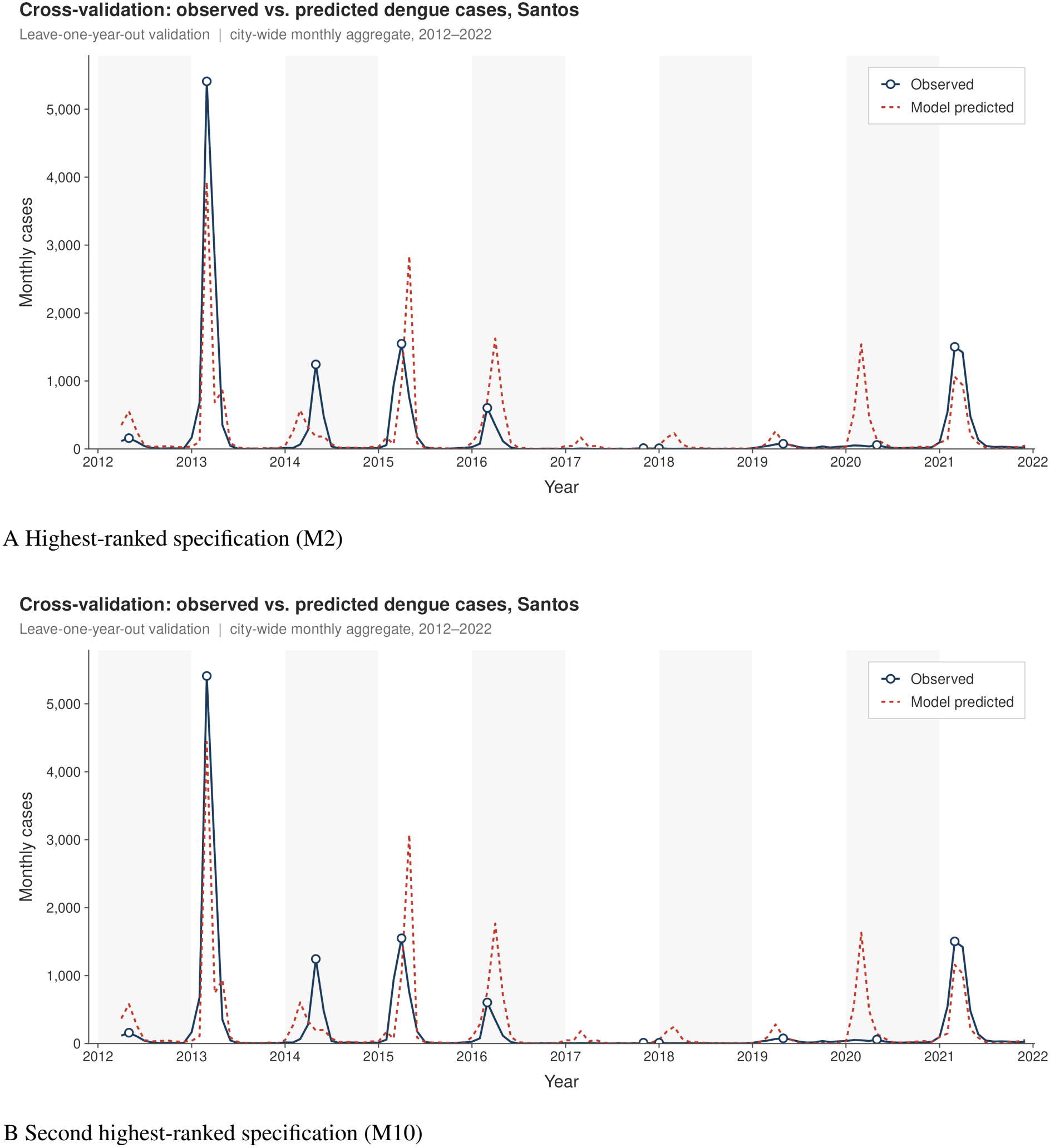
Observed and cross-validated predicted monthly dengue counts, aggregated across the study area Each predicted value comes from a model refitted with the corresponding calendar year masked. Open circles mark the observed annual maximum. The two series are close to indistinguishable at this aggregation, consistent with the difference of 0·12 cases in mean absolute error between the models (table 3).

## Discussion

In this neighbourhood-level analysis of a decade of dengue surveillance in Santos, 12 models were built from non-collinear covariates, and nine of them were within two SEs of the best. Among the covariates, the susceptibility index contributed most to fit and had the largest association with incidence. Among neighbourhood characteristics, lack of a sewage connection had the strongest and most stable association. Mosquito abundance and minimum temperature were positively associated with incidence. As expected, incidence was lower in greener neighbourhoods and higher in hotter ones. The best model identified four of every five high-incidence neighbourhood–months at a one-in-five false-alarm rate.

The ranking itself is uncertain, reflecting many small differences and some sensitivity to the criteria used (Supplementary Section S4.1), but the four estimates shared by M2 and M10 moved very little when the other covariates changed.

The susceptibility index had the largest and most stable association and produced the largest single gain in Bayesian *R*^2^. Its magnitude should be interpreted with caution, because its reading as a susceptibility proxy holds in inter-epidemic periods. ^27^ It uses only past cases and, at a two-month lag, does not limit the forecasting horizon. Removing it or changing its lag leaves the socioeconomic estimates essentially unaffected, whereas minimum temperature is the term most sensitive to this choice (Supplementary Section S5.2).

Minimum temperature was associated with higher incidence in all 12 models, as expected from the thermal biology of *Ae aegypti* and the shorter extrinsic incubation of the virus at higher temperatures. ^5,26^ However, the association was weaker and less certain than we had anticipated: its lower credible limit fell just above 1 in M2 and just below 1 in M10. Two features of the analysis could explain this. The single city-wide series supplies no spatial variation, and it competes with the seasonal term for the same signal, which is consistent with its negligible contribution to fit once seasonality had been included. The estimate varied little between models (CV 2·6%), but it was the one most affected by the treatment of the susceptibility index and by the choice of lag (Supplementary Section S5.3), and should be interpreted with caution. These results do not imply that temperature is unimportant for dengue in Santos, because part of its effect is probably captured by the seasonal term.

The RR for mosquito abundance was above 1 in all 12 models, as predicted *a priori*. Its magnitude was less stable (CV 7·0%), but this variation is largely explained by which sanitation indicator accompanies it (Supplementary Table S17). The three-month lag was fixed *a priori* from incubation periods, the interval to notification, ^26^ and the optimal lag previously identified for this series; ^20^ under alternative lags, the best-fitting lag is not the one at which the association is strongest (Supplementary Section S5.3).

Lack of a sewage connection had the largest and most stable socioeconomic association, and the socioeconomic block contributed more to fit than either mosquito abundance or minimum temperature, consistent with literature linking deficient sanitation to dengue through larval habitat in stored water and poorly drained surfaces. ^9,12,32^

If this coefficient absorbed variation belonging to density, occupancy, or waste collection, removing those terms in M10 should have inflated it, yet it changed by less than 2%. The principal component analysis is consistent with this (Supplementary Section S2.4): sanitation indicators load mainly on a second component, separate from the affluence axis carrying income, density, illiteracy, and racial composition. When the socioeconomic covariates of M1 were replaced with the two components, incidence was lower in areas with better sanitation (RR 0·768 [0·731–0·807]) and in more affluent areas (0·854 [0·827–0·880]). This is not evidence of causation: a time-invariant covariate from one census cannot be separated from other characteristics with the same spatial pattern, nor from the absence of piped water, which loads on the same component and is nearly interchangeable with it (Supplementary Sections S2.2 and S2.5). The estimate is best read as an association with the sanitation deficit as a whole.

Mean household income followed the inverse socioeconomic gradient reported elsewhere ^11,12^ and was reasonably consistent across models (CV 5·9%). Because income and sanitation are estimated jointly, each coefficient is conditional on the other, and income indexes a persistent spatial gradient rather than a household exposure (Supplementary Section S4.2.3).

The inverse association with population density, also reported in other cities, ^9,10^ has been attributed to verticalisation: densely built, paved areas have fewer detached houses, empty plots, and unpaved yards, and thus fewer outdoor breeding sites, ^36^ and in São Paulo State the mosquito is generally confined to the first four storeys of buildings. ^8^ Lack of waste collection, contrary to expectation, ^33^ had an RR below 1 in M2, but its estimates ranged from 0·923 to 1·083 across four models, with two intervals excluding 1 in opposite directions; we regard it as not identified in these data and do not interpret it (Supplementary Section S4.2.4).

NDVI (RR 0·821 in M10) and LST (mean RR 1·156 across six models) were associated with incidence in the directions we expected, and the two findings agree, because vegetated surfaces are cooler and the two indices are strongly negatively correlated (Supplementary Section S4.2.2). They are also biologically plausible: *Ae aegypti* is highly synanthropic and breeds in artificial containers that are more abundant in built-up areas, ^37^ and warmer neighbourhoods with more impervious surface favour vector population growth. ^8,9,31^ As time-invariant anomalies, both describe persistent spatial contrasts rather than effects of change over time, a parametrisation supported by the persistence of the spatial ranking (Supplementary Section S1.5). Measurement error biases them towards the null: with an inter-sensor reliability of 0·96 for the NDVI anomaly (Supplementary Section S1.5.7), attenuation is about 4% for NDVI and 9% for LST, and correction would move the RRs to roughly 0·814 and 1·173, further from 1.

This study has limitations. The design is observational, so the associations cannot be read as causal. All models share the same structure, likelihood, and temporal dependence, so their agreement reflects robustness to covariate choice only, although the likelihood family did not alter the estimates and the choice of exposure lags affected mainly minimum temperature (Supplementary Sections S5.5 and S5.3). Census covariates from 2010 are treated as fixed over a decade and describe an average spatial contrast. Estimates refer to merged units (Supplementary Section S1.2), and informal settlements and stilt housing over water are poorly captured by area-based measures. The proportion of Black and mixed-race residents was used only as a marker of structural deprivation, for which race may be a surrogate. Some mosquito counts were imputed (Supplementary Section S1.4), and half of the neighbourhood–months lacked satellite data. Dengue is probably under-notified, and if ascertainment follows the socioeconomic gradient, part of the associations, particularly for income, may reflect care-seeking rather than incidence. ^38^ Under-notification was probably greater during the COVID-19 pandemic, which might partly explain why both leading models predicted more cases than were notified in 2020. In most Brazilian states, the gap between expected and observed dengue cases in early 2020 was attributed largely to under-reporting, ^39^ but pandemic restrictions were also associated with lower dengue risk in Latin America and southeast Asia. ^40^ Our data cannot separate these explanations. Finally, cross-validation uses later years to estimate the smooth temporal components, so performance is explanatory rather than pure forecasting skill.

Our findings are relevant to how dengue control is organised. Risk stratification within cities has been proposed to concentrate interventions where transmission risk is highest, ^3^ and the Brazilian guidelines that recommend it already list water availability and family income among the factors that characterise priority areas. ^4^ In Santos, sanitation coverage is near-universal and the deficit is concentrated in a few areas. Sanitation and socioeconomic indicators could therefore be a standing criterion for where to maintain surveillance and control, whereas the susceptibility index, mosquito abundance, and temperature inform when to intensify them. Mosquito abundance added little to fit, but it is the only one of these measured in each neighbourhood and the direct target of vector control. The framework could become a tool for spatial targeting, although real-time forecasting requires prospective validation that withholds all future information. Analysis at the intra-municipal scale can reveal local dynamics that municipal averages conceal, and similar studies in other endemic cities would show whether these patterns hold elsewhere and could inform national policy.

## Data Availability

Monthly dengue case counts and vector surveillance data, aggregated by neighbourhood and month, were obtained from the Santos municipal health surveillance service. They are not publicly available at this spatial resolution and may be requested directly from the Santos Municipal Health Department. Climatic variables are openly available through the Mosqlimate platform, Landsat Collection 2 Level-2 Science Products from the US Geological Survey, and socioeconomic and demographic indicators from the 2010 Brazilian census. The pipeline used to derive the land surface temperature and NDVI covariates is available at https://github.com/G-Vian/landsat-ndvi-lst.

## Contributors

GV was responsible for study concept and data collection. GV, DC and RMC collected and analysed data and interpreted results. KRDS and LS performed data cleaning and interpreted results. RAK supervised the team and contributed to study conceptualisation. GV and DC accessed and verified the data. All authors have confirmed full access to all study data and were responsible for the decision to submit the manuscript for publication.

## Data sharing

Monthly dengue case counts at the neighbourhood level, notified to SINAN, and entomological surveillance data (*Ae aegypti* trap counts and number of traps per neighbourhood–month) were obtained from the Santos municipal health surveillance service. Neither dataset is publicly available at this spatial resolution, because neighbourhood-level case records carry a risk of individual re-identification; both may be requested directly from the Secretaria Municipal de Saúde de Santos. Climatic variables are openly available through the Mosqlimate platform API, Landsat Collection 2 Level-2 Science Products are openly available from the USGS, and socioeconomic and demographic indicators are openly available from the 2010 Brazilian census, with extraction sources listed in Supplementary Table S2. The pipeline used to derive the LST and NDVI covariates is available at https://github.com/G-Vian/landsat-ndvi-lst.

## Acknowledgments

We would like to thank the Multiuser Computational Center of the Federal University of ABC (UFABC) for providing the computational resources.

L.S. is recipient of a fellowship of the Fundacao Butantan (Grant# No.001/0708/000.141/2026).

G.V. acknowledges funding from CNPq Coordenação de Aperfeiçoamento de Pessoal de Nível Superior - Brasil (CAPES) grant number 88887.142306/2025-00.

D.C. acknowledges funding from CNPq (404084/2022-2).

R.A.K. acknowledges funding from FAPESP (2021/14335-0) and CNPq (315641/2021-5).

The funders of the study had no role in study design, data collection, data analysis, data interpretation, or writing of the report.

## Declaration of generative AI use

Used Gemini version 3.1 to correct grammar, clarify writting, standarization of english, correction and organization of of latex equations and tables, organization of repositoru, code refining and debugging.

---

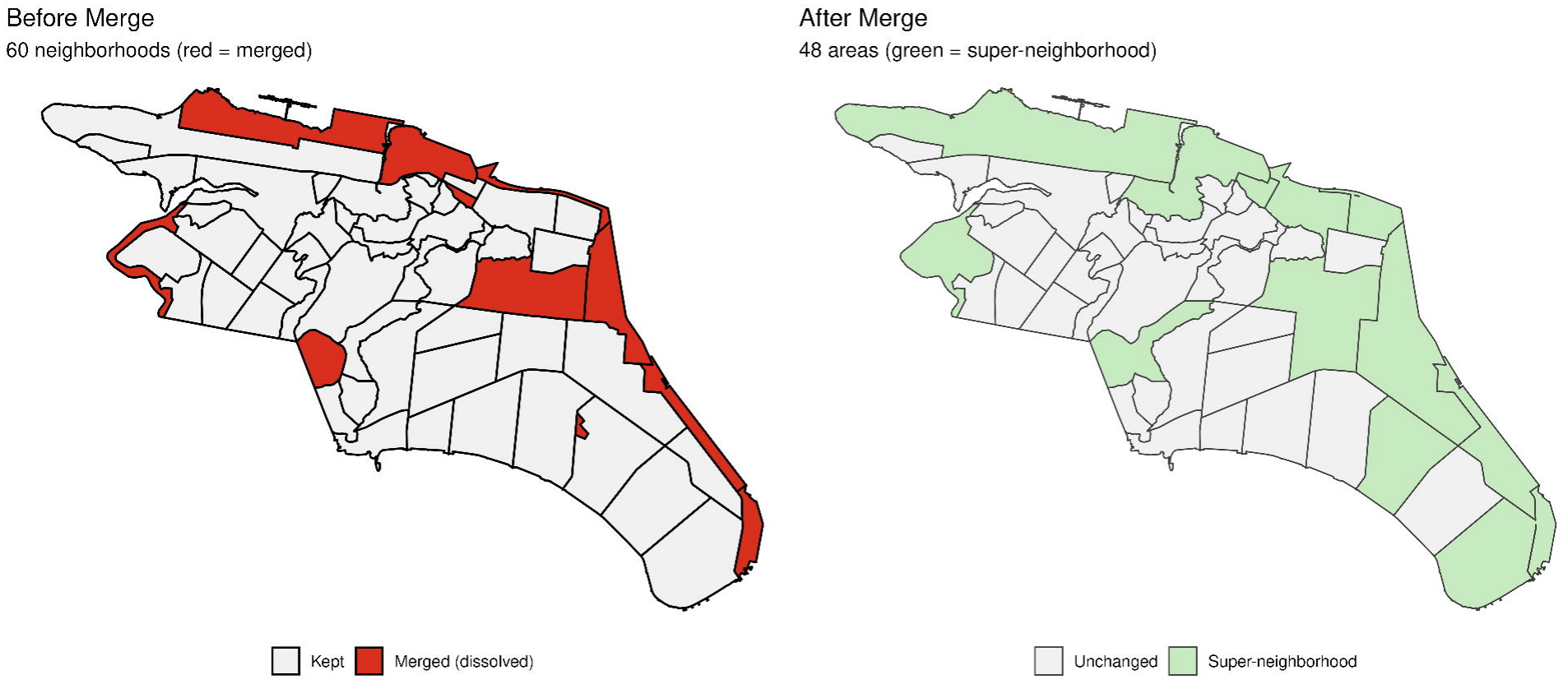

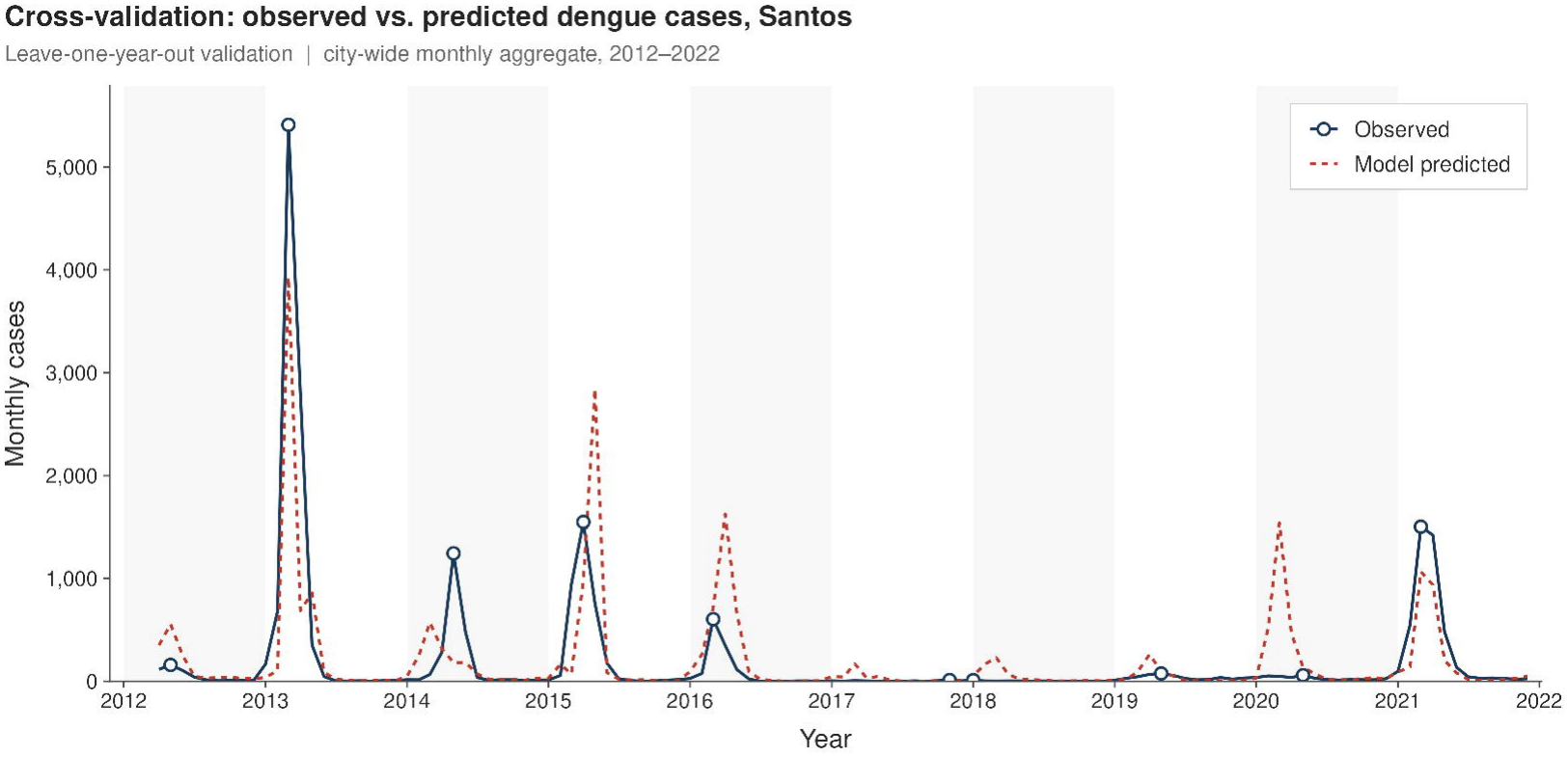

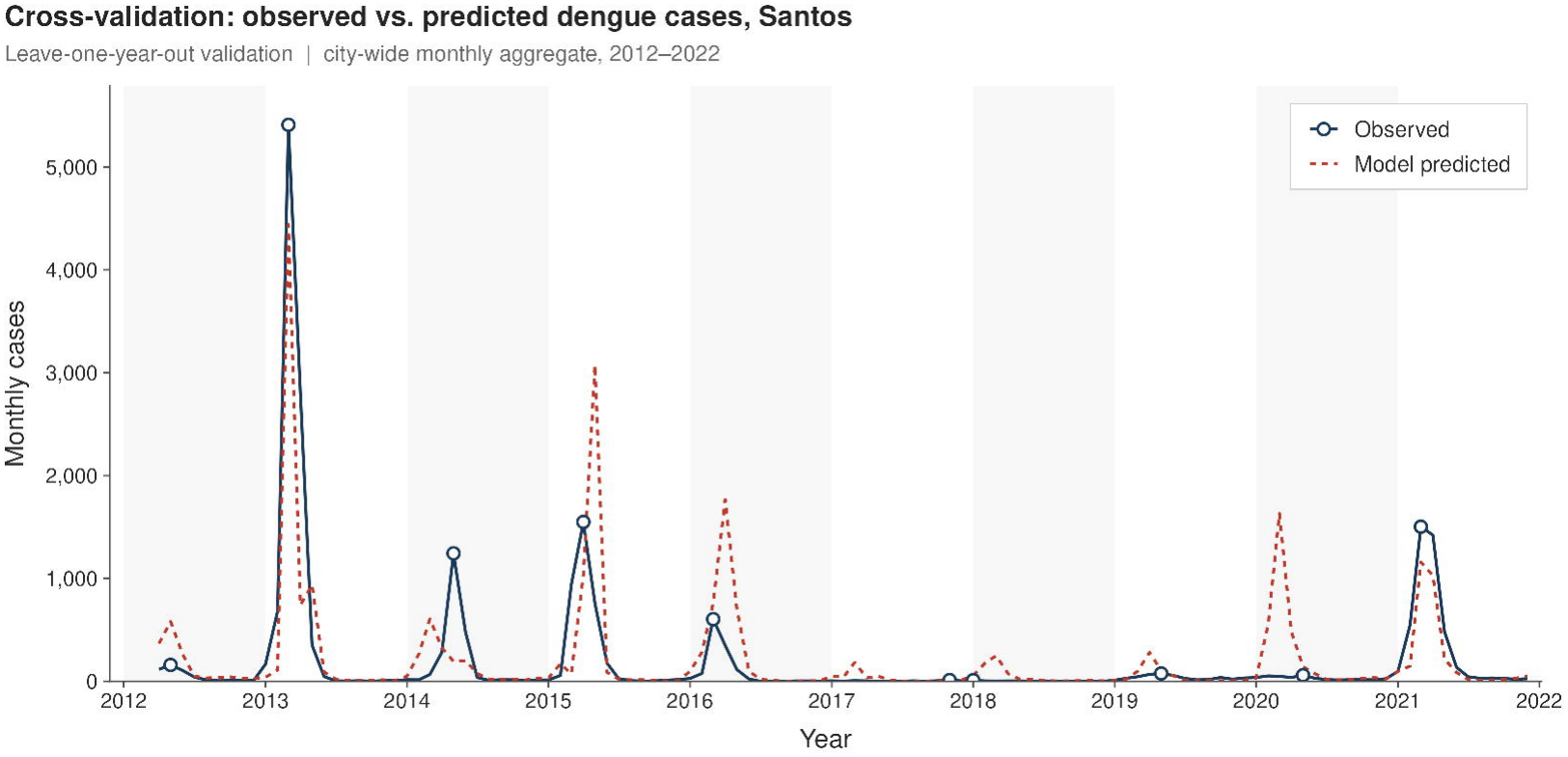

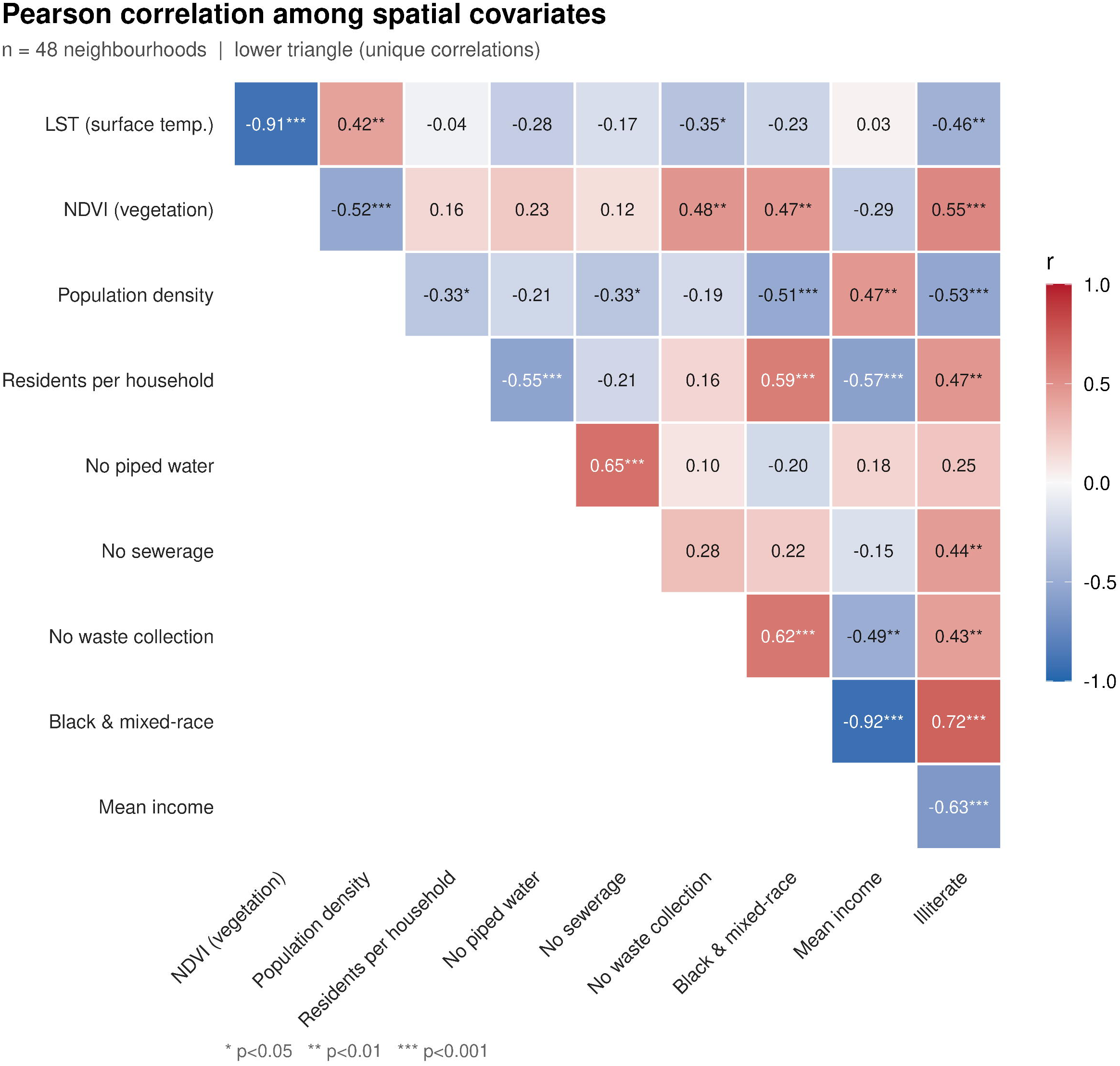

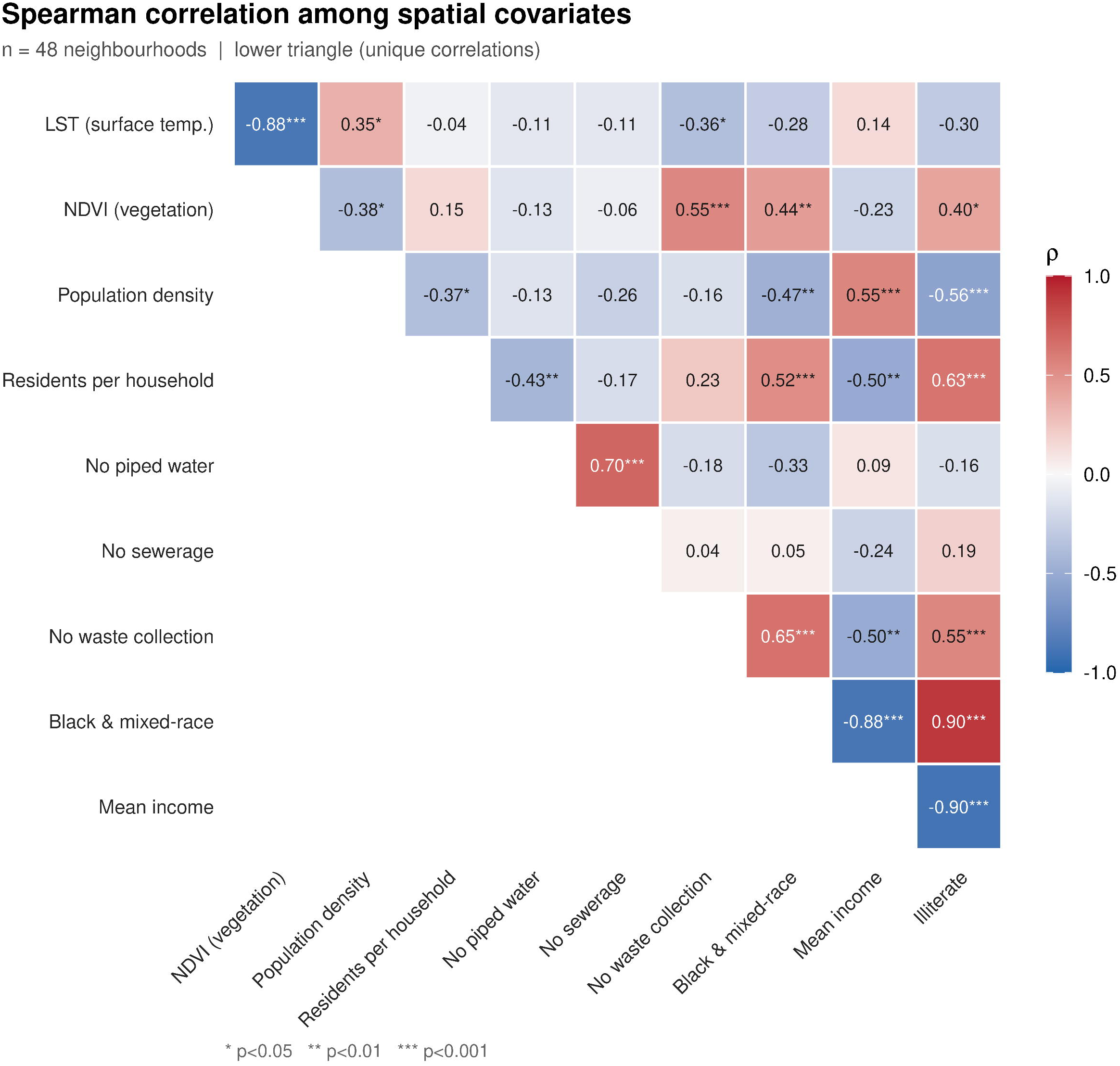

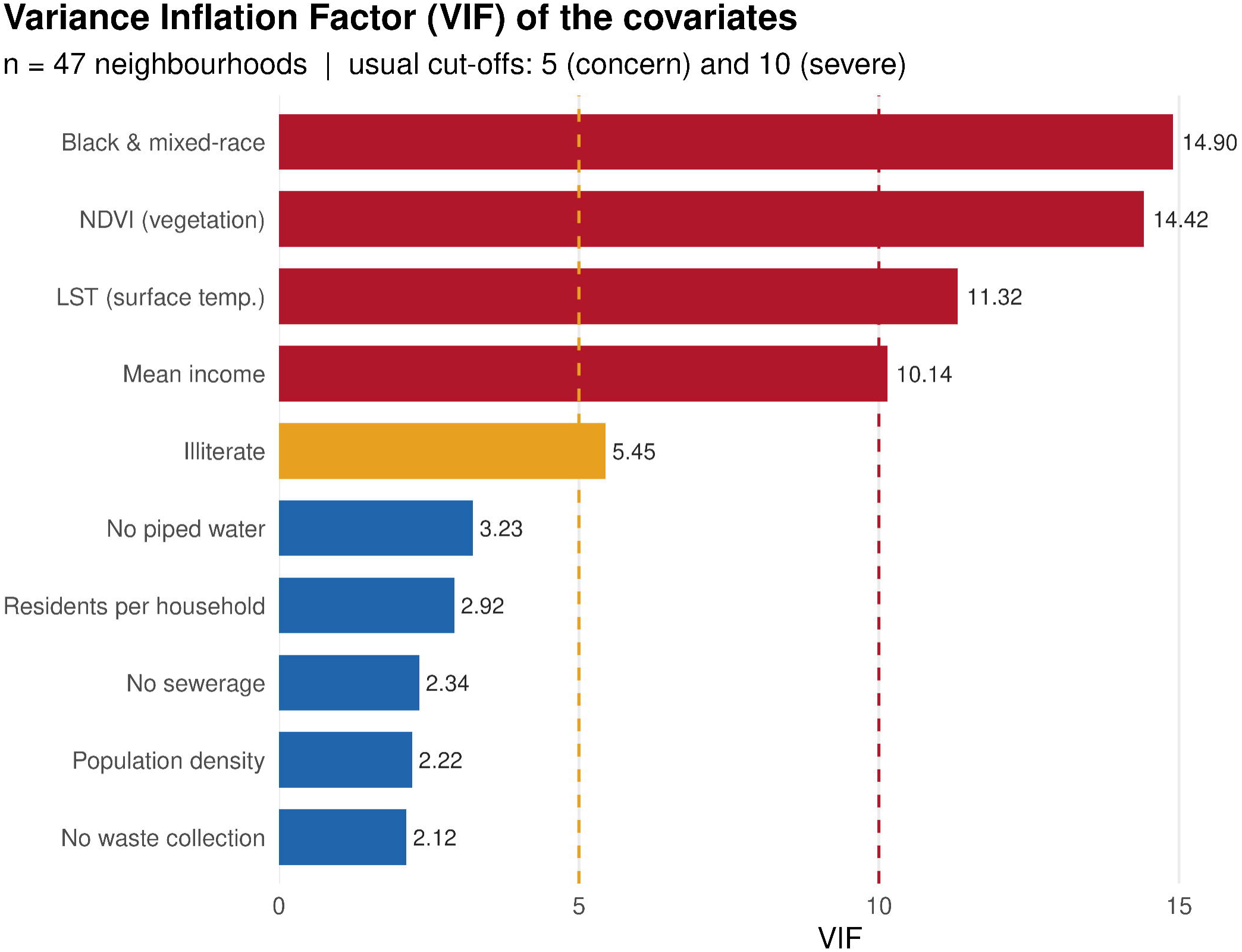

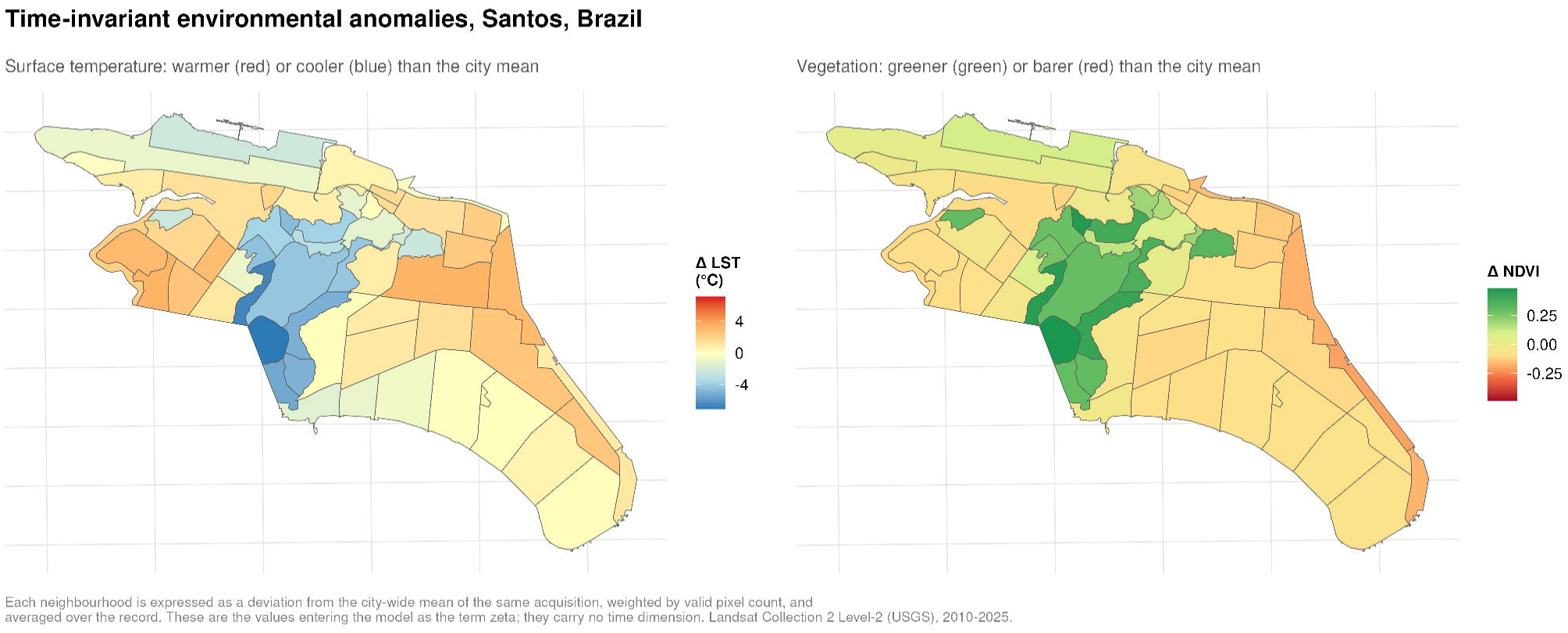

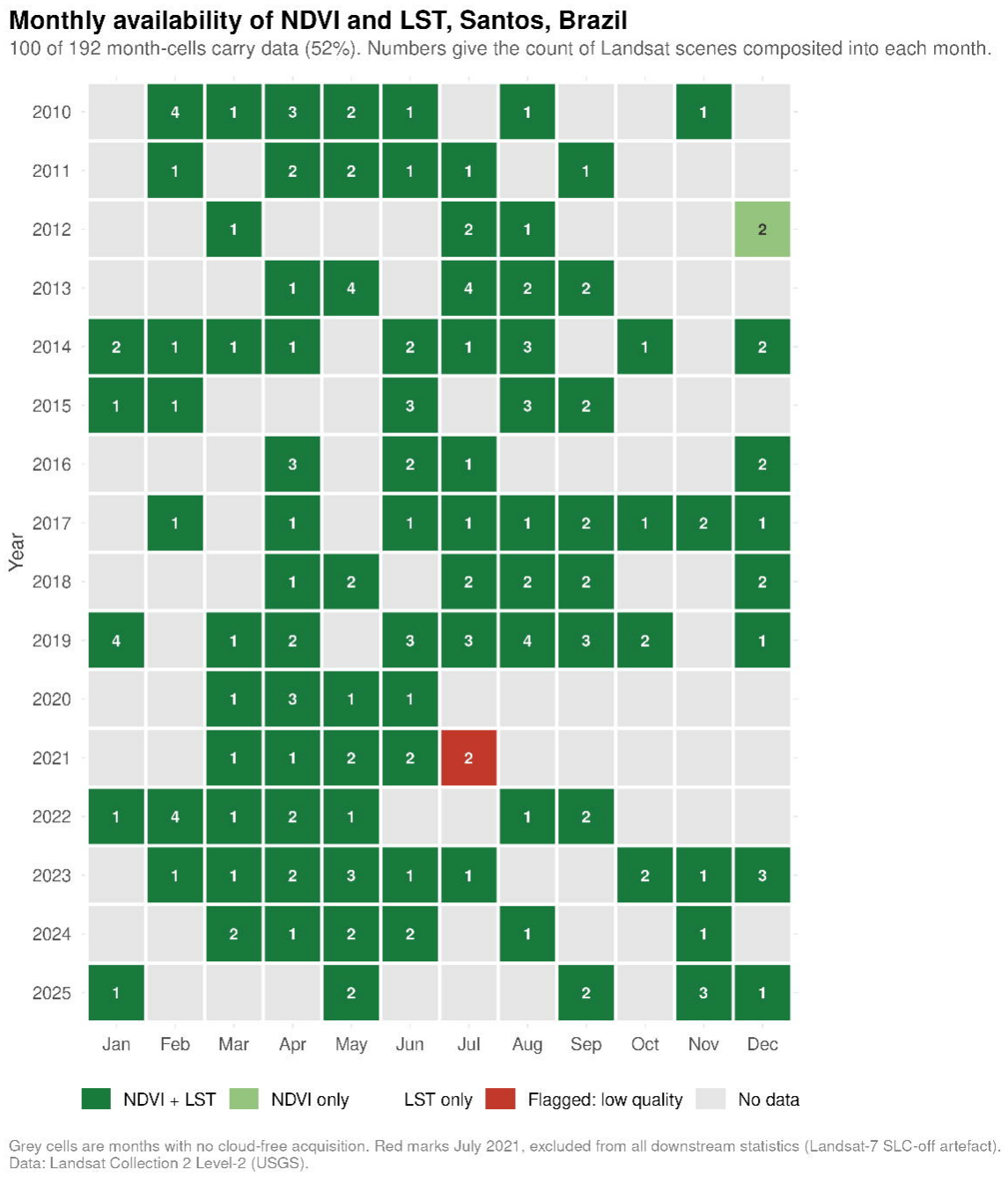

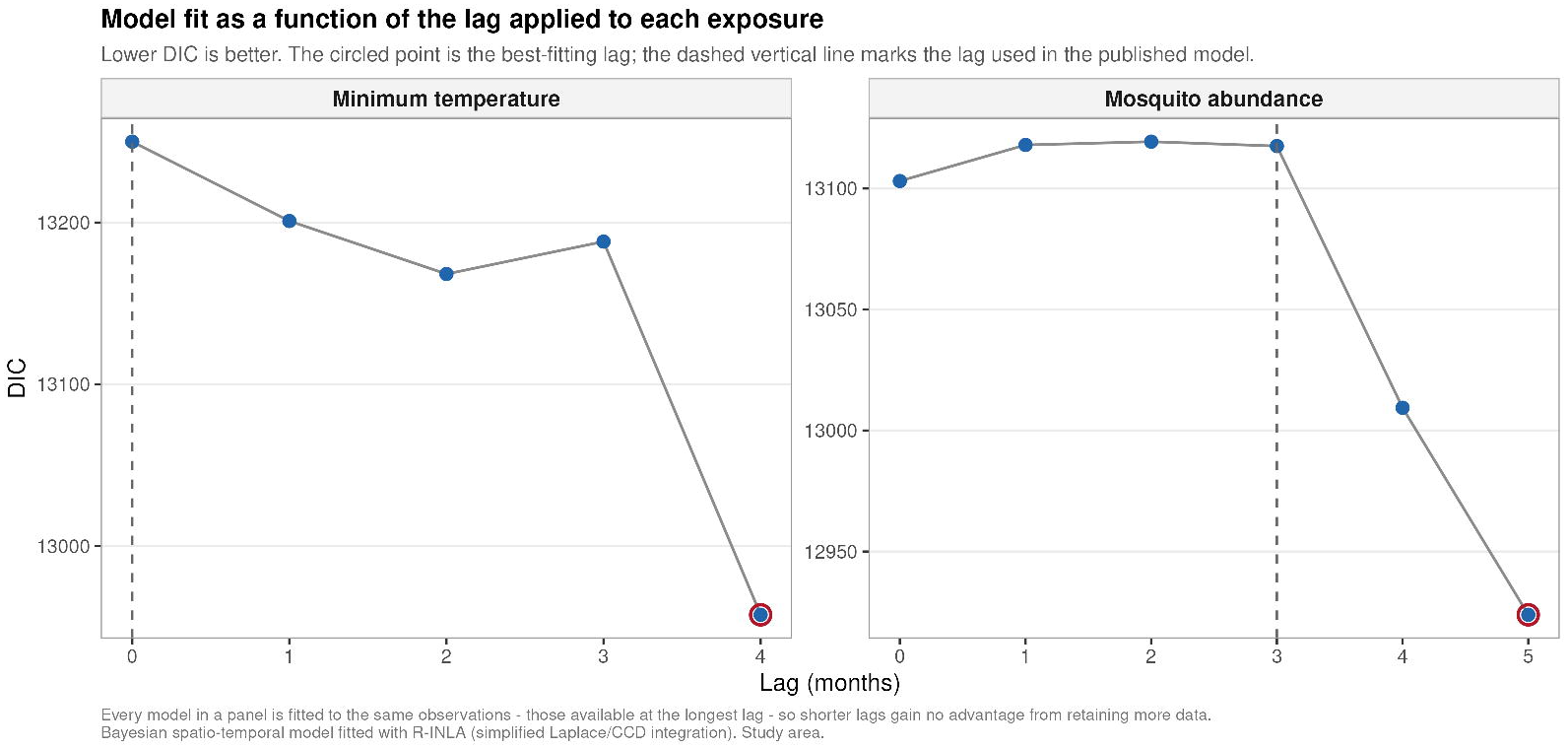

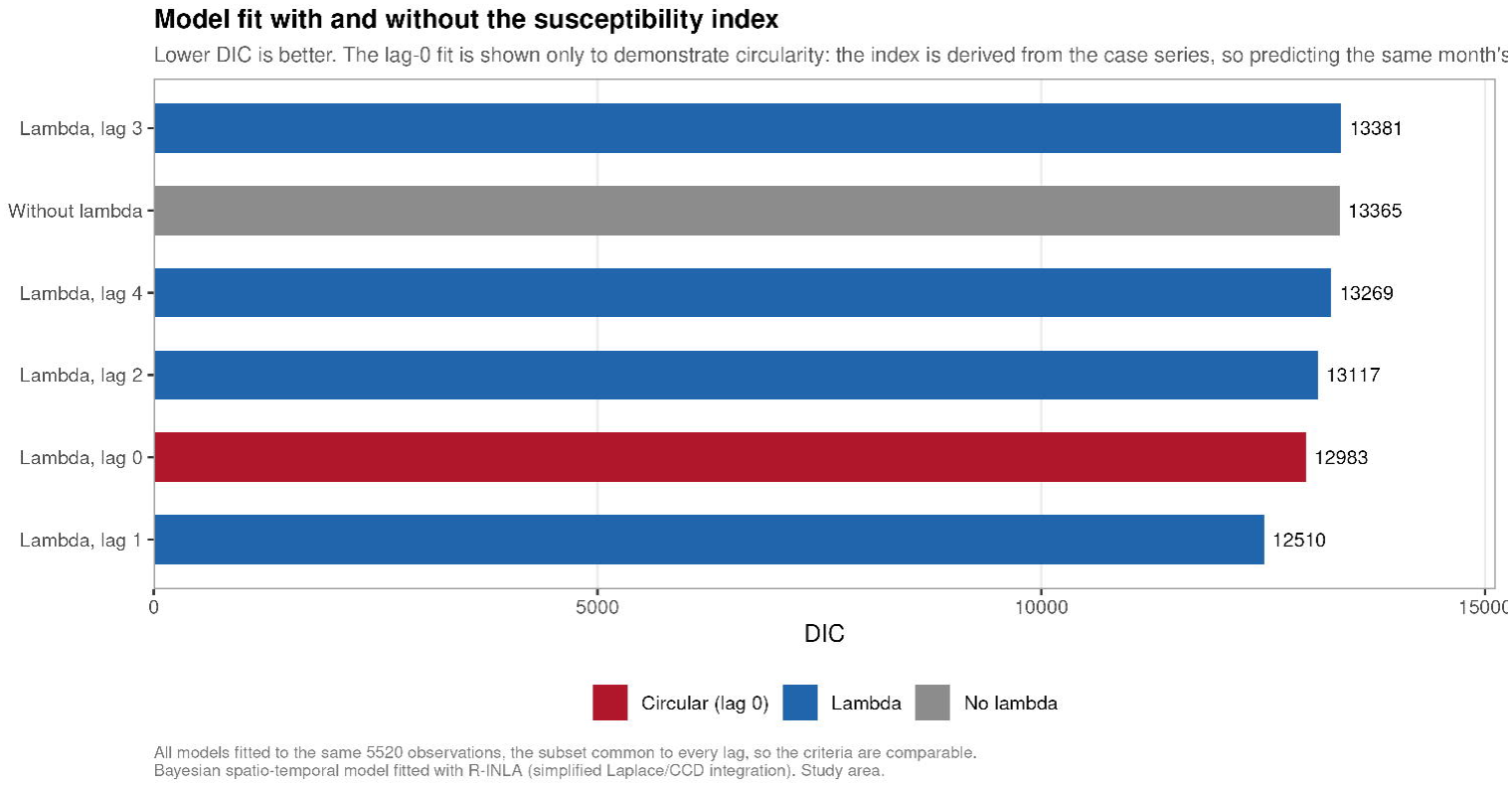

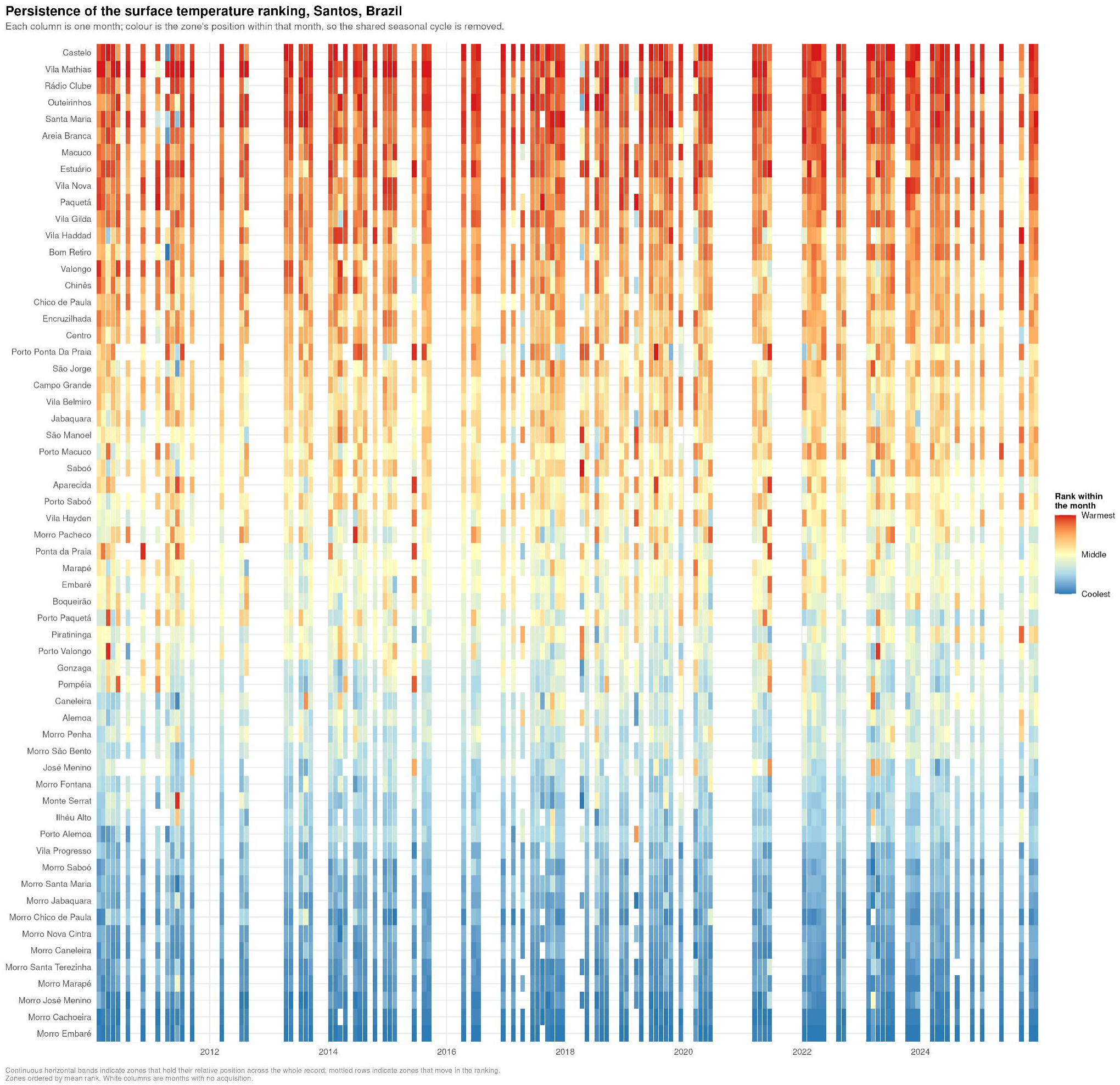

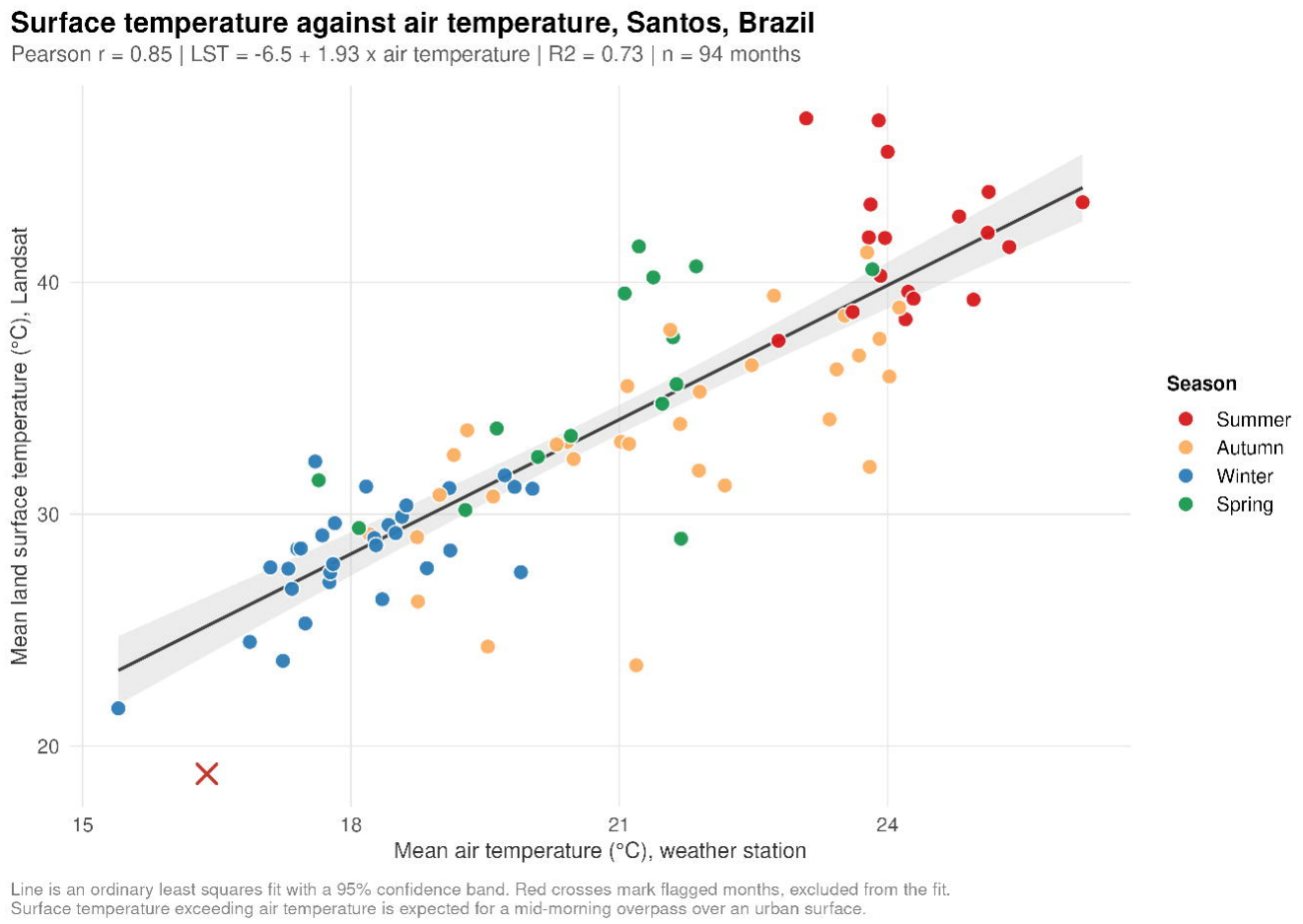

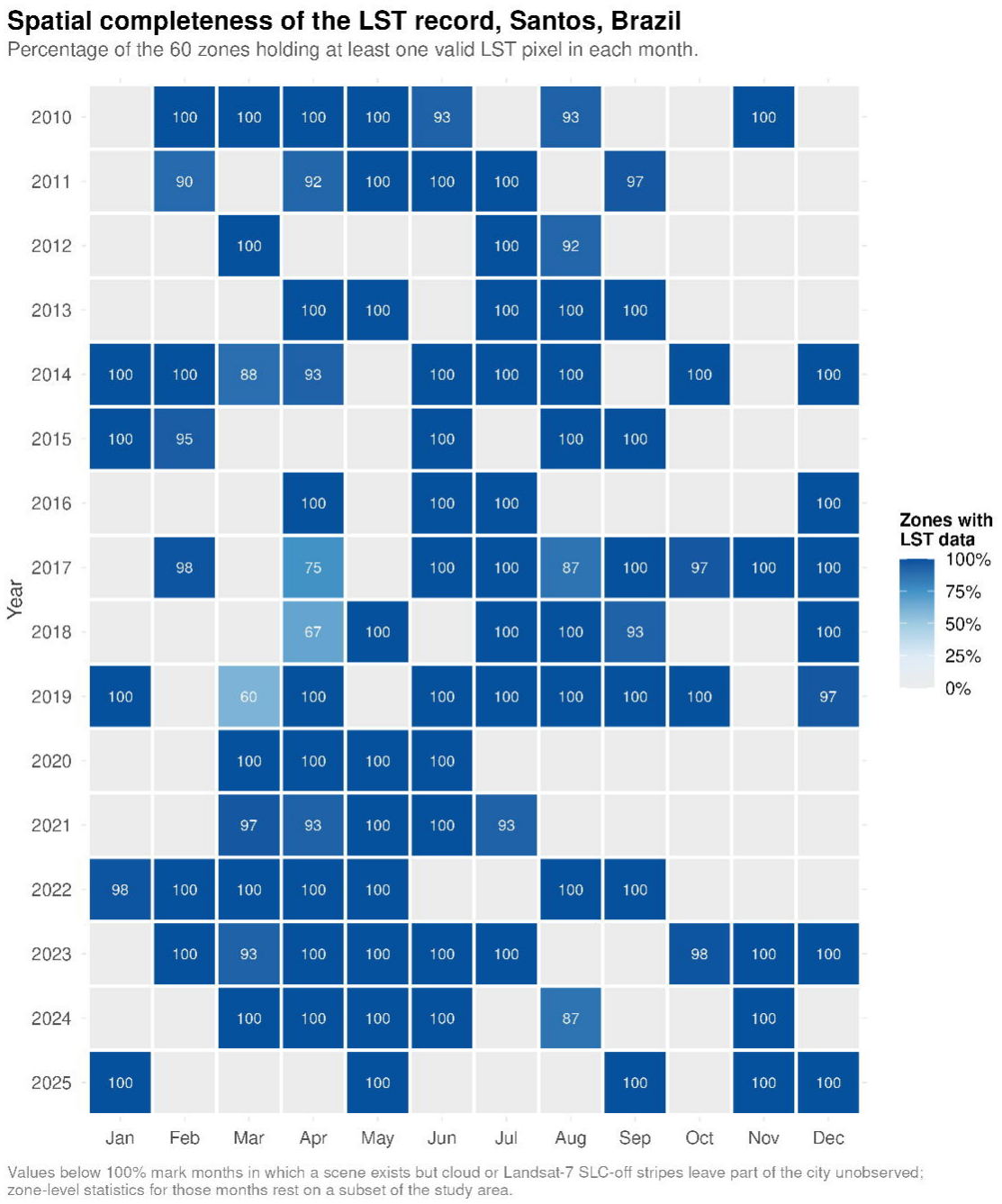

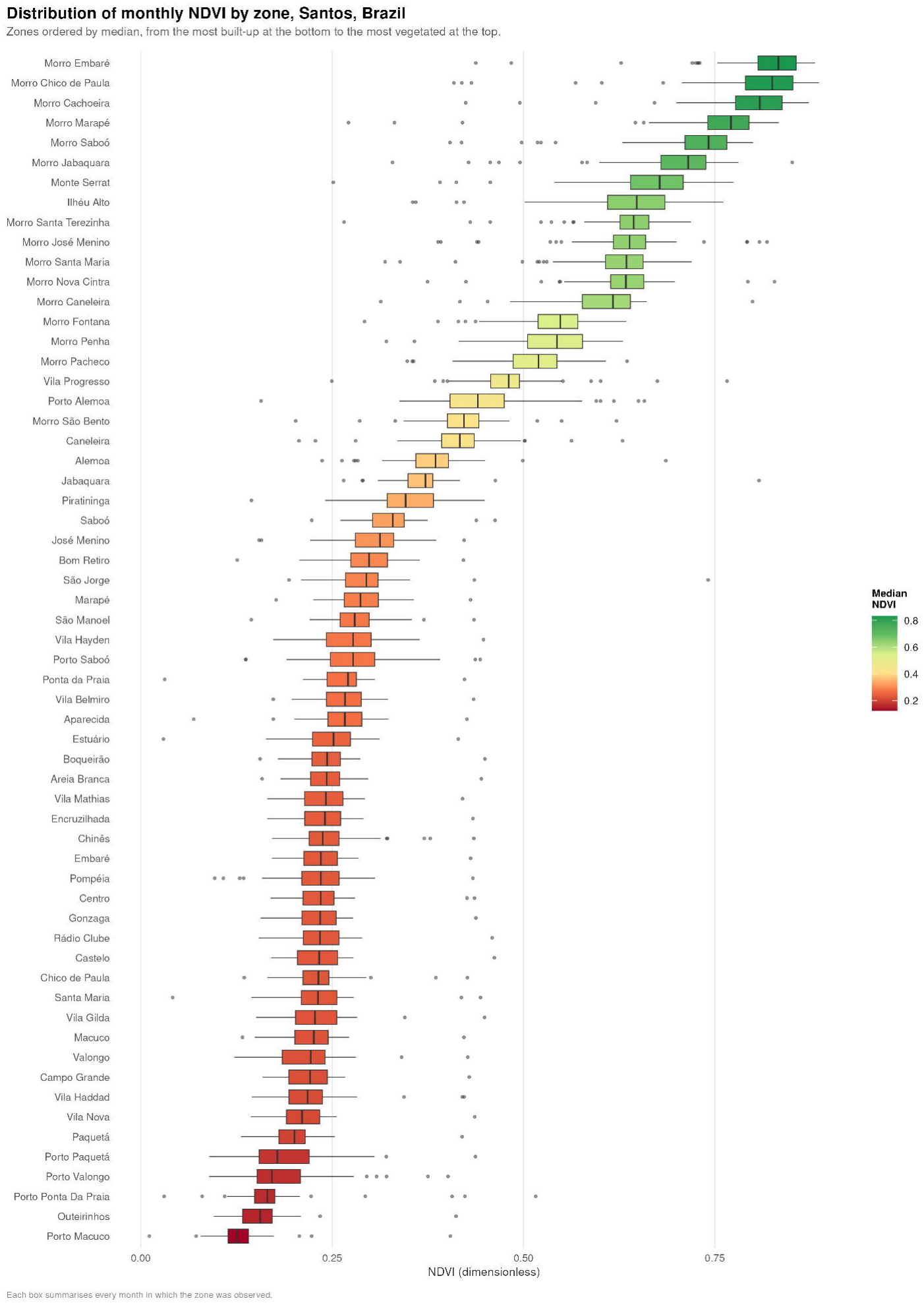

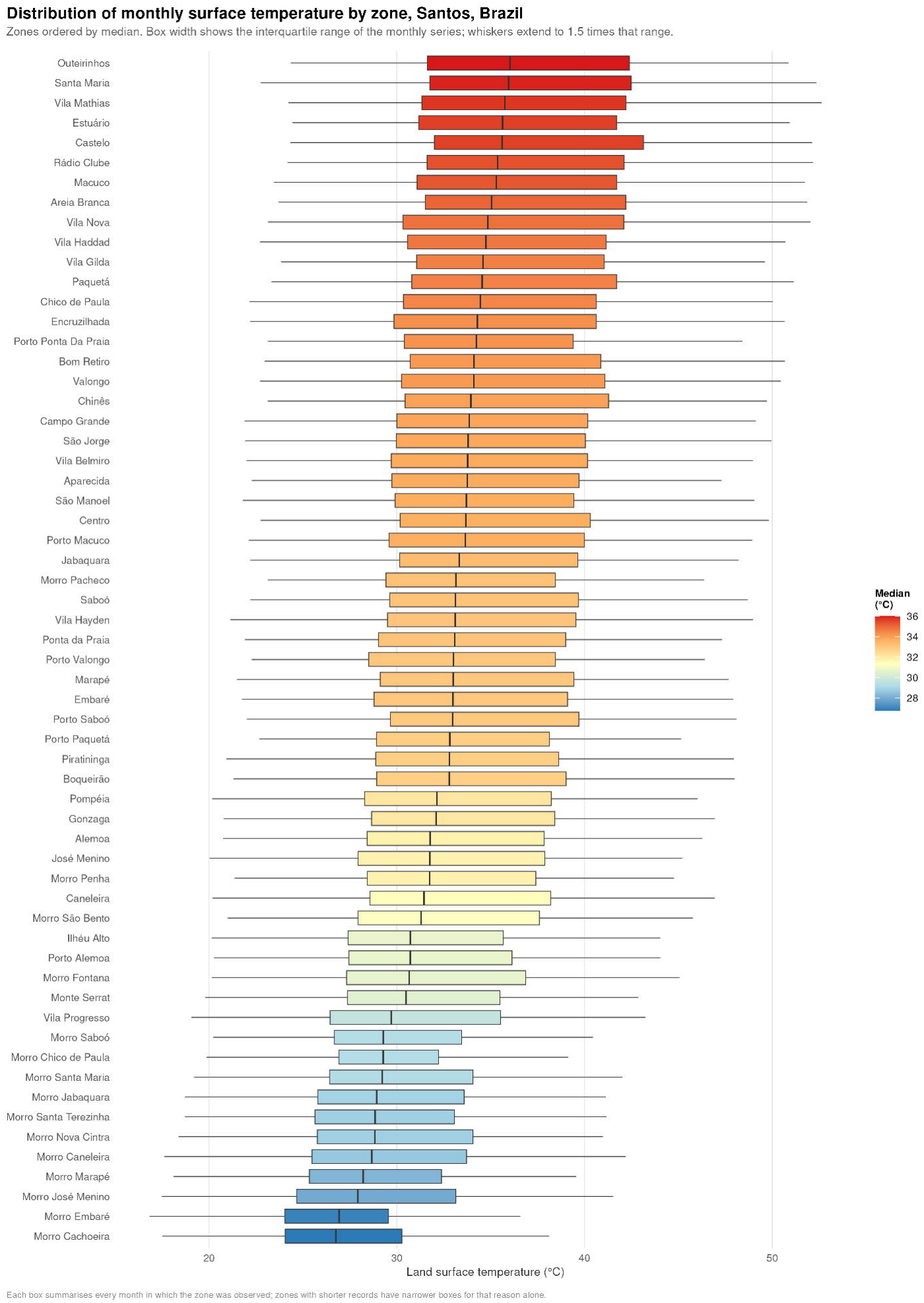

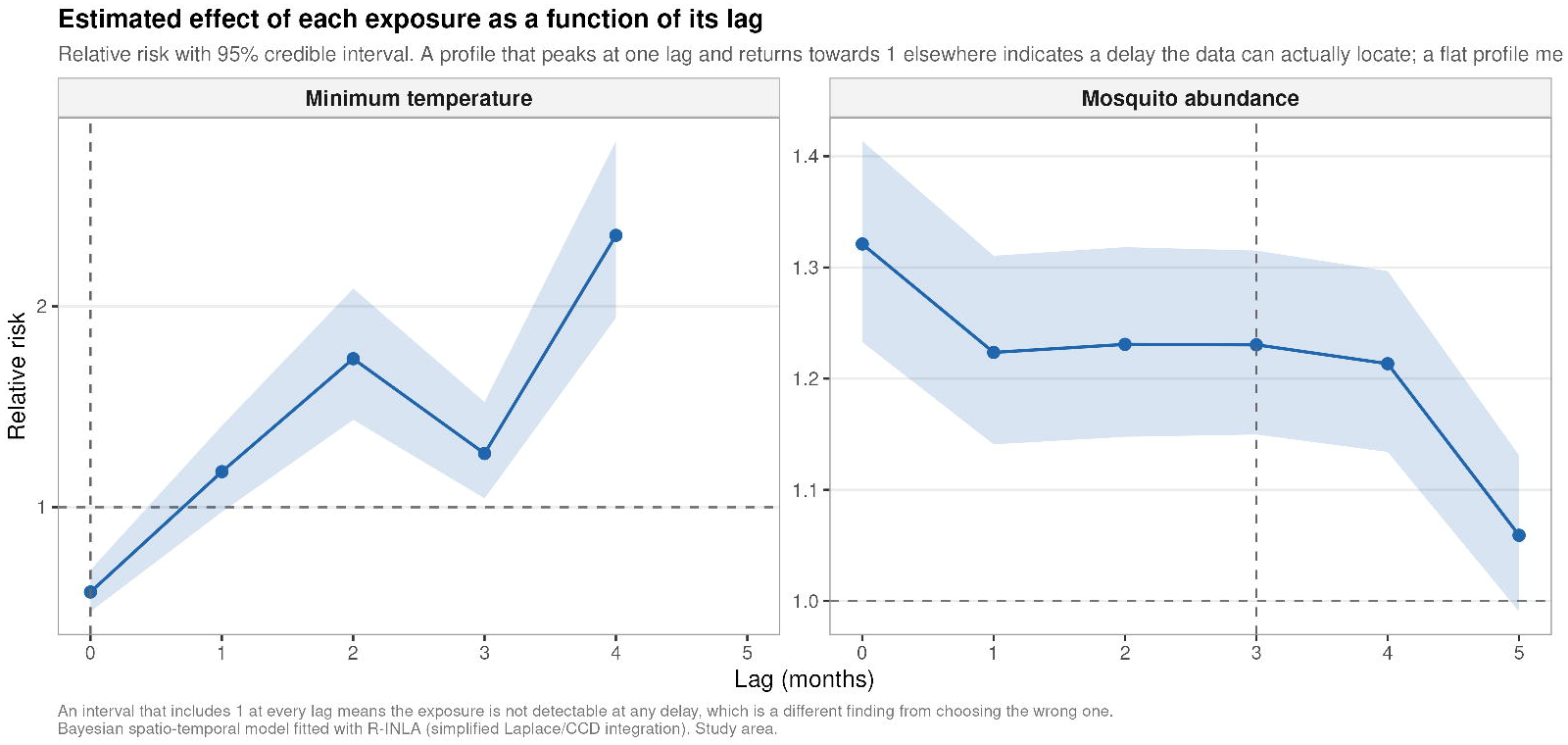

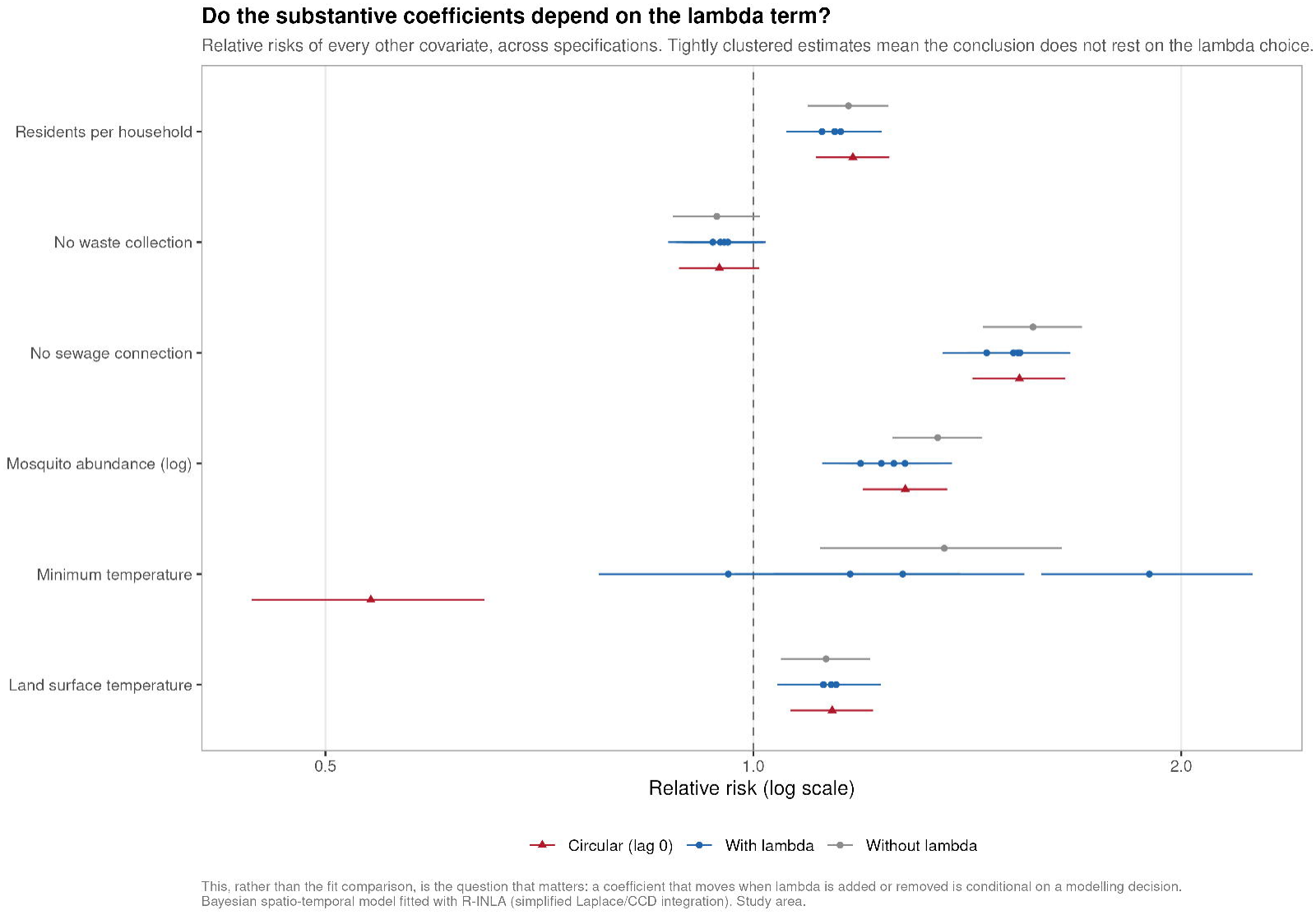

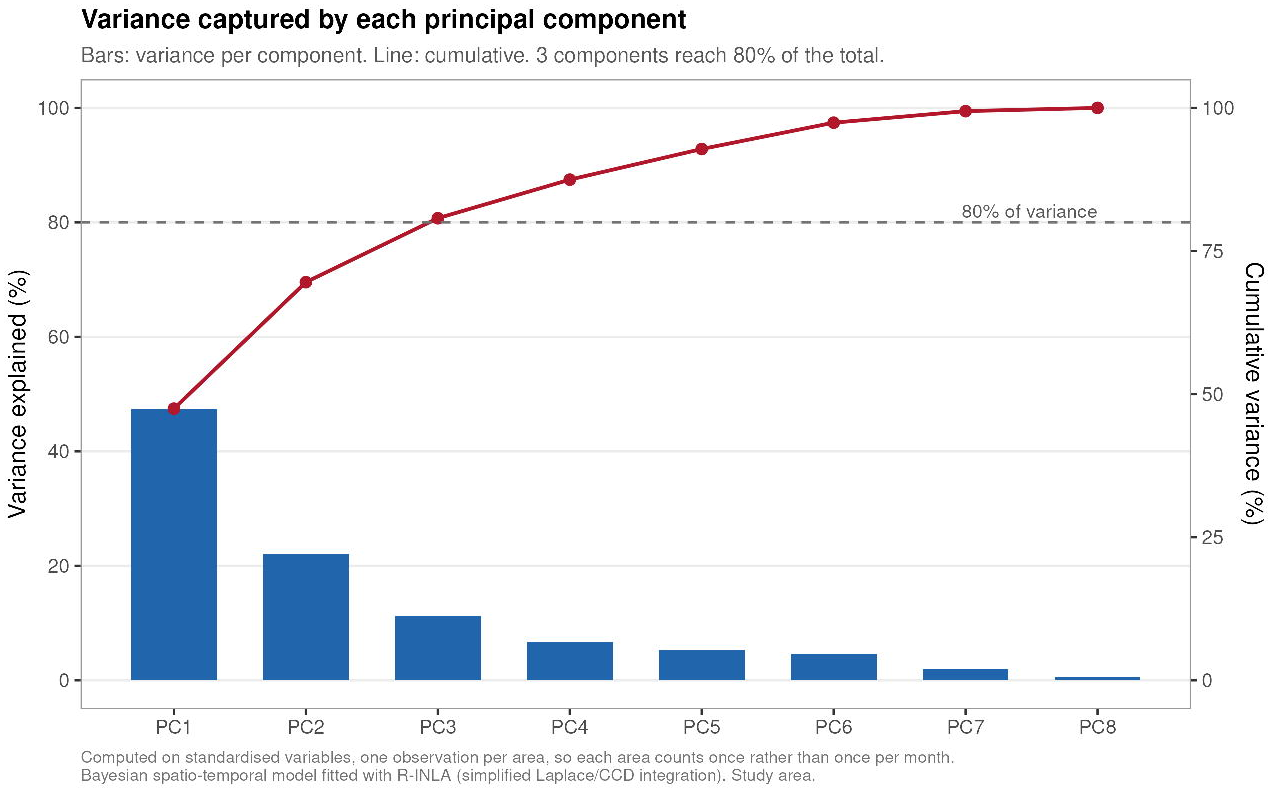

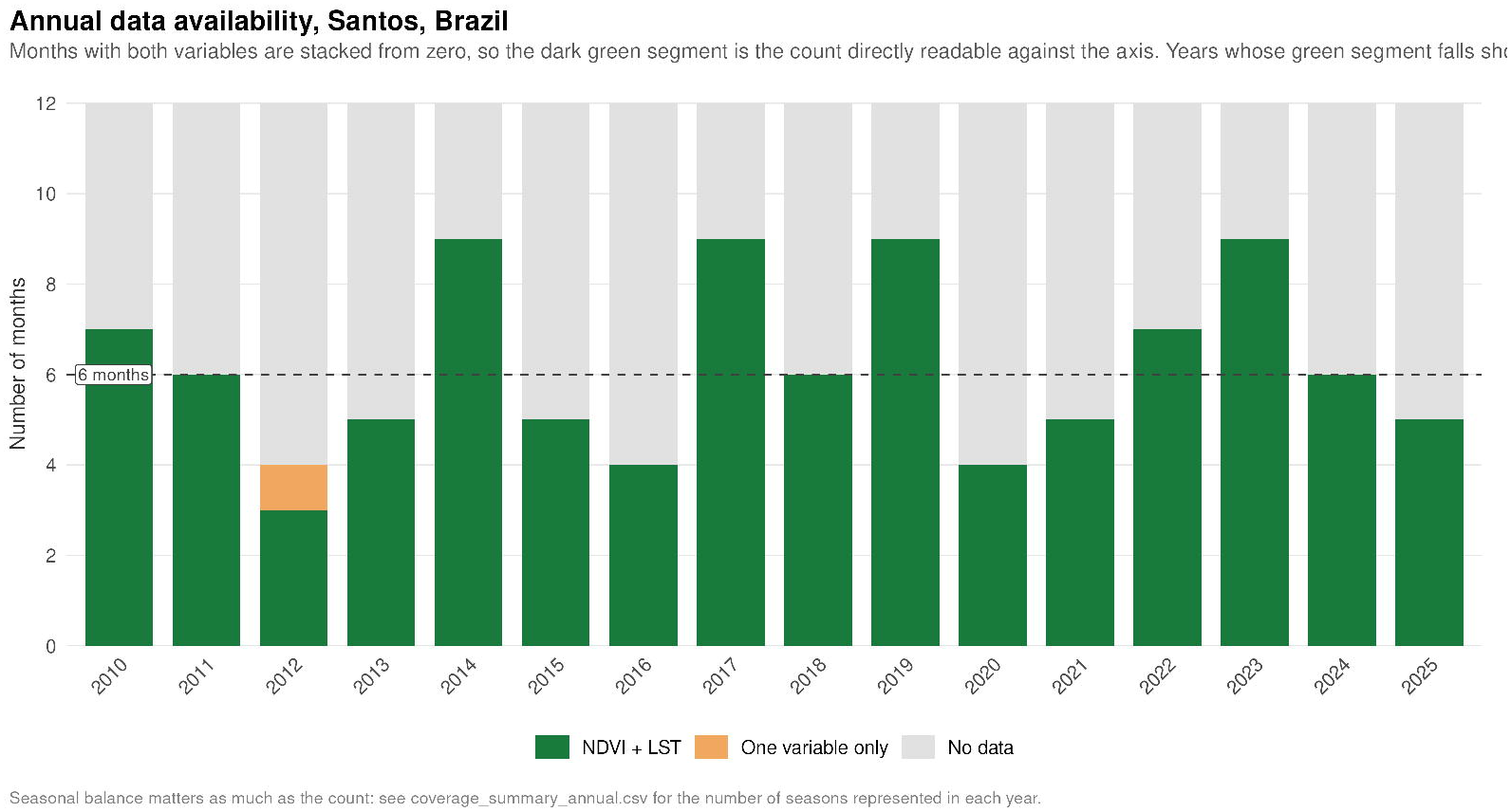

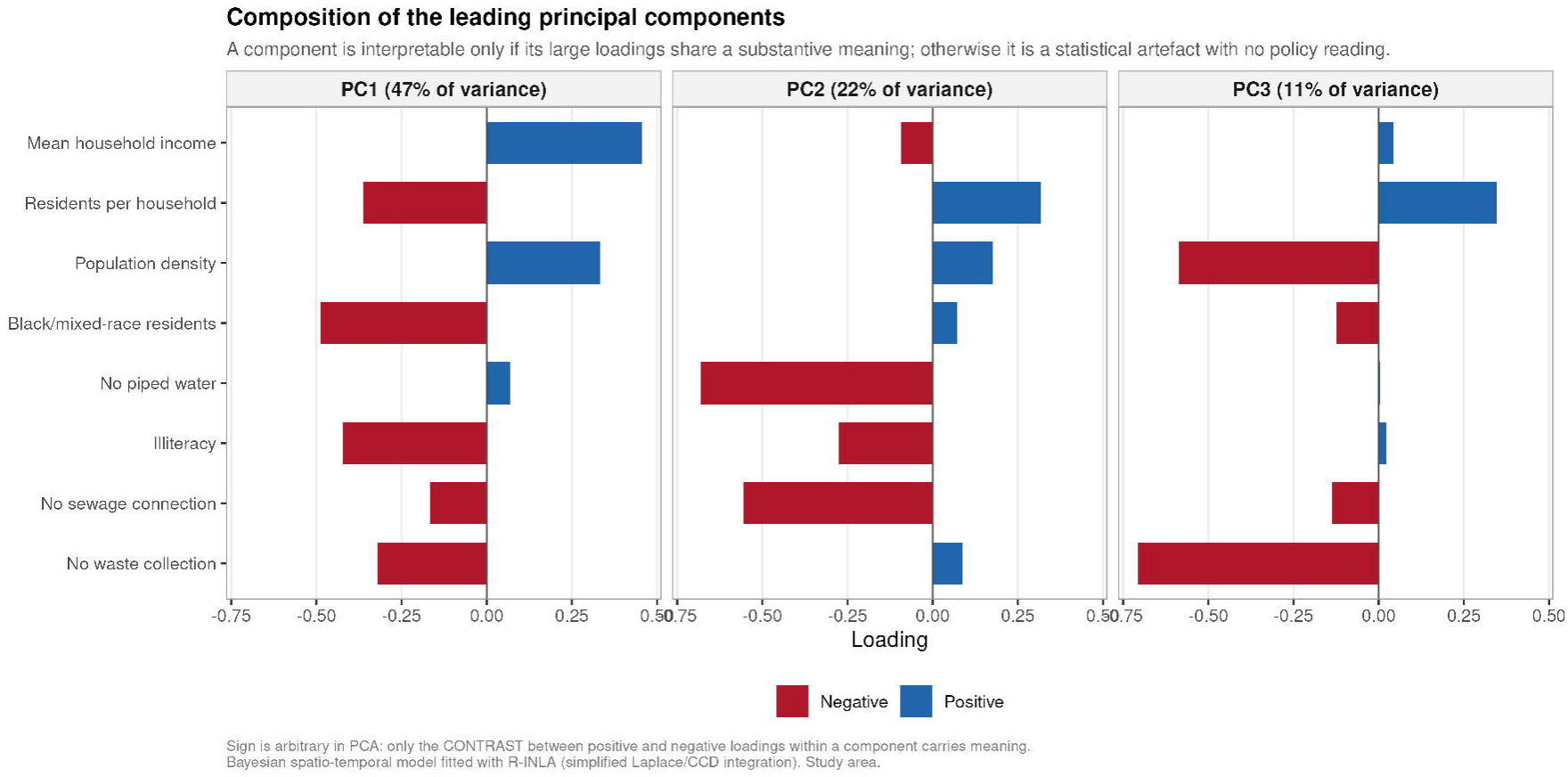

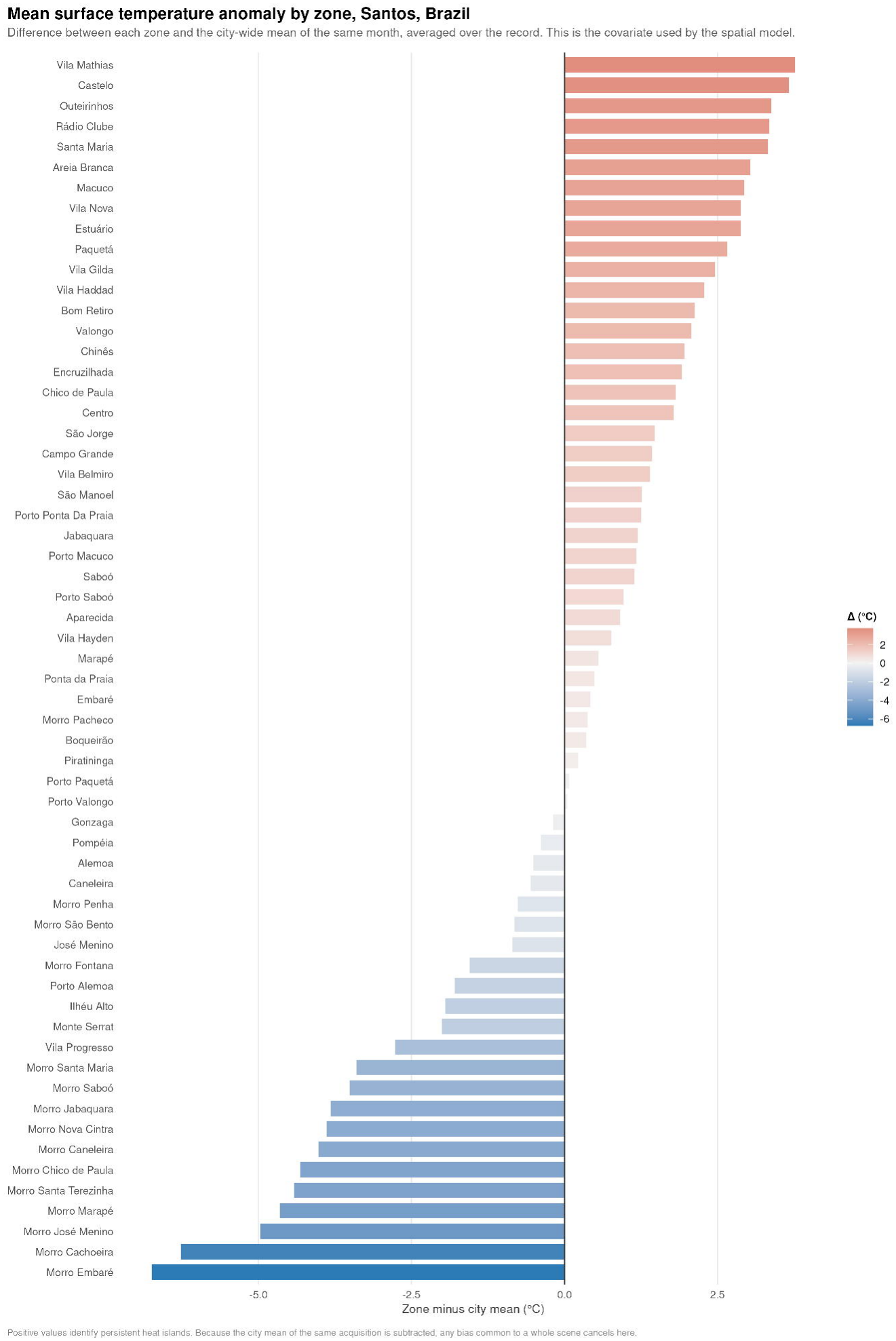

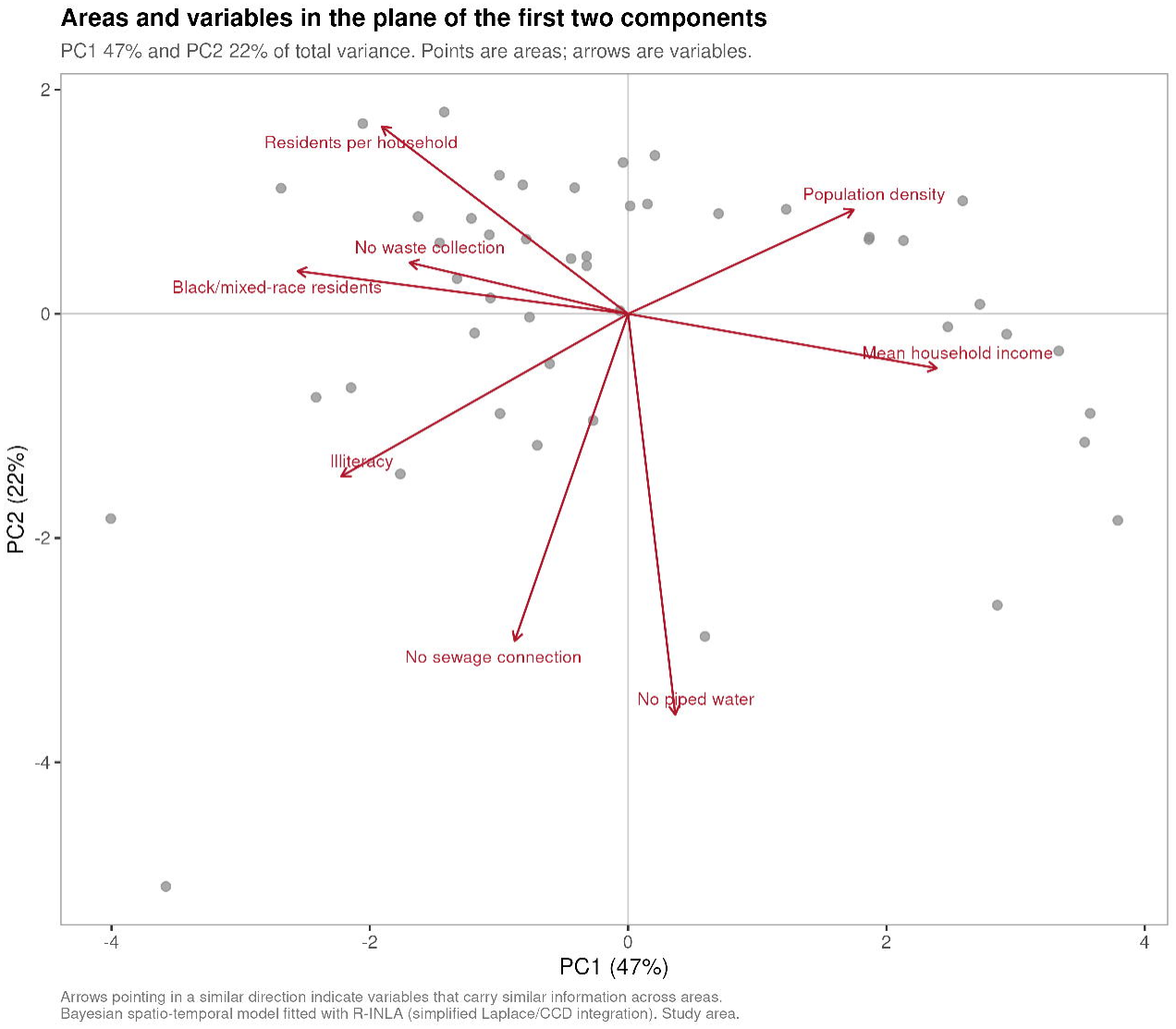

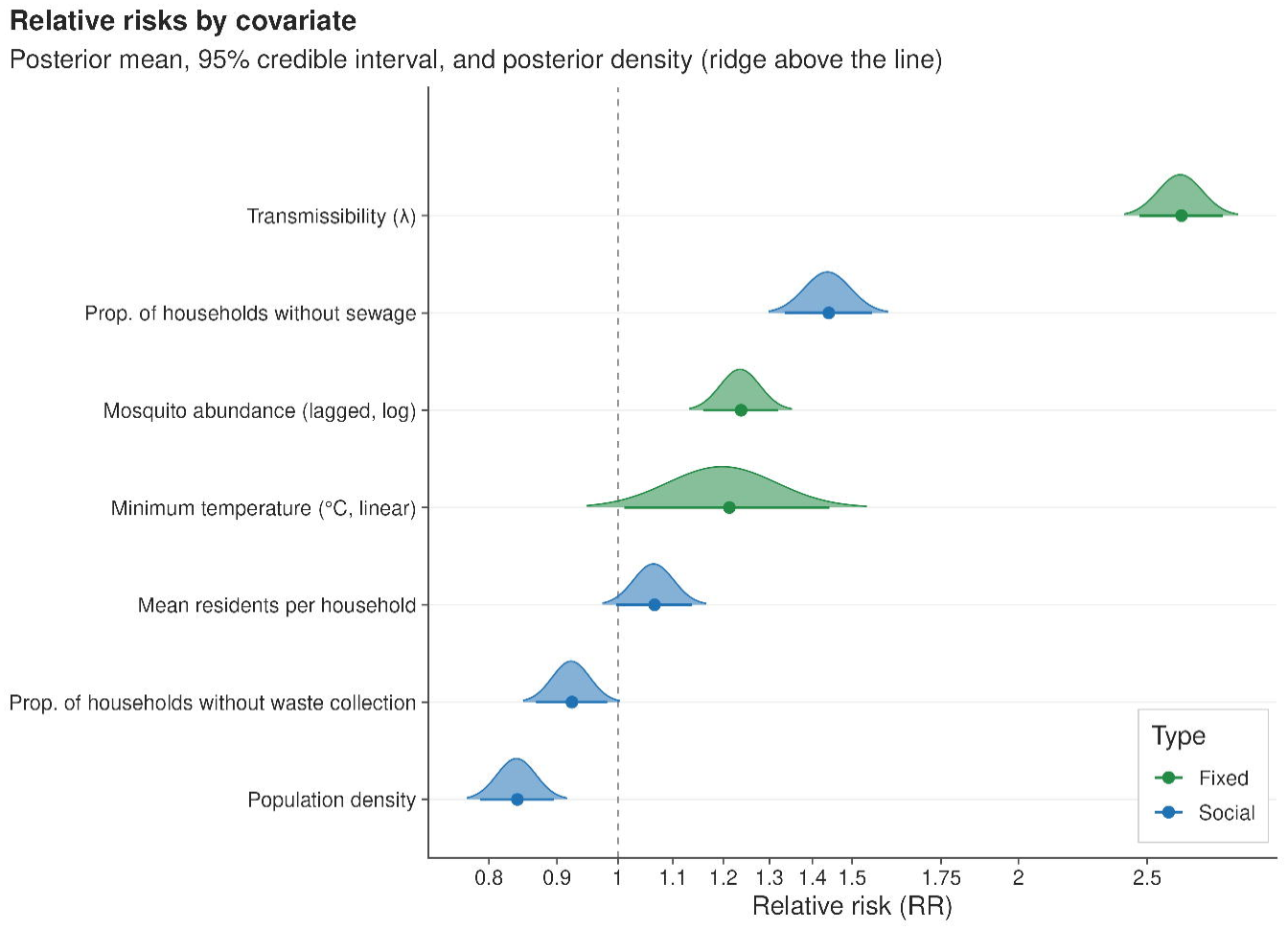

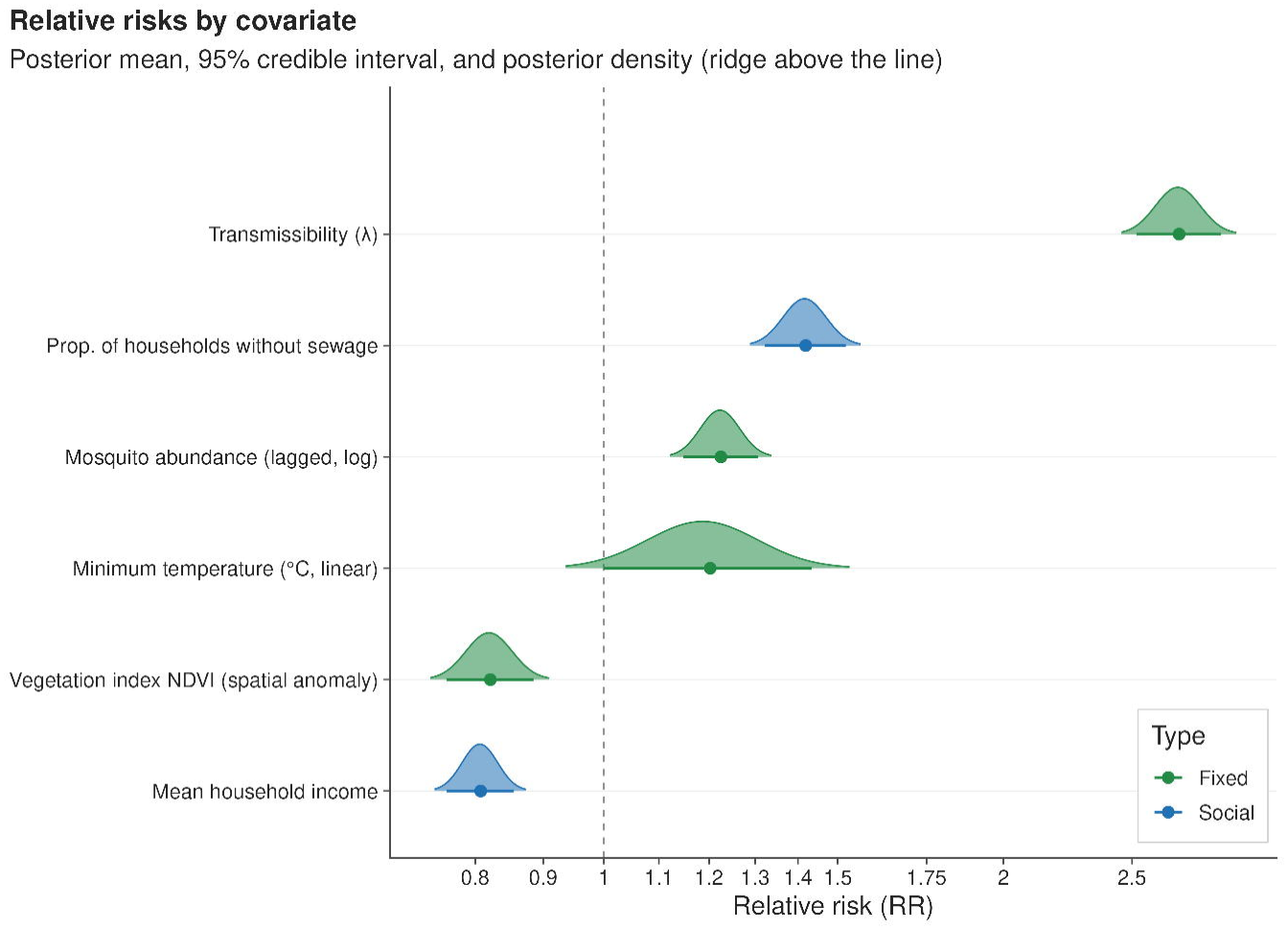

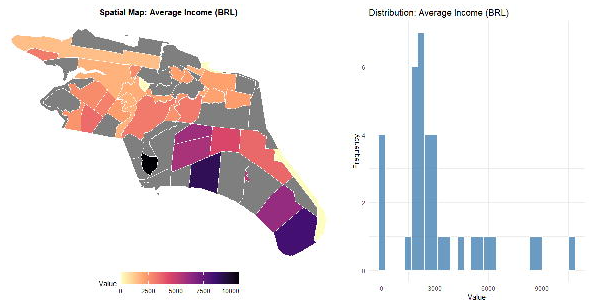

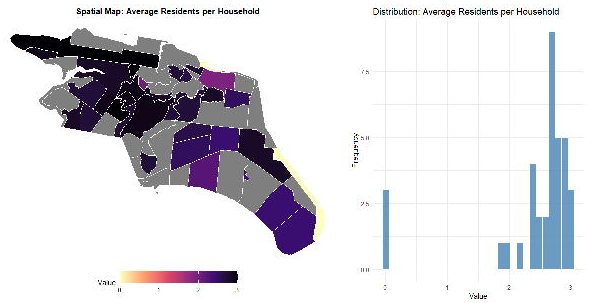

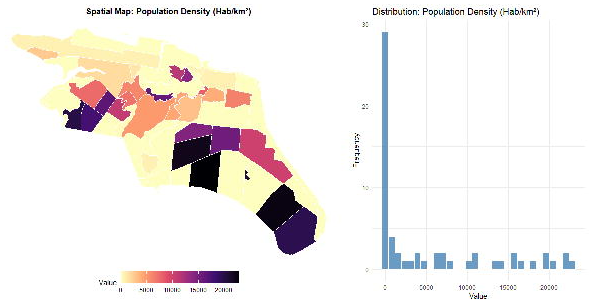

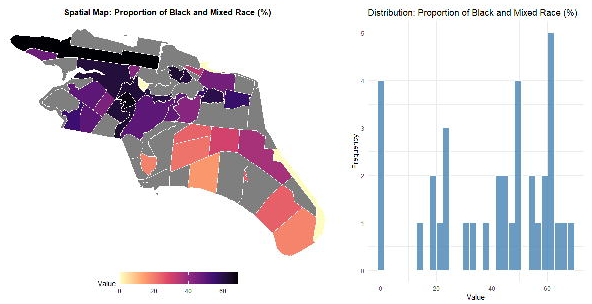

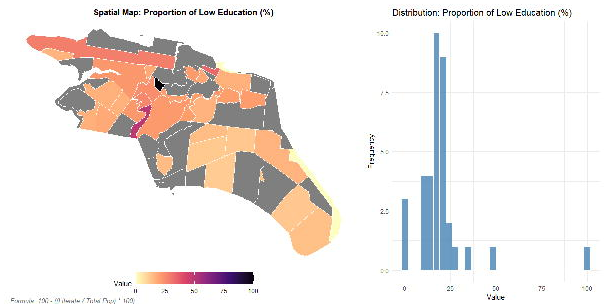

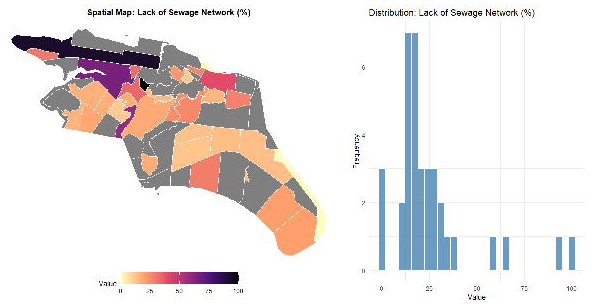

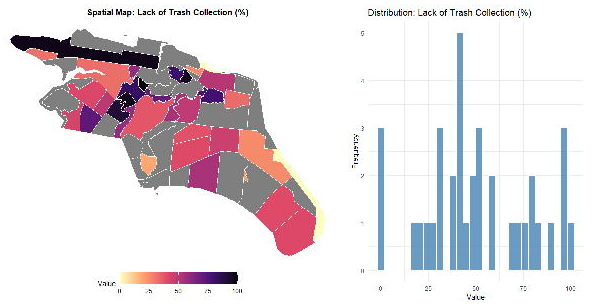

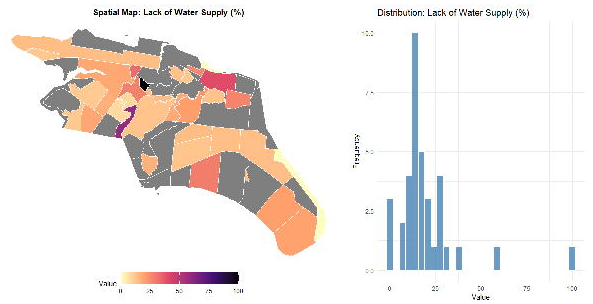

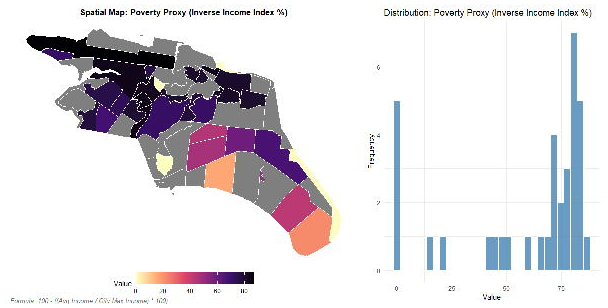

## References

1 GBD 2023 Dengue Collaborators. Global, regional, and national dengue burden, 1990–2023: a systematic analysis from the Global Burden of Disease Study 2023. Lancet Infect Dis 2026. published online Dec 1. doi: 10.1016/S1473-3099(26)00528-1.

2 World Health Organization. Dengue: global situation, surveillance and progress – 2024 update. Wkly Epidemiol Rec 2025; 100: 665–678.

3 Vanlerberghe V, Gómez-Dantés H, Vazquez-Prokopec G, et al. Changing paradigms in Aedes control: considering the spatial heterogeneity of dengue transmission. Rev Panam Salud Publica 2017; 41: e16.

4 Brasil. Ministério da Saúde. Diretrizes nacionais para prevenção e controle das arboviroses urbanas: vigilância entomológica e controle vetorial. Brasília: Ministério da Saúde, 2025. ISBN 978-65-5993-769-1.

5 Mordecai EA, Cohen JM, Evans MV, et al. Detecting the impact of temperature on transmission of zika, dengue, and chikungunya using mechanistic models. PLoS neglected tropical diseases 2017; 11: e0005568.

6 Morin CW, Comrie AC, Ernst K. Climate and dengue transmission: evidence and implications. Environmental health perspectives 2013; 121: 1264.

7 Nova N, Deyle ER, Shocket MS, et al. Susceptible host availability modulates climate effects on dengue dynamics. Ecology letters 2021; 24: 415–425.

8 Araújo RV, Albertini MR, Costa-da Silva AL, et al. São paulo urban heat islands have a higher incidence of dengue than other urban areas. The Brazilian Journal of Infectious Diseases 2015; 19: 146–155.

9 Santos JPC, Honório NA, Barcellos C, Nobre AA. A perspective on inhabited urban space: land use and occupation, heat islands, and precarious urbanization as determinants of territorial receptivity to dengue in the city of rio de janeiro. International Journal of Environmental Research and Public Health 2020; 17: 6537.

10 Delmelle E, Hagenlocher M, Kienberger S, Casas I. A spatial model of socioeconomic and environmental determinants of dengue fever in cali, colombia. Acta Tropica 2016; 164: 169–176.

11 Zellweger RM, Cano J, Mangeas M, et al. Socioeconomic and environmental determinants of dengue transmission in an urban setting: An ecological study in nouméa, new caledonia. PLoS Neglected Tropical Diseases 2017; 11: e0005471.

12 Kikuti M, Cunha GM, Paploski IA, et al. Spatial distribution of dengue in a brazilian urban slum setting: role of socioeconomic gradient in disease risk. PLoS neglected tropical diseases 2015; 9: e0003937.

13 Lindsay SW, Wilson A, Golding N, Scott TW, Takken W. Improving the built environment in urban areas to control Aedes aegypti-borne diseases. Bull World Health Organ 2017; 95: 607–608.

14 Cunha MdCM, Ju Y, Morais MHF, et al. Disentangling associations between vegetation greenness and dengue in a Latin American city: findings and challenges. Landsc Urban Plan 2021; 216: 104255.

15 Barbosa GL, Pirani M, Bermuni PMM, Palasio RGS, Blangiardo M, Chiaravalloti-Neto F. Understanding dengue dynamics: spatiotemporal evidence of control failure, inequalities, and the role of climate factors, 2026. Research Square, published online Aug 15 (preprint). doi: 10.21203/rs.3.rs-10270782/v1.

16 Saldanha RdF. Sistemas de informação em saúde no brasil. Rio de Janeiro: Edição do autor, 2026. https://rfsaldanha.github.io/sis/ (accessed 2026-08-05).

17 Paduan KdS, Ribolla PEM. Mitochondrial DNA polymorphism and heteroplasmy in populations of Aedes aegypti in Brazil. J Med Entomol 2008; 45: 59–67.

18 Bracco JE, Capurro ML, Lourenço-de Oliveira R, Sallum MAM. Genetic variability of Aedes aegypti in the Americas using a mitochondrial gene: evidence of multiple introductions. Mem Inst Oswaldo Cruz 2007; 102: 573–580.

19 Campos TdL, Durães-Carvalho R, Rezende AM, et al. Revisiting key entry routes of human epidemic arboviruses into the mainland Americas through large-scale phylogenomics. Int J Genomics 2018; 2018: 6941735.

20 Cammarota D, Coutinho RM, Santos K, Kraenkel RA, Suesdek L. Untangling causal effects of climate and vector abundance on dengue. Manuscript under review on Nature Communications, 2026.

21 Instituto Brasileiro de Geografia e Estatística. Cidades e estados: Santos, 2026. Accessed: 2026-02-02. https://www.ibge.gov.br/cidades-e-estados/sp/santos.html.

22 Prefeitura Municipal de Santos. Mapas de Santos: Plano Diretor, Lei de Uso e Ocupação do Solo e Mapas Complementares. COLEAURLAQUI, 2026. Publicado em 18 de março de 2026; atualizado em 16 de junho de 2026. Acesso em 10 de outubro de 2026.

23 IBGE I. Censo demográfico 2010. IBGE: Insituto Brasileiro de Geografia e 2010.

24 U.S. Geological Survey. Landsat collection 2 Level-2 science products. https://www.usgs.gov/landsat-missions/landsat-collection-2-level-2-science-products (accessed 2026-08-30).

25 Ganem F, et al. Mosqlimate: a platform to providing automatable access to data and forecasting models for arbovirus disease. arXiv preprint 2410.18945 2024. doi: 10.48550/arXiv.2410.18945.

26 Watts DM, Burke DS, Harrison BA, Whitmire RE, Nisalak A. Effect of temperature on the vector efficiency of aedes aegypti for dengue 2 virus. The American journal of tropical medicine and hygiene 1987; 36: 143–152.

27 Rypdal M, Sugihara G. Inter-outbreak stability reflects the size of the susceptible pool and forecasts magnitudes of seasonal epidemics. Nature communications 2019; 10: 2374.

28 Malakar NK, Hulley GC, Hook SJ, Laraby K, Cook M, Schott JR. An operational land surface temperature product for Landsat thermal data: Methodology and validation. IEEE Transactions on Geoscience and Remote Sensing 2018; 56: 5717–5735.

29 Rouse JW, Haas RH, Schell JA, Deering DW. Monitoring vegetation systems in the Great Plains with ERTS. In Third Earth Resources Technology Satellite-1 Symposium, volume 1 of NASA SP-351, pages 309–317, Washington, DC, 1974. NASA.

30 Zhu Z, Woodcock CE. Object-based cloud and cloud shadow detection in Landsat imagery. Remote Sensing of Environment 2012; 118: 83–94.

31 Santos SAFd, Karam HA. Partitioned variance analysis of dengue incidence in rio de janeiro city: Exploring the impact of urban thermal structure and neighborhood clustering. Anuário do Instituto de Geociências 2025; 48: e58204.

32 Farinelli EC, Baquero OS, Stephan C, Chiaravalloti-Neto F. Low socioeconomic condition and the risk of dengue fever: A direct relationship. Acta Tropica 2018; 180: 47–57.

33 Hayes JM, García-Rivera E, Flores-Reyna R, et al. Risk factors for infection during a severe dengue outbreak in el salvador in 2000. The American journal of tropical medicine and hygiene 2003; 69: 629–633.

34 Rue H, Martino S, Chopin N. Approximate Bayesian inference for latent Gaussian models by using integrated nested Laplace approximations. Journal of the Royal Statistical Society: Series B (Statistical Methodology) 2009; 71: 319–392.

35 R-INLA Project. R-INLA: Full bayesian analysis on latent gaussian models using integrated nested Laplace approximations. https://www.r-inla.org. R package version X.X.XX. Accessed October 8, 2026.

36 Chan Y, Ho B, Chan K. Aedes aegypti (l.) and aedes albopictus (skuse) in singapore city: 5. observations in relation to dengue haemorrhagic fever. Bulletin of the World Health Organization 1971; 44: 651.

37 Powell JR, Tabachnick WJ. History of domestication and spread of aedes aegypti-a review. Memórias do Instituto Oswaldo Cruz 2013; 108: 11–17.

38 Groseclose SL, Buckeridge DL. Public health surveillance systems: recent advances in their use and evaluation. Annual review of public health 2017; 38: 57–79.

39 Oliveira Roster K, Martinelli T, Connaughton C, Santillana M, Rodrigues FA. Impact of the COVID-19 pandemic on dengue in Brazil: interrupted time series analysis of changes in surveillance and transmission. PLoS Negl Trop Dis 2024; 18: e0012726.

40 Chen Y, Li N, Lourenço J, et al. Measuring the effects of COVID-19-related disruption on dengue transmission in southeast Asia and Latin America: a statistical modelling study. Lancet Infect Dis 2022; 22: 657–667.

