## Supplementary Material for "Identifying the climate and ecological drivers to forecast dengue at infra-municipal scales"

**S6 Software and reproducibility** **49**

### S1 Data preparation

#### S1.1 Socio-economic and demographic data preparation

Supplementary Table details the specific demographic and socioeconomic data calculations (see Table S1), while Supplementary Table S2 lists their extraction sources and links.

In the formulas below, $H$ denotes Households and Pop denotes Population. Specifically: $H_{\text{total}}$ represents the total permanent private households; $H_{\text{collected}}$ refers to households with garbage collection services; $H_{\text{network}}$ indicates households connected to the general water or sewage network; $H_{\text{septic}}$ denotes households with a septic tank; and $H_{\text{income} \leq 1/2 \text{ m.w.}}$ represents households with a monthly income of up to half a minimum wage.

Table S1: Supplementary Table : Calculation formulas of the municipal-level variables extracted from the 2010 Brazilian Census.

| **Variable** | **Calculation Formula** |
| --- | --- |
| *Infrastructural Deficits* | |
| No Garbage Collection | $P_{\text{garbage}} = 100 - \left(\frac{H_{\text{collected}}}{H_{\text{total}}} \times 100\right)$ |
| No Regular Water | $P_{\text{water}} = 100 - \left(\frac{H_{\text{network}}}{H_{\text{total}}} \times 100\right)$ |
| Inadequate Sewage | $P_{\text{sewage}} = 100 - \left(\frac{H_{\text{network}} + H_{\text{septic}}}{H_{\text{total}}} \times 100\right)$ |
| *Demography and Land Use* | |
| Population Density | $Dens = \frac{\text{Total Population}}{\text{Territorial Area (km}^2\text{)}}$ |
| Residents per Household | $M_{\text{residents}} = \frac{\text{Total Population}}{H_{\text{total}}}$ |
| Racial Composition | $P_{\text{black\_pardo}} = \left(\frac{\text{Black Pop.} + \text{Pardo Pop.}}{\text{Total Population}}\right) \times 100$ |
| *Socioeconomic and Educational* | |
| Mean Income | Direct extraction (Mean nominal monthly income in BRL) |
| Poverty | $P_{\text{poverty}} = \left(\frac{\sum (H_{\text{income} \leq 1/2 \text{ m.w.}})}{H_{\text{total}}}\right) \times 100$ |
| Low Education | $P_{\text{low\_edu}} = \left(\frac{\text{Illiterate Pop.}}{\text{Total Pop.}_{\geq 10 \text{ years}}}\right) \times 100$ |

#### S1.2 Merging of neighbourhoods without population

A neighbourhood with zero recorded population is unusable in an incidence-*rate* model: the ratio is undefined and the offset $\log(\text{population}/10^5)$ diverges. This arises for two reasons: neighbourhoods that are non-residential or whose Census count is truncated (industrial, port and conservation areas), and three neighbourhoods created administratively after the 2010 Census, which never had their own row in the reference Census.

The strategie implemented was Merging by longest shared border, where the problematic neighbourhood

Table S2: Data sources and direct links for the municipal-level variables from the SIDRA/IBGE database.

| Variable | Source (SIDRA) |
| --- | --- |
| **No Garbage Collection** | Table 1395 |
| **No Regular Water** | Table 1395 |
| **Inadequate Sewage** | Table 3219 |
| **Population Density** | Table 1301 |
| **Residents per Household** | Table 136 & Table 3152 |
| **Racial Composition** | Table 136 |
| **Mean Income** | Table 1381 |
| **Poverty** | Table 3261 |
| **Low Education** | Table 1383 |

is merged, geographically and statistically, into the neighbour with which it shares the longest physical border.

The merge procedure is as follows. For each eligible neighbourhood, the geometric intersection with all non-eligible neighbourhoods is computed; among physical neighbours, the destination is the one with the greatest shared border *length*, rather than an administrative or population-based criterion, the rationale being that the problematic area is absorbed by the neighbour with which it is geographically most blended. If it has no topologically adjacent neighbour (an isolated polygon), the destination is instead the neighbour with the smallest centroid-to-centroid distance.

Covariates are recombined according to their nature:

- **Extensive counts** (total households, residents, area, population by category) are summed;
- **Mean income** is recomputed as a population-weighted average, so that a small neighbourhood of very different income does not distort the composite as strongly as a large one;
- **Mean residents per household** is recomputed as a household-weighted average, by the same argument.

The geometry of the composite area is the polygon union of the originals, preserving topology for the contiguity graph. Table S3 presents the neighbourhoods that were merged along with the area to which they were unified. Figure S1 presents the map of the city before and after the merging.

#### S1.3 Population offset

Even after merging, a final numerical safeguard replaces any population still missing or zero by one inhabitant before computing the offset, solely to prevent $-\infty$ from breaking the model fit. The offset is defined per 100,000 inhabitants,

$$\texttt{log\_offset} = \log\left(\frac{\text{population}}{100\,000}\right). \tag{S1}$$

| Merged Neighbourhood | Target Area |
|---|---|
| CHINES | VALONGO |
| MORRO EMBARE | MORRO MARAPE |
| OUTEIRINHOS | MACUCO |
| PORTO ALEMOA | ALEMOA |
| PORTO MACUCO | ESTUARIO |
| PORTO PAQUETA | PAQUETA |
| PORTO PONTA DA PRAIA | PONTA DA PRAIA |
| PORTO SABOO | SABOO |
| PORTO VALONGO | CENTRO |
| VILA GILDA | RADIO CLUBE |
| VILA HAYDEN | EMBARE |
| VILA MATHIAS | ENCRUZILHADA |

Table S3: Mapping of merged neighbourhoods.

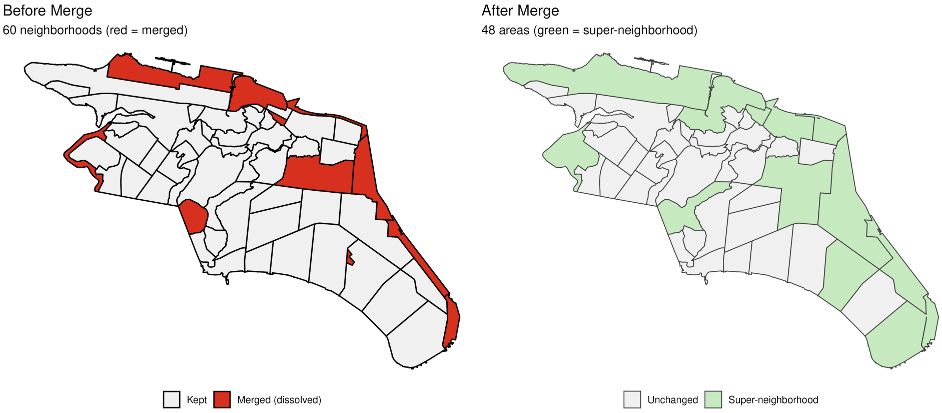

Figure S1: Map of Santos before and after the neighbour merging.

The audit routine explicitly lists every neighbourhood left with population equal to one (indicating the emergency correction fired) or `NA` (indicating a name-matching failure), so that any area escaping the merge cascade is detected before the model is run.

#### S1.4 Entomological data

The treatment of mosquito abundance separates two independent problems: what to do when there is no entomological surveillance at all, and how to lag the mosquito effect in time.

**S1.4.1 Neighbourhoods with no trap** These are identified by summing the trap count over the whole series. When there is no record of a trap in a neighbourhood, we know there is no entomological vigilance, so there might be mosquitoes, but we simply have no data for that neighbourhood. To solve that, we do Spatial imputation where, given a neighbourhood with zero traps, its monthly trap count is imputed from the mean of contiguous neighbourhoods that do have a trap in that same month, using the queen adjacency of the merged map. Neighbourhoods with no such neighbour remain unimputed.

Because an imputed value is a spatial extrapolation rather than a measurement, its use is reported as an explicit study assumption. This process, of course, occurred after the Merging of neighbourhoods without population.

#### S1.5 Landsat processing

**S1.5.1 Products and inclusion criteria** Landsat Collection 2 Level-2 Science Products were obtained from the USGS EarthExplorer portal.

Level-2 products were preferred over Level-1 because they are delivered atmospherically corrected and analysis-ready, with calibration applied consistently across the archive[1]. All bands are distributed resampled to a common 30 m grid, including the thermal bands, which are natively coarser and oversampled by the provider.

Only Tier 1 scenes were retained. Tier 1 comprises Level-1 Precision and Terrain-corrected data with well-characterised radiometry, inter-calibrated across instruments, whose georegistration falls within a prescribed image-to-image tolerance of $\leq 12$ m radial root mean square error; scenes failing this criterion are assigned to Tier 2[2]. Mixing tiers would introduce inter-date geolocation jitter indistinguishable from genuine sub-pixel change.

Four raster layers are required per scene: red and near-infrared surface reflectance, surface temperature, and the per-pixel quality band. Band numbering differs between sensor generations (Table S4), and the correspondence is resolved automatically from the scene identifier; applying the wrong mapping would yield a plausible-looking but entirely incorrect vegetation index.

Table S4: Band correspondence across Landsat sensor generations.

| Sensor | Red | Near-infrared | Thermal |
| --- | --- | --- | --- |
| TM (Landsat 4, 5) | `SR_B3` | `SR_B4` | `ST_B6` |
| ETM+ (Landsat 7) | `SR_B3` | `SR_B4` | `ST_B6` |
| OLI/TIRS (Landsat 8, 9) | `SR_B4` | `SR_B5` | `ST_B10` |

##### S1.5.2 Radiometric calibration

**Origin of the stored values.** Level-2 products are the end of a processing chain that applies geometric correction, radiometric calibration and atmospheric correction. The quantities emerging from that chain are continuous physical variables, but they are not distributed in that form: before delivery the provider quantises each value into a 16-bit unsigned integer, and these integers, digital numbers (DN), are what each pixel of the delivered files contains[3]. Two consequences follow. A Level-2 DN carries no physical unit, so analysis performed directly on DNs is meaningless. And, less obviously, a Level-2 DN is *not* the raw at-sensor count of the corresponding Level-1 product: it encodes an already corrected quantity, so no further radiometric or atmospheric processing is appropriate, only the quantisation must be undone.

**Recovering physical values.** The provider supplies a scale factor and an additive offset per band, applied in that order, so that $\text{physical value} = \text{DN} \times \text{scale} + \text{offset}$[3]. For Collection 2,

$$\rho = \text{DN} \times 2.75 \times 10^{-5} - 0.2, \tag{S2}$$

$$T_{\text{s}}(\text{K}) = \text{DN} \times 3.41802 \times 10^{-3} + 149.0, \tag{S3}$$

$$\text{LST}(^{\circ}\text{C}) = T_{\text{s}}(\text{K}) - 273.15. \tag{S4}$$

For scale, a stored value of 18 639 in a reflectance band corresponds to $\rho = 0.313$, and 44 947 in the thermal band to $T_s = 302.6\,\text{K}$, about $29.5\,^\circ\text{C}$[3].

Rather than assuming these coefficients constant across the archive, the pipeline reads the scale and offset recorded in each scene’s own metadata file, taking the values from the Level-2 parameter groups. Identically named keys occur in both the Level-1 and Level-2 sections with different values, so each lookup is scoped to the appropriate group. The published constants serve only as a fallback when metadata is unreadable, and any per-scene departure is logged.

**Fill values and valid ranges.** A digital number of zero denotes fill rather than measurement: scene borders, the gaps produced by the Landsat 7 scan-line corrector failure, and pixels for which the product could not be generated. These were set to missing before rescaling. The step is not optional: left in place, a fill value would rescale through Equation (S2) to a reflectance of exactly $-0.2$, physically impossible yet propagating silently into any subsequent arithmetic.

Scaled reflectance was then restricted to $[0, 1]$, which is not an arbitrary bound: it corresponds exactly to the valid digital-number range of 7273–43636 specified for the reflectance product[3], the two limits mapping through Equation (S2) to 0.000 and 1.000.

###### S1.5.3 Vegetation index

NDVI was computed from calibrated red and near-infrared surface reflectance following Rouse et al.[4]:

$$\text{NDVI} = \frac{\rho_{\text{nir}} - \rho_{\text{red}}}{\rho_{\text{nir}} + \rho_{\text{red}}}. \tag{S5}$$

The index exploits the contrast between chlorophyll absorption in the red and strong near-infrared reflectance from leaf mesophyll[5]. It is bounded to $[-1, 1]$ by construction, with values below zero indicating water or snow, values up to roughly 0.2 corresponding to bare soil, rock and built surfaces, and values above roughly 0.5 indicating dense photosynthetically active vegetation. Across the study area the resulting values fall almost entirely within the range expected for a mixed coastal urban surface, with neighbourhood medians spanning roughly 0.2 to 0.5 (Figure S2).

###### S1.5.4 Land surface temperature

The operational surface temperature product was used rather than deriving LST from at-sensor brightness temperature. That product applies a single-channel algorithm combining thermal radiance with atmospheric profiles from reanalysis, emissivity from the ASTER Global Emissivity Database, and a radiative transfer correction[6,7].

Using the operational product has two consequences. No additional emissivity or atmospheric correction was applied, since doing so on an already corrected product would double-correct. And the values are *surface* temperature, not near-surface air temperature; the two can differ substantially over dark impervious surfaces at midday[8]. Landsat crosses in the mid-morning, so retrievals are daytime measurements and not daily means. The magnitude of that difference is visible in the record itself: plotted against monthly air temperature from the local weather station, the retrieved surface temperature covaries closely but sits systematically above it (Figure S3), by an amount consistent with the daytime offsets reported for urban surfaces[8].

Between neighbourhoods, median surface temperature spans several degrees (Figure S4).

The accuracy of the product is condition- and surface-dependent rather than a single global figure: validation yields sub-kelvin agreement over homogeneous targets such as inland water bodies, with larger discrepancies over heterogeneous terrain[6].

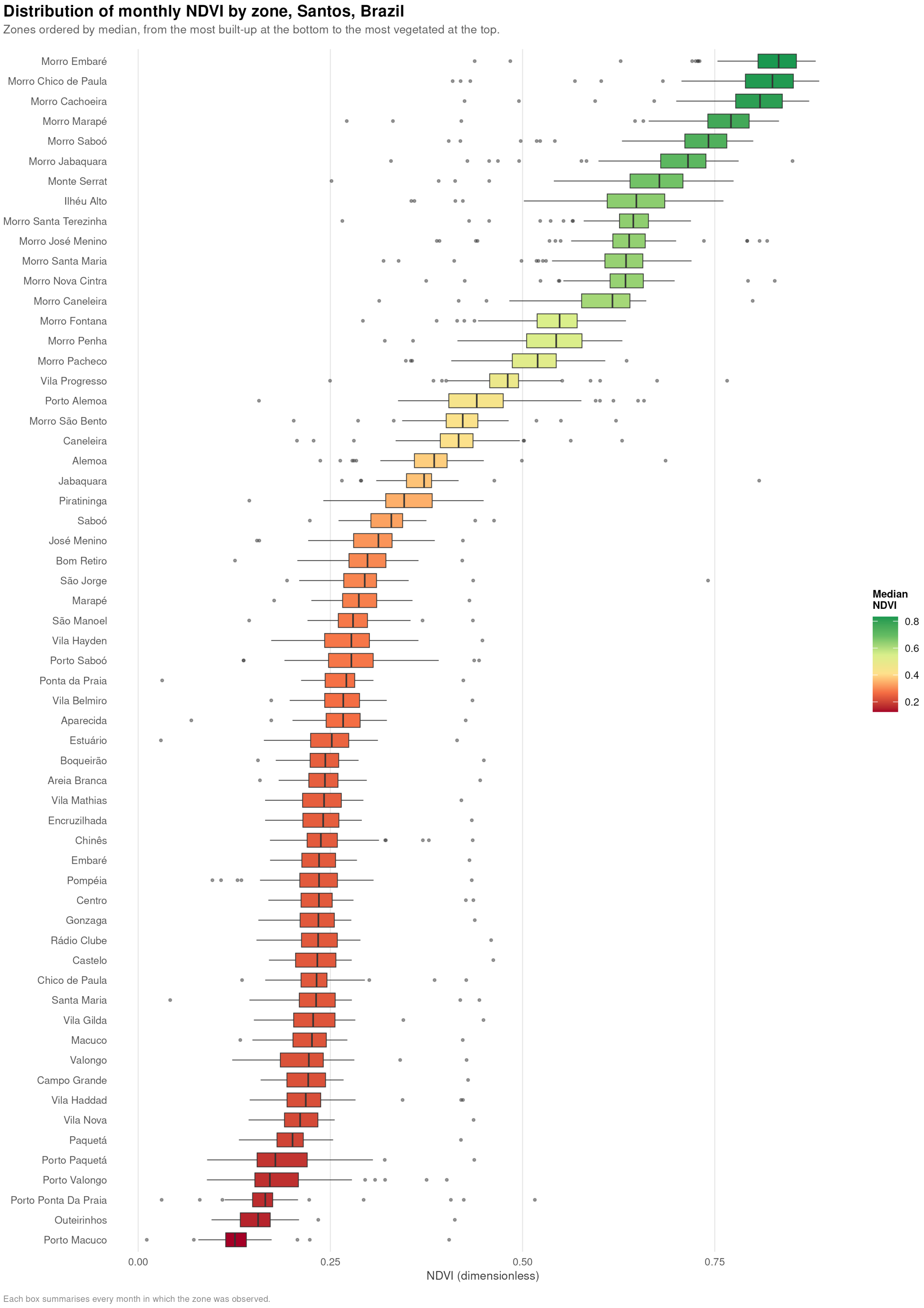

Figure S2: Distribution of monthly NDVI within each neighbourhood over the study period, ordered by median. The spread between the most built-up and the most vegetated neighbourhoods is the spatial contrast the model exploits.

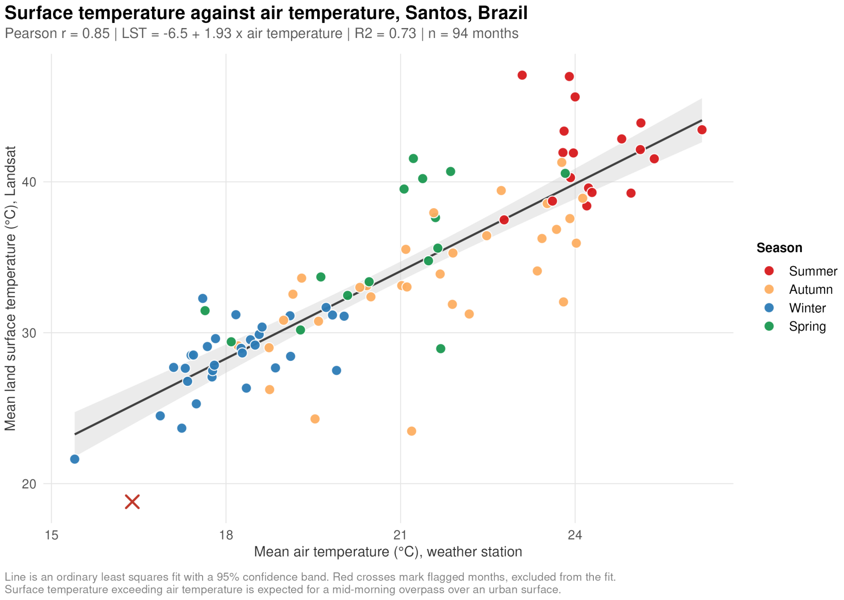

Figure S3: Monthly city-wide surface temperature against air temperature measured at the ground station. The two quantities track one another across the seasonal cycle while differing in level, which is the expected relationship rather than a discrepancy. Months flagged as low quality are marked and excluded from the fit.

**S1.5.5 Quality masking** Per-pixel quality was assessed with the `QA_PIXEL` band, generated during Level-1 processing and carried into the Level-2 product[1]. It is produced by the C Function of Mask (CFMask), which populates cloud, cloud confidence, cloud shadow and snow/ice flags as bit-mapped values. CFMask derives from Fmask, introduced by Zhu and Woodcock[9] and extended to Landsat 8 and Sentinel-2 by Zhu et al.[10]; the original MATLAB implementation, developed at Boston University, was translated into C at USGS EROS for operational use[11]. Fmask separates potential cloud pixels using rules based on the physical properties of clouds, combines temperature, spectral variability and brightness probabilities into a cloud probability mask, and derives shadows by projecting three-dimensional cloud objects onto the ground[9]. Evaluated against manually derived validation masks, CFMask was recommended for operational cloud and cloud shadow detection[12].

Bits were decoded individually and a pixel discarded if any of the following was set: fill (bit 0), dilated cloud (bit 1), cloud (bit 3), cloud shadow (bit 4), snow/ice (bit 5), or water (bit 7).

**Water.** Water surfaces were excluded because their very high thermal inertia makes their surface temperature uninformative about land-surface behaviour, and because their strongly negative vegetation index would depress zonal means for reasons unrelated to terrestrial vegetation. Consequently zones with a large water fraction retain fewer valid pixels; the contributing pixel count is reported alongside every aggregate statistic and should be consulted before interpreting such zones. The consequence is quantified in Figure S5, which reports the fraction of neighbourhoods retaining at least one valid thermal pixel in each month.

**Cirrus.** The cirrus flag (bit 2) was deliberately *not* masked. Detection of cirrus relies on a dedicated shortwave band carried only by the Operational Land Imager (OLI) aboard Landsat 8 and 9, which has no counterpart on the earlier TM and ETM+ instruments[10]. The flag is therefore never raised on Landsat 4–7 acquisitions, not because those scenes are free of cirrus but because their sensors cannot detect it. Masking on this bit would consequently apply a stricter screening criterion to the later part of the series than to the earlier part, introducing a sensor-dependent discontinuity that would be indistinguishable from genuine change. Residual cirrus is instead addressed by the physical range tests described below.

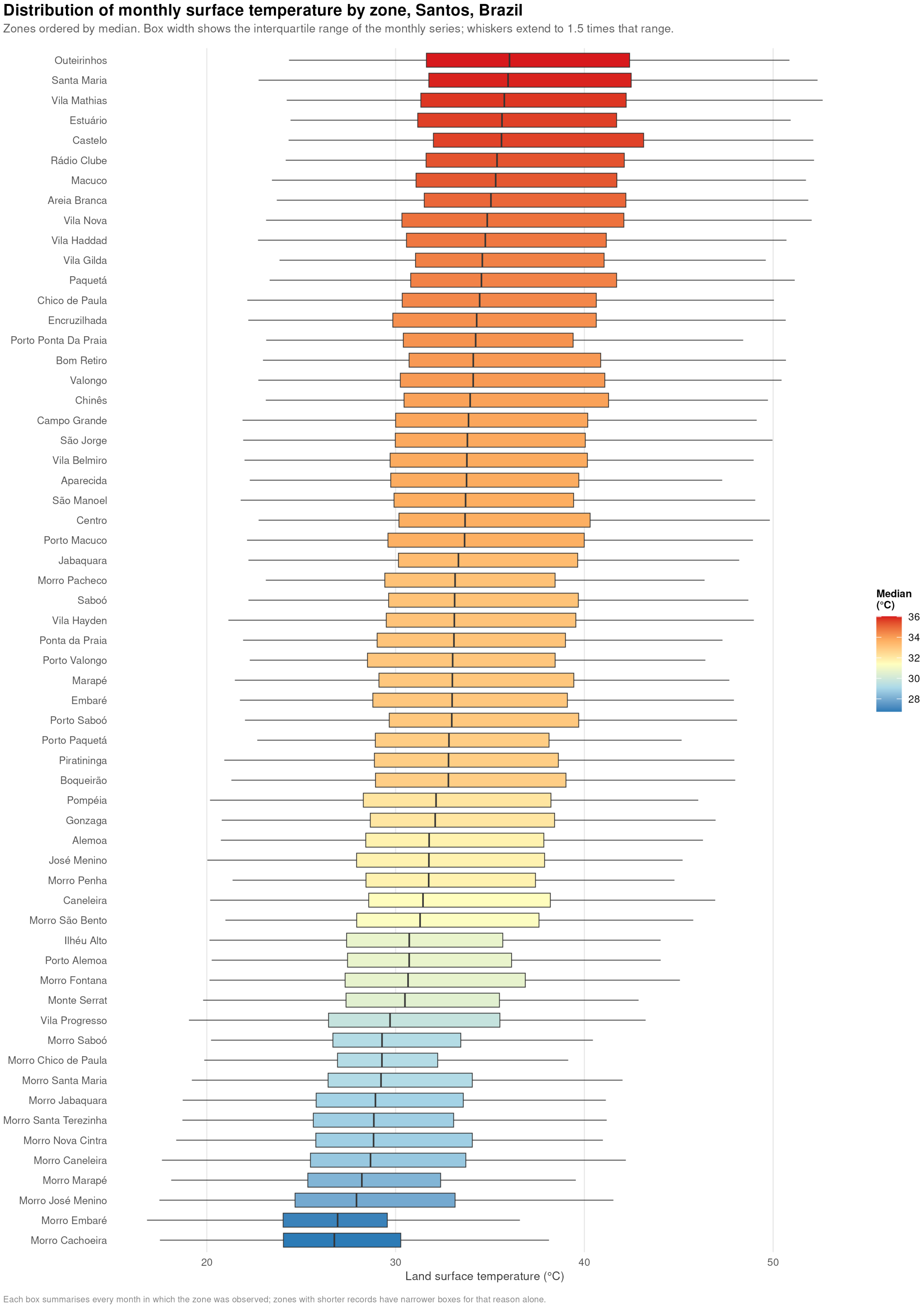

Figure S4: Distribution of monthly land surface temperature within each neighbourhood, ordered by median.

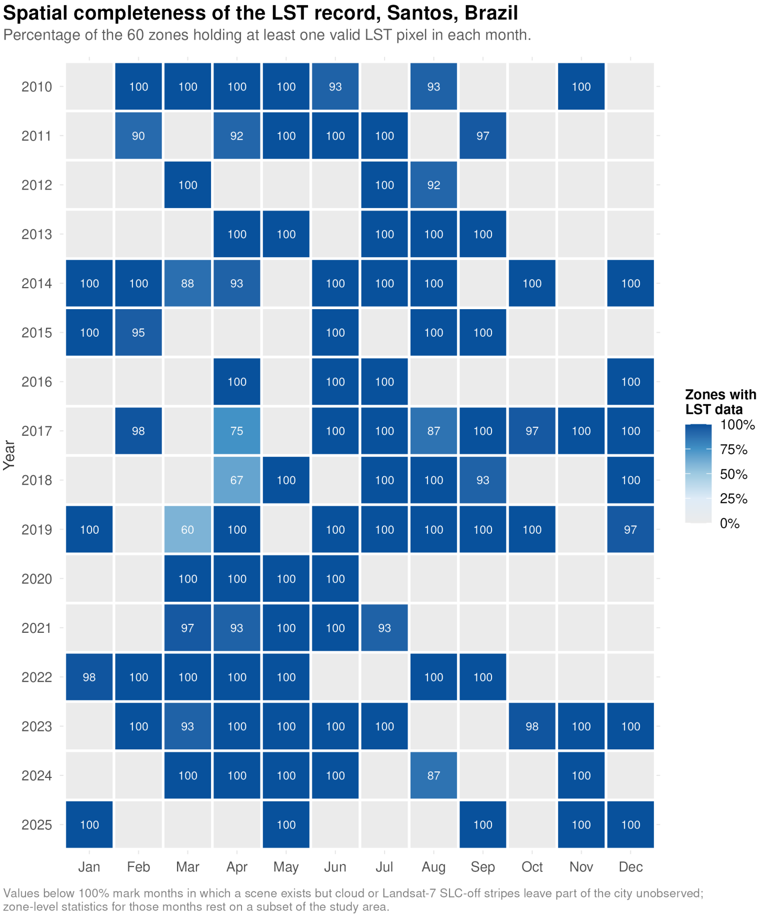

Figure S5: Spatial completeness of the surface temperature record. Values below 100% identify months in which an acquisition exists but cloud, scan-line corrector gaps or water masking leave part of the study area unobserved.

**Documented limitations.** Three limitations are stated by the algorithm's providers[11]. First, like other cloud algorithms, CFMask may have difficulties over bright targets, among which building tops and beaches are explicitly listed, both prevalent in a coastal urban study area. Independent evaluations indicate that these difficulties take the form of commission errors: a multi-algorithm intercomparison found the worst performance of all tested cloud masks over urban areas, attributed to the presence of bright targets[13]. Second, optically thin clouds are intrinsically difficult to identify and have a higher probability of being omitted; residual contamination of this kind is addressed downstream by the physical range tests. Third, algorithm performance has been validated for cloud detection and, to a lesser extent, for cloud shadow, but no rigorous evaluation of the snow/ice detection has been performed[11].

The snow/ice flag warrants a specific comment. Although snow does not occur in the study area, the flag cannot be assumed inactive on that basis: bright surfaces are a documented source of confusion for this algorithm, and beaches appear in the same list of problematic targets[11]. The flag was retained in the mask, so it is possible that some beach pixels were removed along with genuine artefacts. Two considerations limit the consequences. The affected surface is confined to a narrow coastal fringe, and any resulting loss of valid pixels is reflected in the pixel counts in every zonal statistic, which are the basis on which zones with weak observational support are identified. More importantly, the covariate is not a monthly value but a single number per neighbourhood, obtained by first expressing each month as a contrast against the city-wide mean of that same month and then averaging those contrasts over the whole historical series, weighted by valid pixel count. A surface type removed systematically in every acquisition is therefore absent from both the neighbourhood value and the city-wide reference it is compared against, in every month that enters the average. Its effect is to restrict the surface over which the neighbourhood's thermal and vegetation profile is characterised, that is, to alter the spatial support of the estimate, rather than to introduce a temporal artefact, since there is no time dimension left in the covariate for such an artefact to appear in.

###### S1.5.6 Sensor continuity

The series combines TM, ETM+ and OLI acquisitions. These instruments differ in spectral response, and Roy et al.[14] report small systematic differences in surface reflectance and NDVI between ETM+ and OLI, together with coefficients for harmonising them. We did not apply this harmonisation: the published coefficients cover the ETM+/OLI pair and not the TM acquisitions of the earlier series, so applying them would harmonise one sensor transition while leaving another uncorrected.

The covariates are constructed as contrasts against the city-wide mean of the same acquisition, so that any bias shared by all pixels of a scene enters both the neighbourhood value and the reference from which it is subtracted, and cancels. Rather than assume this cancellation, we measured it directly on the 106 calendar months containing more than one usable scene (Section S1.5.7). Between-instrument discrepancies of 3.86 °C in LST and 0.043 in NDVI on the absolute scale fall to 0.82 °C and 0.030 once the contrast is taken, which against a between-neighbourhood spread of 2.87 °C and 0.199 implies covariate reliabilities of 0.91 and 0.96. Regression coefficients fitted on these covariates are therefore attenuated towards the null by roughly nine and four per cent respectively, and the effect sizes reported below should be read as conservative.

The sensor contributing to each observation is recorded, and the sensor composition of each aggregation period is reported, so that residual sensor effects can be assessed.

###### S1.5.7 Agreement between Landsat instruments

Because the monthly composites draw on Landsat 5, 7, 8 and 9, a month may be built from scenes acquired by different instruments, whose spectral responses and calibration differ. If those differences propagated into the covariate they would appear to the model as spatial or temporal variation that has no physical counterpart. We quantified them on the subset of the record where the question can be asked directly: the calendar months containing at least two usable scenes.

Table S5: Landsat missions and sensors available in each year of the period from which imagery was drawn. TM = Thematic Mapper; ETM+ = Enhanced Thematic Mapper Plus; OLI/TIRS = Operational Land Imager / Thermal Infrared Sensor.

| Year | Satellite | Sensor |
| --- | --- | --- |
| 2010 | Landsat 5, Landsat 7 | TM, ETM+ |
| 2011 | Landsat 5[a], Landsat 7 | TM, ETM+ |
| 2012 | Landsat 7 | ETM+ |
| 2013 | Landsat 7, Landsat 8[b] | ETM+, OLI/TIRS |
| 2014–2021 | Landsat 7, Landsat 8 | ETM+, OLI/TIRS |
| 2022 | Landsat 7[c], Landsat 8, Landsat 9 | ETM+, OLI/TIRS |
| 2023 | Landsat 7[c], Landsat 8, Landsat 9 | ETM+, OLI/TIRS |
| 2024 | Landsat 7[d], Landsat 8, Landsat 9 | ETM+, OLI/TIRS |
| 2025 | Landsat 8, Landsat 9 | OLI/TIRS |

[a] Landsat 5 TM acquisitions were suspended in November 2011 following an electronics failure; the satellite was decommissioned in June 2013.

[b] Landsat 8 was launched in February 2013; imagery is available from April 2013 onwards.

[c] The Landsat 7 nominal science mission ended in April 2022; the satellite subsequently operated in an extended mission at a lowered orbit.

[d] Landsat 7 imaging was suspended on 19 January 2024.

Landsat 9 carries OLI-2 and TIRS-2, functionally equivalent copies of the Landsat 8 instruments, and was launched on 27 September 2021.

**Design and its central limitation** Two scenes from different satellites are never simultaneous; over the same path the Landsat 7 and Landsat 8 overpasses are separated by about eight days. A difference measured between them includes instrument bias and surface changes during the intervening days, rather than a pure instrument effect. No comparison of this kind can separate the two components on its own, and a between-instrument difference must be read as an *upper bound* on the sensor contribution.

The design supplies a control for that confound. Santos falls in the overlap of WRS-2 path/rows 219/076 and 219/077, so a single satellite frequently acquires the city twice on the *same day*. Among the same-instrument pairs the median acquisition gap is zero days (Table S9), which means the residual difference in those pairs contains no real surface change at all: it is the irreducible noise of the measurement itself, arising from differing viewing geometry, differing valid-pixel coverage between the two path/rows, and the zonal averaging. Any between-instrument difference in excess of that floor is the part plausibly attributable to the instruments.

All comparisons are made at the level of the analytical unit, that is, the neighbourhood mean, and are reported both for the absolute value and for the anomaly, the latter being the form in which the variable actually enters the model.

**Cancellation of common-mode bias** Table S6 contrasts the two scales. Between instruments, the mean absolute discrepancy in LST is $3.86\,^\circ\mathrm{C}$ on the absolute scale and $0.82\,^\circ\mathrm{C}$ on the anomaly scale, a reduction of 78.9 per cent; the same-instrument control gives $1.43\,^\circ\mathrm{C}$ and $0.35\,^\circ\mathrm{C}$. Subtracting the city-wide mean therefore removes about four fifths of the disagreement, which is the signature of a shift applied uniformly across a scene.

For NDVI the reduction is only 29.0 per cent, and in the same-instrument rows it is marginally negative. This is not evidence of a worse problem but of a smaller one: a ratio cannot fall far when its numerator is already small. The NDVI discrepancy between instruments is 0.043 before the transformation, so there is little common-mode component available to remove, and once it is gone the residual is dominated by the sampling noise of the zonal mean, which the subtraction of a city-wide mean estimated from the same noisy pixels cannot reduce and may very slightly inflate. The proportional reduction is thus uninformative for NDVI, and the question of whether 0.030 matters must be settled by comparing it against the spatial contrast the model exploits, not against the raw difference.

**Measurement error and attenuation of the estimates** Table S7 performs that comparison. The signal is the standard deviation of the neighbourhood anomaly across zones and scenes; the noise is recovered from the paired difference, whose variance is twice the error variance of a single measurement when the two errors are independent. The ratio of true to observed variance is the classical reliability coefficient $\lambda$, and a regression coefficient fitted on a covariate measured with reliability $\lambda$ is attenuated towards the null by approximately the factor $\lambda$.

The between-neighbourhood spread is 2.87 °C for LST and 0.199 for NDVI, against measurement noise of 0.87 °C and 0.040. This yields signal-to-noise ratios of 3.16 and 4.87 and reliabilities of 0.909 and 0.960, corresponding to attenuation of 9.1 and 4.0 per cent. The same-instrument rows put a floor under those figures: even if the entire record came from a single satellite, attenuation of 2.7 and 0.9 per cent would remain, so only the excess above that floor could conceivably be removed by harmonisation. This has two implications. First, the proportional reduction in Table S6 is a misleading guide when read alone: NDVI, whose reduction was the smaller of the two, is in fact the better-conditioned covariate, because a ratio cannot fall far when its numerator is already small, whereas what determines the impact on inference is the size of the error relative to the spatial contrast the model exploits. Second, attenuation of this magnitude biases coefficients towards zero and never away from it.

**Spatial pattern, ranking and scale** A model built on spatial contrasts depends less on the absolute level assigned to a neighbourhood than on whether the instruments agree about which neighbourhoods are warmer or greener than which. Table S8 addresses this by computing the agreement statistics *within* each scene pair, across neighbourhoods, and only then taking the median over pairs; pooling every zone-pair from every month into a single correlation would confound spatial with seasonal variation and inflate the result.

Between instruments the median Spearman correlation of neighbourhood anomalies is 0.949 for LST and 0.970 for NDVI, against same-instrument references of 0.981 and 0.987. The rank ordering of neighbourhoods is therefore essentially preserved across satellites, and the small shortfall relative to the control is of the same order as the noise the control itself contains.

The concordance correlation coefficient makes the cancellation argument concrete. For LST between instruments it is 0.481 on the absolute scale but 0.949 on the anomaly scale, while the Pearson correlation is 0.949 in both cases. Since Lin’s coefficient, unlike Pearson’s, penalises departure from the identity line, this pattern can only arise if the two instruments trace the same spatial pattern displaced by a substantial constant, and if that constant is removed by the anomaly. The transformation is thus shown to work rather than assumed to.

The standardised major axis slopes range from 0.971 to 1.000 across all comparisons. An additive transformation can only repair an additive discrepancy: had the instruments differed in gain, compressing or stretching the spatial contrast, the anomaly would have left that difference intact. The slopes rule out any such gain effect at the resolution of these data.

**Directional bias** Table S9 reports the signed difference with the older instrument always taken as the reference. Significance is assessed over scene pairs rather than over neighbourhoods: neighbourhoods within one scene pair share an atmosphere, an acquisition date and a calibration, and treating the several dozen of them as independent observations would understate the standard error by roughly the square root of their number.

The only well-supported effect is in NDVI, where Landsat 8 reads 0.0210 units higher than Landsat 7

(95% CI 0.0126 to 0.0295, $p < 0.001$, $n = 30$ scene pairs). The direction and magnitude agree with published Landsat 7-to-8 continuity work[14], which is a useful external check on the processing chain. Because the effect is a near-uniform offset it is absorbed by the anomaly, which is why the NDVI reliability in Table S7 remains at 0.96 despite its presence. The corresponding LST comparison is null ($-0.27^\circ$C, $p = 0.74$), as is the Landsat 9-to-8 transition in both variables.

The remaining rows rest on two or three scene pairs and are reported for completeness only; with one or two degrees of freedom neither their intervals nor their $p$-values carry useful information, and the narrow interval on the Landsat 9-to-7 LST comparison reflects an accident of two similar observations rather than a precise estimate. No inference is drawn from them.

The Bland–Altman limits in the lower block bracket about 95 per cent of the observed discrepancies and describe the worst case rather than the typical one. They are wide on the absolute scale, as expected given that they include real surface change over an eight-day median gap, and they are the quantity to cite if a single-scene value is ever used directly rather than as a contrast.

**Assumptions and residual uncertainty** Three limitations qualify the above. The analysis is restricted to months containing more than one scene, which need not be representative of months covered by a single acquisition. The noise estimate assumes the errors of the two scenes in a pair are independent; if both were affected by the same residual atmospheric artefact the noise would be understated and the reliabilities correspondingly optimistic, though the independent atmospheric correction applied to each scene makes strong dependence unlikely. Finally, between-instrument differences remain an upper bound on the sensor effect, since the eight-day gap admits genuine change; the same-day control quantifies the measurement floor but not that intermediate component.

None of these qualifications alters the conclusion. Under the anomaly specification the inter-sensor contribution to measurement error is small relative to the between-neighbourhood contrast, the spatial ordering on which the model relies is preserved across instruments, no gain difference is present, and the one systematic bias detected is additive and cancels by construction. We retain the full multi-sensor record and report effect sizes as lower bounds, rather than applying a cross-sensor harmonisation whose expected benefit is a few percentage points of attenuation.

The multi-sensor record is retained in full, with no cross-sensor harmonisation applied and no change to the model specification, a decision that rests on our tests rather than on assumptions.

Table S6: Agreement between Landsat scenes acquired within the same calendar month, measured at the zone level. *Between instruments* compares scenes from different satellites; *same instrument* compares scenes from the same satellite and, since the median acquisition gap in that group is zero days, isolates the measurement floor rather than real surface change. The final columns report the same comparison after each zone is expressed as a deviation from the city-wide mean of its own scene, which is the form in which the variable enters the model; the reduction column gives the percentage decrease in mean absolute difference achieved by that transformation. The reduction is informative for LST but not for NDVI, whose raw discrepancy is already small; see Table S7.

| | | | Absolute values | | | Anomalies | |
| --- | --- | --- | --- | --- | --- | --- | --- |
| Variable | Comparison | $n$ pairs | Mean diff. | Mean abs. diff. | Mean abs. diff. (%) | Mean abs. diff. | Reduction (%) |
| LST ($^\circ$C) | Between instruments | 2374 | -0.99 | 3.86 | 11.6 | 0.82 | 78.9 |
| | Same instrument | 3564 | -0.50 | 1.43 | 4.8 | 0.35 | 75.8 |
| NDVI | Between instruments | 2433 | 0.0069 | 0.0429 | 14.7 | 0.0304 | 29.0 |
| | Same instrument | 3622 | -0.0014 | 0.0142 | 4.3 | 0.0149 | -4.9 |

**S1.5.8 Physical plausibility filtering** Residual artefacts survive quality masking, principally from unmasked thin cirrus, cloud-shadow edges, scene-border effects and the Landsat 7 scan-line corrector

Table S7: Reliability of the covariate as it enters the model. The signal is the standard deviation of the zone anomaly across neighbourhoods and scenes; the noise is the standard deviation of the paired difference divided by $\sqrt{2}$, which estimates the error of a single measurement. Reliability is $\lambda = \sigma^2_{\text{true}}/\sigma^2_{\text{observed}}$; a regression coefficient fitted on a covariate with reliability $\lambda$ is attenuated towards the null by approximately the factor $\lambda$, and the final column reports that attenuation as a percentage. The same-instrument rows give the attenuation that would remain even if every scene came from one satellite, and therefore bound the part of the degradation that harmonisation could remove.

| Variable | Comparison | Signal SD | Noise SD | SNR | $\lambda$ | Attenuation (%) |
| --- | --- | ---: | ---: | ---: | ---: | ---: |
| LST (°C) | Between instruments | 2.87 | 0.87 | 3.16 | 0.909 | 9.1 |
| | Same instrument | 2.87 | 0.47 | 5.96 | 0.973 | 2.7 |
| NDVI | Between instruments | 0.1989 | 0.0400 | 4.87 | 0.960 | 4.0 |
| | Same instrument | 0.1989 | 0.0184 | 10.75 | 0.991 | 0.9 |

Table S8: Spatial concordance between paired scenes, computed across neighbourhoods within each scene pair and then summarised as the median over pairs. Spearman $\rho$ asks whether the two acquisitions rank the neighbourhoods in the same order, which is what a spatial model depends on. Lin's concordance correlation coefficient additionally penalises departures from the identity line, so it falls when the instruments agree on the pattern but not on its offset or scale; the contrast between its absolute and anomaly values for LST is direct evidence that the anomaly removes a common offset. The standardised major axis slope isolates the scale component: a value of one means the instruments differ at most by an additive offset, which the anomaly removes, whereas a value away from one would indicate a gain difference that no additive correction can repair.

| | | | Absolute values | | | Anomalies | | |
| --- | --- | ---: | ---: | ---: | ---: | ---: | ---: | ---: |
| Variable | Comparison | Scene pairs | $\rho$ | CCC | SMA slope | $\rho$ | CCC | SMA slope |
| LST (°C) | Between instruments | 42 | 0.949 | 0.481 | 0.971 | 0.949 | 0.949 | 0.971 |
| | Same instrument | 62 | 0.981 | 0.981 | 0.995 | 0.981 | 0.984 | 0.995 |
| NDVI | Between instruments | 43 | 0.970 | 0.982 | 1.000 | 0.970 | 0.988 | 1.000 |
| | Same instrument | 63 | 0.987 | 0.993 | 0.987 | 0.987 | 0.994 | 0.987 |

Table S9: Directional bias and worst-case disagreement. The upper block reports the signed difference with the older instrument always taken as the reference, so the quantity reads as newer minus older; confidence intervals and $p$-values are computed over scene pairs rather than over neighbourhoods, since neighbourhoods within a scene pair share the same atmosphere and calibration and are not independent. Rows based on fewer than eight scene pairs are shown for completeness but carry no useful precision. The lower block gives Bland–Altman limits of agreement, which bracket about 95 per cent of the observed discrepancies, together with the slope of the absolute difference on the number of days separating the two acquisitions.

| *Directional bias between instruments (newer − older)* | | | | | |
| --- | --- | ---: | ---: | ---: | ---: |
| Variable | Direction | Scene pairs | Bias | 95% CI | $p$ |
| LST (°C) | L8 - L7 | 30 | -0.27 | [-1.90, 1.36] | 0.739 |
| | L9 - L8 | 8 | 0.58 | [-2.50, 3.66] | 0.671 |
| | L7 - L5[a] | 2 | 4.68 | [3.09, 6.28] | 0.017 |
| | L9 - L7[a] | 2 | 6.30 | [6.24, 6.36] | $<$0.001 |
| NDVI | L8 - L7 | 30 | 0.0210 | [0.0126, 0.0295] | $<$0.001 |
| | L9 - L8 | 8 | 0.0077 | [-0.0123, 0.0276] | 0.394 |
| | L9 - L7[a] | 3 | 0.1170 | [-0.4148, 0.6488] | 0.444 |
| | L7 - L5[a] | 2 | 0.0355 | [0.0196, 0.0513] | 0.022 |
| *Limits of agreement and dependence on the acquisition gap* | | | | | |
| Variable | Comparison | Median gap (d) | 95% limits of agreement | | Slope per day |
| | | | lower | upper | |
| LST (°C) | Between instruments | 8 | -9.50 | 7.52 | -0.037 |
| | Same instrument | 0 | -5.69 | 4.70 | 0.209 |
| NDVI | Between instruments | 8 | -0.1554 | 0.1693 | 0.00252 |
| | Same instrument | 0 | -0.0546 | 0.0517 | 0.00093 |

[a] Based on two or three scene pairs; no inference is drawn.

failure. Two range tests were applied. NDVI values outside $[-1, 1]$ were discarded as numerical noise, and LST values outside $[5, 70]\,^{\circ}\mathrm{C}$ as physically implausible for the climate of Santos. These bounds were chosen to lie outside the range of genuine surface temperature at this latitude while remaining tight enough to capture artefacts.

A threshold in the digital-number domain was additionally applied to the thermal band before rescaling, to reject fill and near-fill values that would otherwise rescale to absurd temperatures. It is obtained by inverting Equation (S3) at the lower physical bound using the coefficients of the scene under consideration,

$$\mathrm{DN}_{\min} = \frac{\mathrm{LST}_{\min} + 273.15 - b_{\mathrm{ST}}}{a_{\mathrm{ST}}}, \tag{S6}$$

where $a_{\mathrm{ST}}$ and $b_{\mathrm{ST}}$ are that scene’s multiplicative and additive surface-temperature coefficients. Deriving the threshold rather than hard-coding it ensures it remains correct for any scene reprocessed with non-standard factors.

**S1.5.9 Scene-level screening** Scenes were admitted only after passing, in order:

1. **Completeness**: all four required bands present.
2. **Scene cloud cover**: at least 10% of scene pixels surviving quality masking.
3. **Spatial overlap**: the scene footprint intersecting a sufficient fraction of the study area.
4. **Study-area validity**: at least 10% of pixels within the study area remaining valid *after* clipping. This is distinct from criterion 2, since a scene may be largely cloud-free overall while entirely obscured over the area of interest.

5. **Thermal band integrity**: the ratio of valid vegetation-index pixels to valid thermal pixels not exceeding five, identifying acquisitions whose thermal band is degraded relative to the optical bands.

6. **Absence of thermal saturation**: fewer than 1% of valid thermal pixels lying at either physical bound.

Every rejected scene and pixel was recorded in an audit table giving the reason for exclusion, aggregated by sensor and year, so that the influence of screening on the resulting series can be assessed.

**S1.5.10 Spatial processing** Both indices were computed in each scene's native projection, before any reprojection, so that no interpolation was performed on raw digital numbers across cloud boundaries or scene edges. The resulting rasters were then reprojected to SIRGAS 2000 / UTM zone 23S (EPSG:31983) by bilinear interpolation, appropriate for continuous quantities; quality masks, being categorical, were resampled by nearest neighbour where alignment was required.

Two geometries were derived from the neighbourhood polygon layer: the dissolved outer boundary, used to clip the rasters, and the individual polygons, used as zones. Clipping proceeded in two stages, a rectangular crop to the bounding box followed by masking against the polygon geometry, so that pixels outside the study area were set to missing rather than merely excluded from the extent.

**S1.5.11 Statistical aggregation** For each retained scene, summary statistics (mean, median, minimum, maximum, standard deviation and count of valid pixels) were extracted over the study area as a whole and separately within each zone. The valid pixel count serves both as a data-quality indicator and as the weight in temporal aggregation.

Multiple acquisitions frequently occur within one month, differing substantially in cloud contamination and therefore in the spatial support of their observations. Treating them as equally informative would let a scene contributing a few hundred clear pixels influence the monthly value as strongly as one contributing tens of thousands. Monthly composites were therefore computed as means weighted by valid pixel count,

$$\bar{x}_{\text{month}} = \frac{\sum_i x_i n_i}{\sum_i n_i}, \tag{S7}$$

excluding scenes with $n_i = 0$. Annual values apply Equation (S7) again to the monthly series.

Series were expanded onto a complete calendar grid, so that periods without any usable acquisition are represented explicitly as missing rather than being silently absent, a distinction that matters for time-series modelling, where an absent record and a zero carry different meanings.

The resulting structure of the series is shown in Figure S6. Its consequence for annual summaries is that years are not equally supported: seven of the sixteen rest on five months or fewer (Figure S7).

Where per-pixel composites were required, the same weighting was applied cell by cell, with the denominator accumulating only the weights of scenes providing a valid observation *at that particular cell*. Accumulating all weights irrespective of local validity would systematically bias downward every cell observed in only a subset of contributing scenes, precisely the cells affected by partial cloud cover.

Because the covariate is a contrast against the city-wide mean of the same acquisition, its interpretation rests on the spatial ordering of neighbourhoods being a stable property rather than a monthly accident. Ranking the neighbourhoods within each month, which removes the seasonal cycle shared by the whole city, shows that ordering persisting across the series (Figure S8); the resulting mean anomaly per neighbourhood is given in Figure S9.

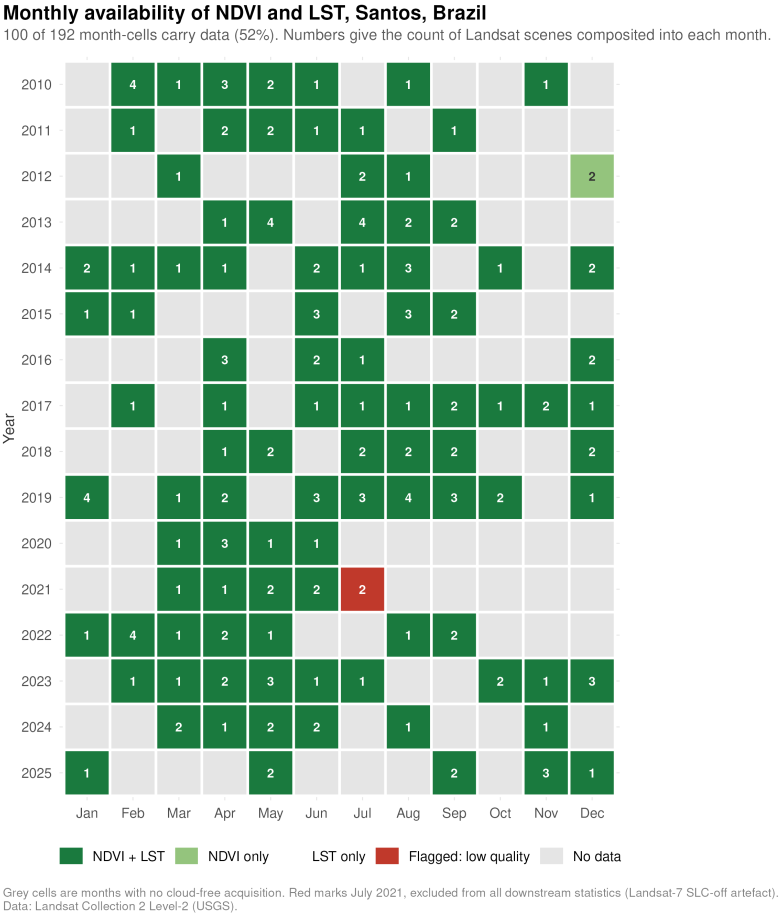

Figure S6: Monthly availability of NDVI and LST over the study period. Numbers give the count of scenes composited into each month; grey cells are months without a usable acquisition.

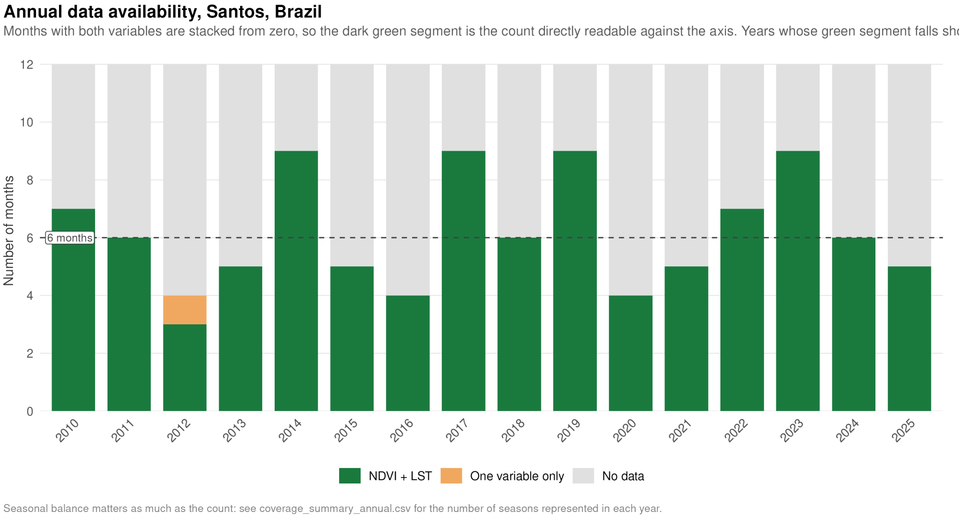

Figure S7: Composition of each year's twelve months. Months carrying both variables are stacked from zero, so the dark green segment gives the count directly.

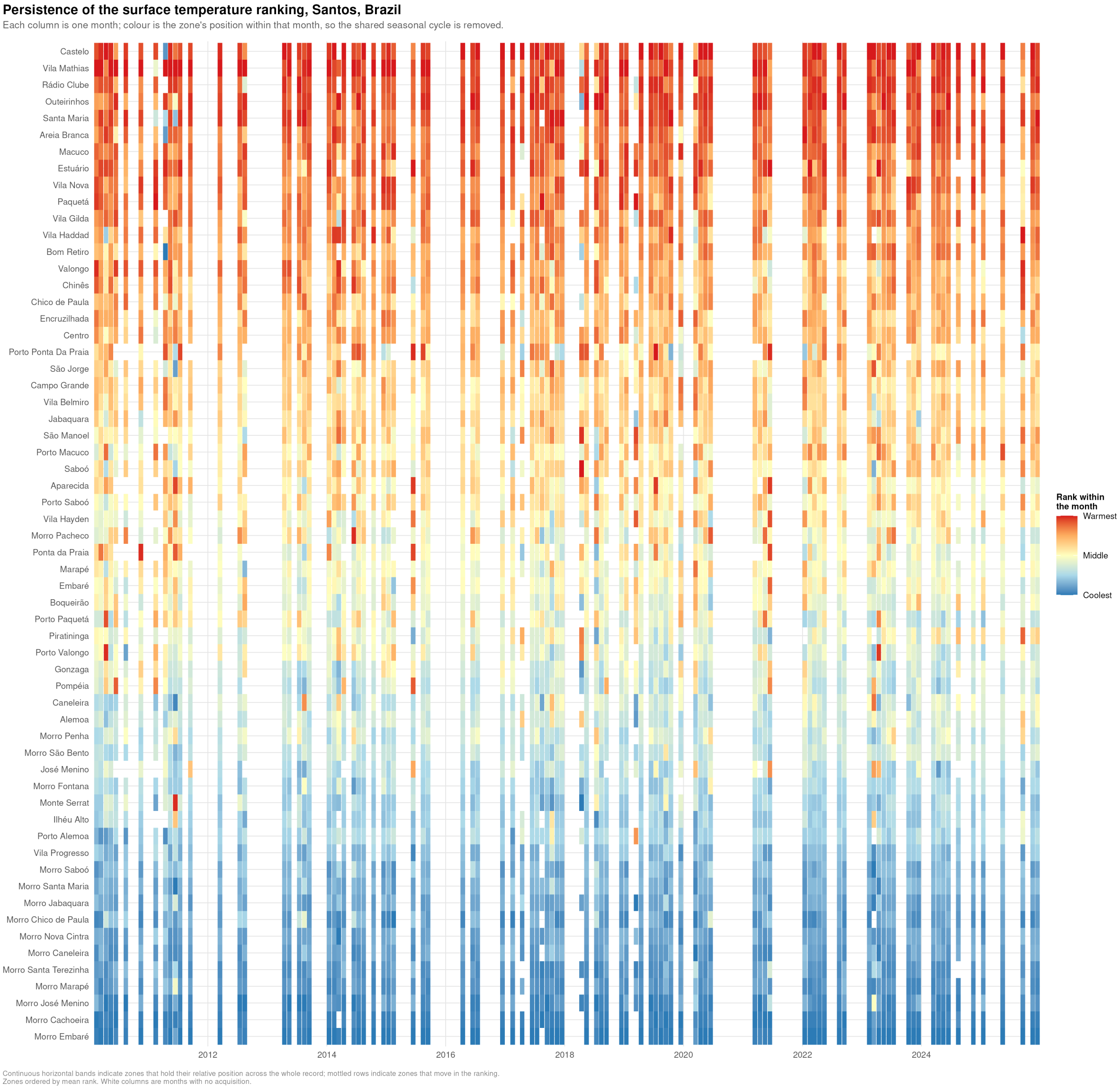

Figure S8: Position of each neighbourhood in the within-month surface temperature ranking. Continuous horizontal bands indicate neighbourhoods that retain their relative position throughout the record.

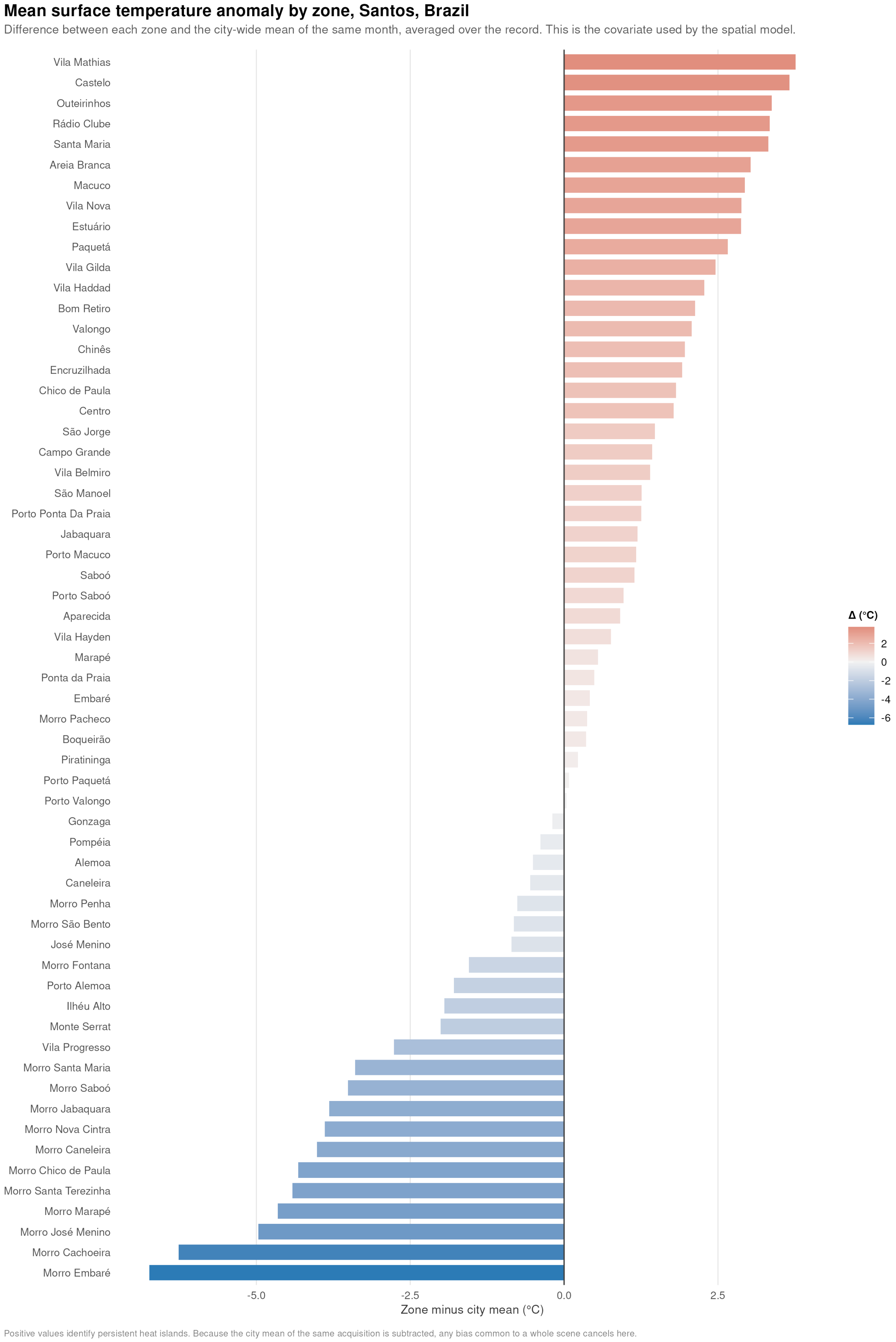

Figure S9: Mean surface temperature anomaly of each neighbourhood relative to the city-wide mean of the same acquisition, averaged over the record. This is the covariate as it enters the model.

##### S1.6 Satellite covariate preparation

Before entering the master table, the neighbourhood-month LST and NDVI series receive three treatments. First, one month identified as a sensor artefact is converted to missing, the resulting gap being left for the model's structured components rather than filled artificially. Second, each neighbourhood-month is labelled by the combination of satellites that generated that month's reading, documenting the mission transition as a known source of systematic bias. Third, an observational reliability weight is computed as the number of valid pixels in that month normalised by the maximum ever observed for that neighbourhood, expressing how complete the cloud-free coverage was. When neighbourhoods are merged, LST and NDVI are re-aggregated by a weighted average of area $\times$ valid pixel count, so that a small but well-observed neighbourhood and a large but partly clouded one contribute proportionally.

##### S1.7 Seasonality curve

Independently of the spatio-temporal model, a descriptive seasonal curve is built from the city-wide aggregated series. A complete calendar grid is created and months with no notification are explicitly filled with zero, rather than being absent, which would distort the seasonal average. The epidemiological month is defined by shifting the start of the year to September, so that month 1 coincides with the typical onset of the dengue season, and a cyclic generalized additive model smooths the month-by-month curve. This epidemiological-month index is the same one used by the cyclic seasonal term of the main model.

#### S2 Spatial covariates: structure before modelling

##### S2.1 Distribution of the socioeconomic indicators

Figures S10 to S12 show each census indicator as a map alongside the histogram of its distribution. They are presented for the administrative neighbourhoods as originally defined, that is, before the merging of areas without recorded population described in Section S1.2.

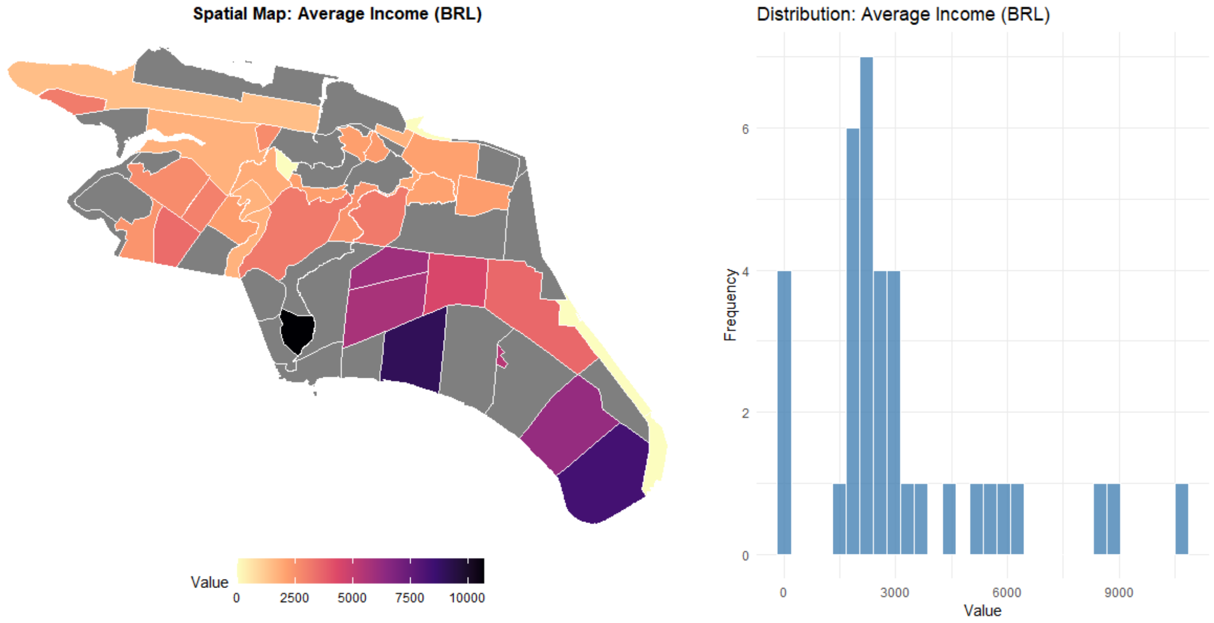

A Average Income

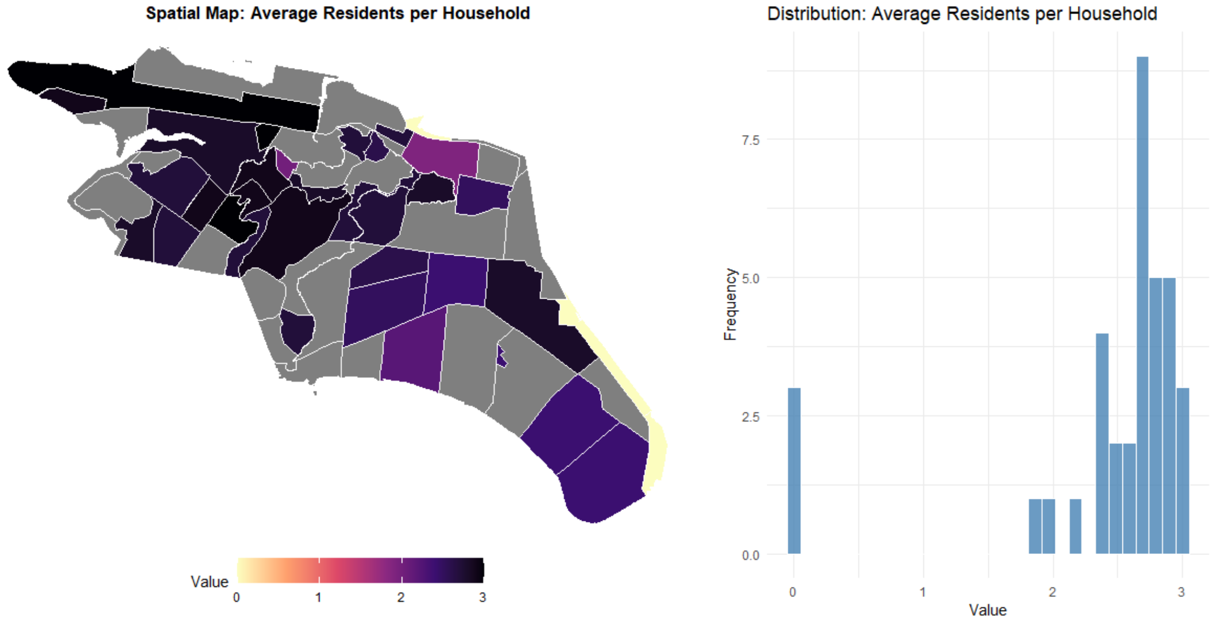

B Average Residents

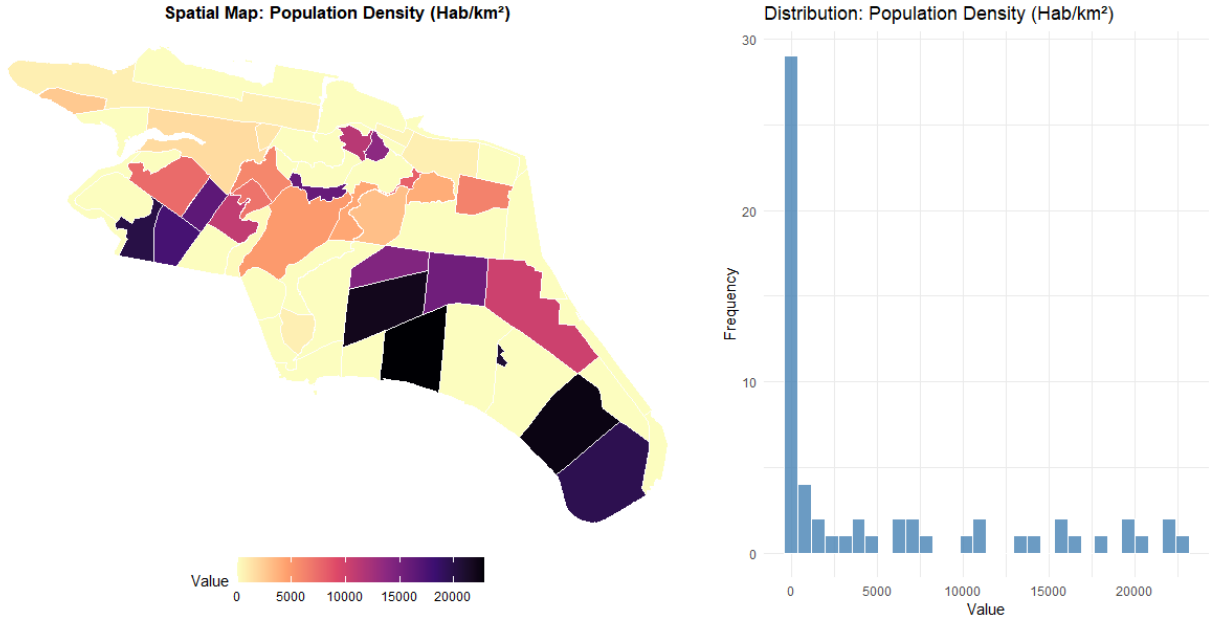

C Population Density

Figure S10: Socio-economic indicators (before the neighbours fusion): Average Income, Average Residents, and Population Density. For each variable, the right panel presents the histogram of the distribution, while the left panel displays the spatial map.

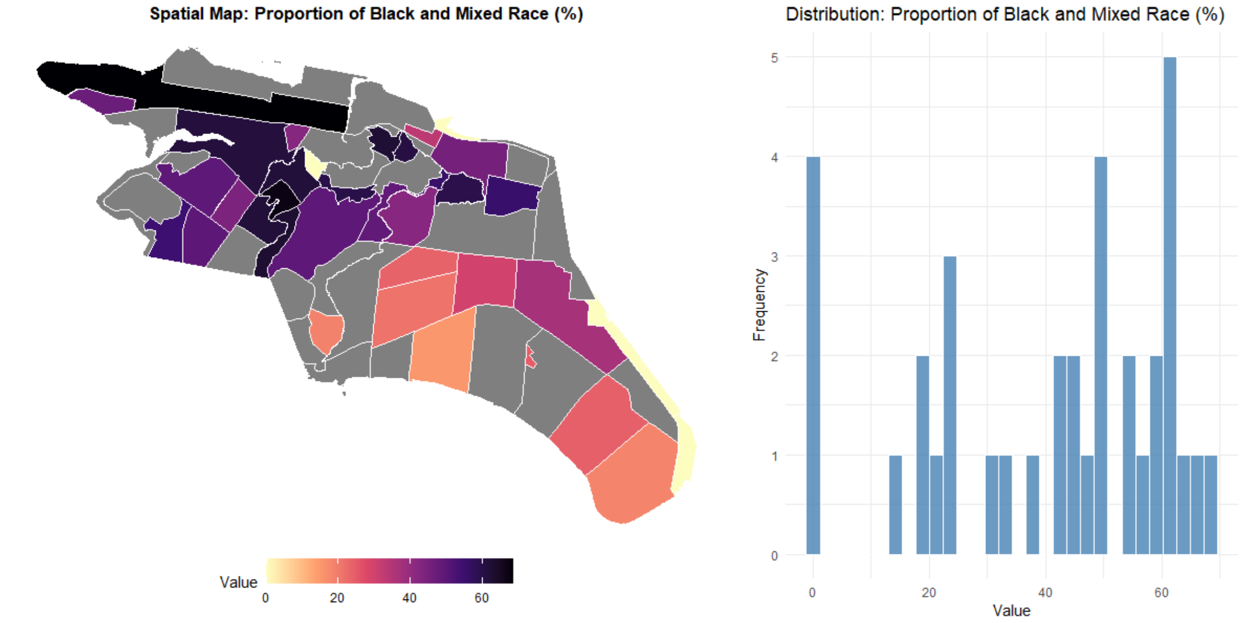

A Black and Mixed-Race Proportion

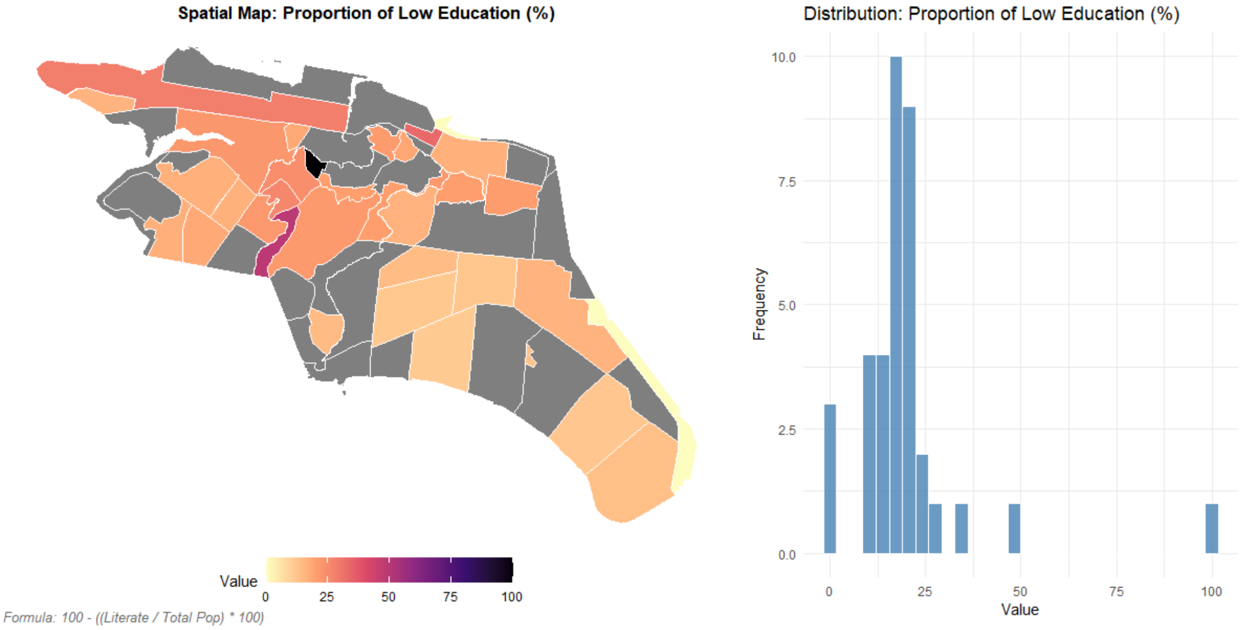

B Low Education Proportion

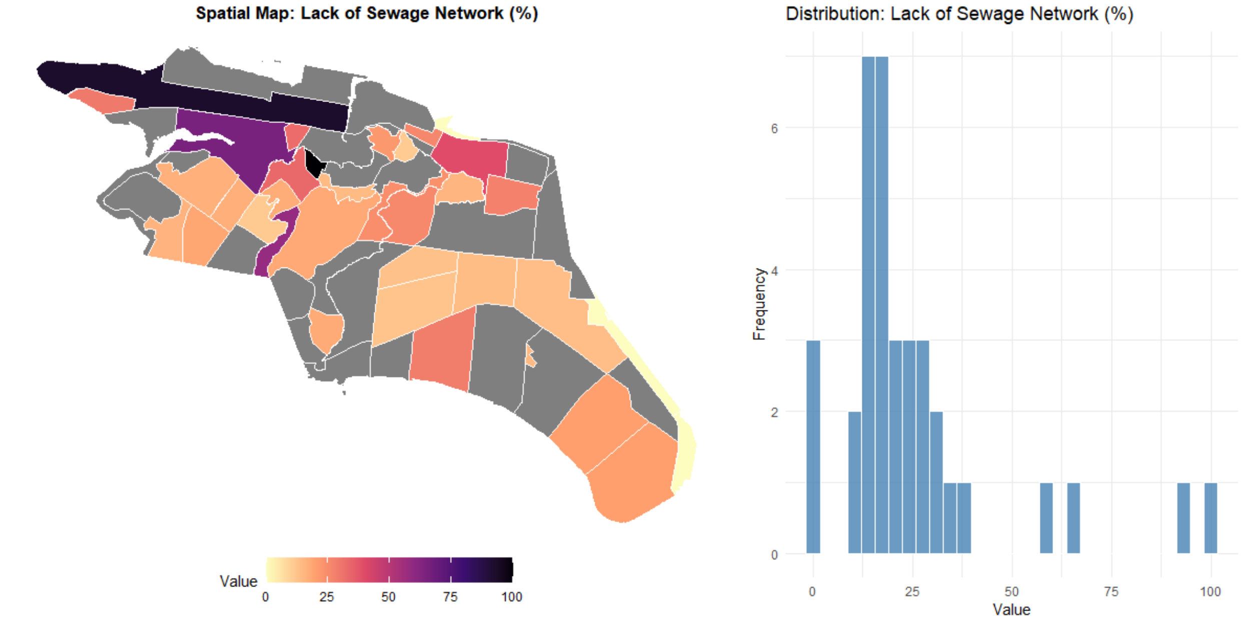

C No Sewage Access

Figure S11: Socio-economic indicators (before the neighbours fusion): Racial Demographics, Educational Attainment, and Sewage Access. For each variable, the right panel presents the histogram of the distribution, while the left panel displays the spatial map.

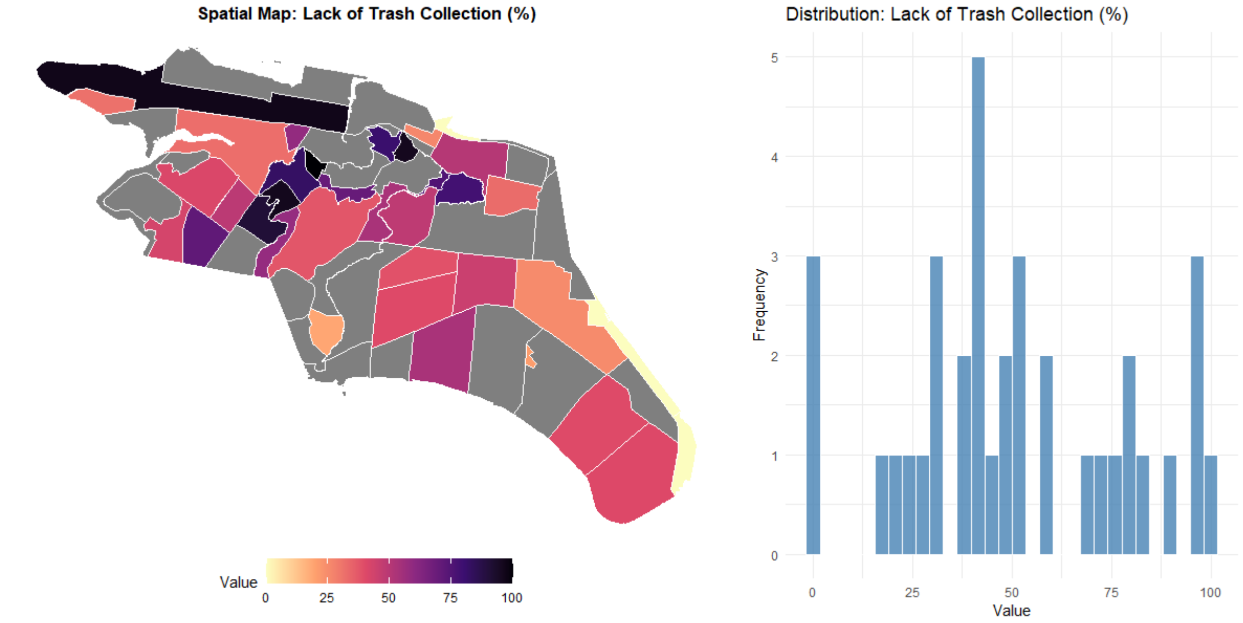

A No Trash Collection

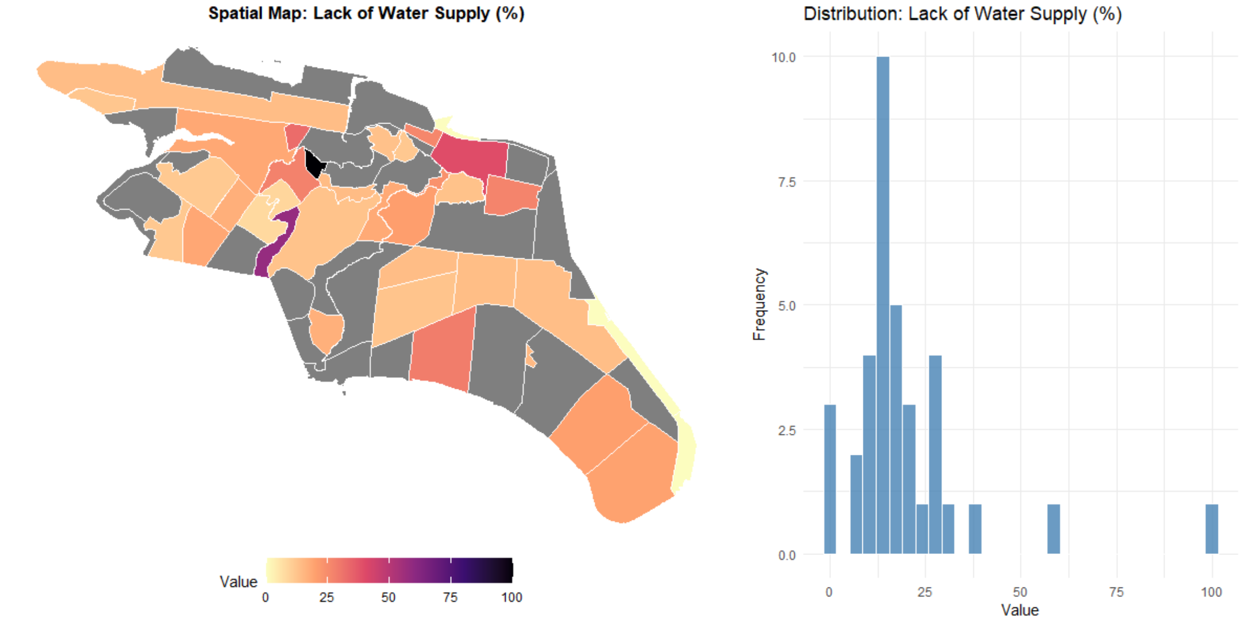

B No Piped Water

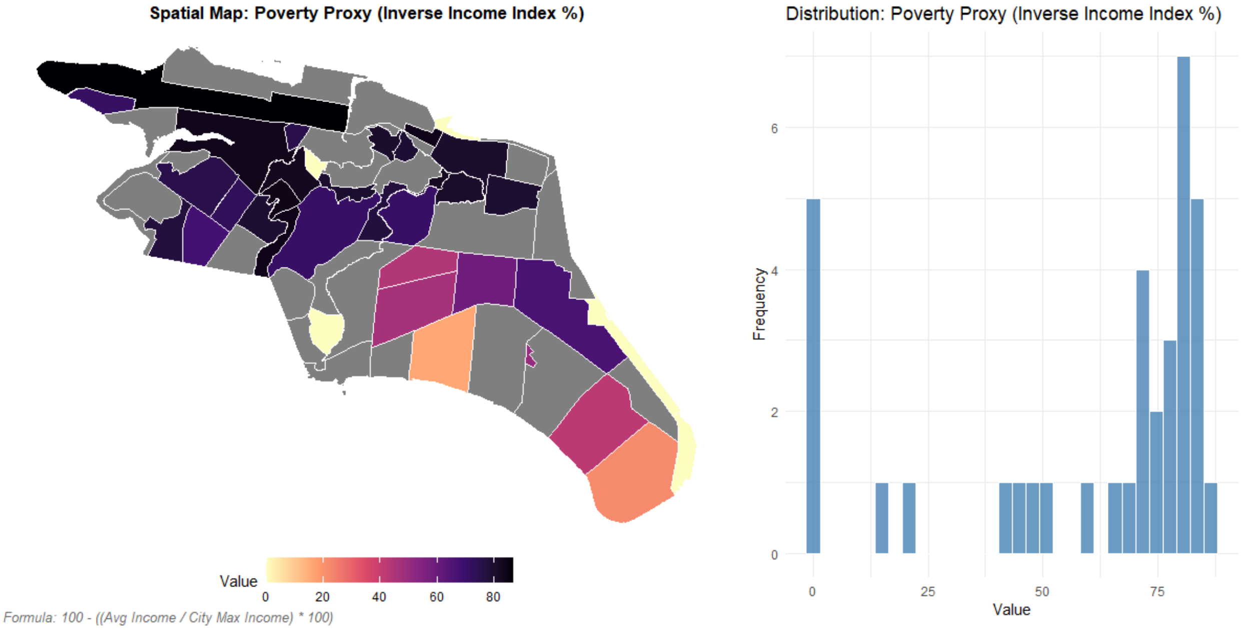

C Poverty Rate

Figure S12: Socio-economic indicators (before the neighbourhood fusion): Trash Collection, Piped Water Access, and Poverty Rates. For each variable, the right panel presents the histogram of the distribution, while the left panel displays the spatial map.

Two features of these distributions bear on everything that follows.

The first is that the indicators are not distributed at random over the city but share a common spatial organization. Mean income (Figure S10A) and the proportion of Black and mixed-race residents (Figure S11A) are close to spatial mirror images of one another, and the areas where income is lowest are broadly the same as those where low educational attainment (Figure S11B), household crowding (Figure S10B) and poverty (Figure S12C) are highest. This is the socioeconomic gradient referred to throughout the analysis, and it is the reason no single indicator can be interpreted as isolating its own mechanism: each of them indexes position along the same gradient in addition to whatever it measures directly.

The second is that the sanitation and service indicators are strongly skewed. Lack of piped water (Figure S12B), sewage connection (Figure S11C) and regular waste collection (Figure S12A) are close to zero across most of the city, with the deficit concentrated in a small number of areas. Coverage of these services is near-universal in Santos, and the corresponding covariates discriminate between a large group of well-served neighbourhoods and a small group of poorly served ones rather than describing a smooth gradient. Estimates for these terms are consequently supported by a limited number of neighbourhoods at the upper end of the distribution, which is worth keeping in view when reading their credible intervals.

Population density (Figure S10C) behaves differently from the rest. It is highest in the consolidated, well-serviced central and seafront areas, so it runs in the opposite direction to the deprivation indicators rather than alongside them. This is visible in the correlation structure below and is relevant to the negative association reported for density in the Discussion of the main text: in this city, density is a marker of formal urbanisation as much as of crowding.

Figure S13 displays the spatial distribution of the two satellite-derived anomalies used in‘ the present analysis, namely the NDVI anomaly and the LST anomaly, both calculated at the neighbourhood level. Each value was obtained by subtracting the city-wide long-term mean from the neighbourhood-level multi-year average, thus expressing how much greener or warmer a given area is relative to the city as a whole.

A clear and consistent inverse spatial pattern emerges from the two maps. Neighbourhoods with higher NDVI anomalies, typically those located in the urban periphery and in areas with more vegetation cover, tend to show negative LST anomalies, meaning they are cooler than the city average. Conversely, districts where impervious surfaces predominate present reduced NDVI values alongside positive LST anomalies, which indicates warmer conditions. This inverse relationship is in line with the established biophysical understanding that vegetation mitigates surface heating through shading and evapotranspiration, and it corroborates the negative correlation between the two indices reported in Section S2.2.

#### S2.2 Correlation structure

Pairwise associations among the ten candidate spatial covariates, eight census indicators and the two satellite-derived anomalies, were computed across neighbourhoods using both the Pearson coefficient $\rho^{\mathrm{P}}$, which measures linear association, and the Spearman coefficient $\rho^{\mathrm{S}}$, which measures any monotone association and is insensitive to the skew documented above. The full matrices are shown in Figure S14; Table S10 lists the pairs that reach the screening threshold.

Of the 45 distinct pairs, 22 attain $|\rho| \geq 0.4$ under at least one coefficient. Four groupings account for most of them.

**S2.2.1 The socioeconomic core.** Mean income, the proportion of Black and mixed-race residents and illiteracy form a near-collinear triad. Income and racial composition correlate at $-0.92$ (Pearson) and

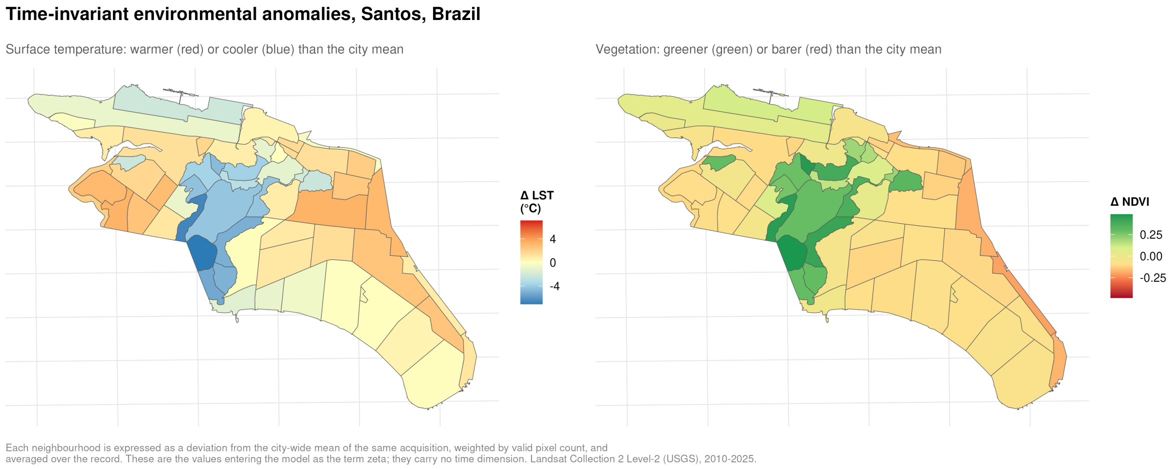

Figure S13: Spatial anomalies of NDVI and LST across neighbourhoods.

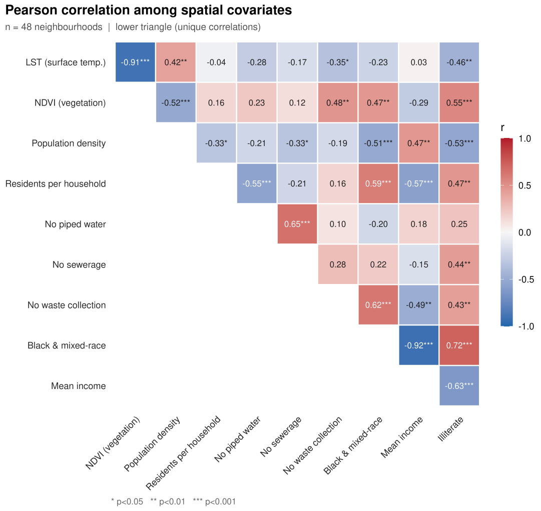

A Pearson Correlation Matrix

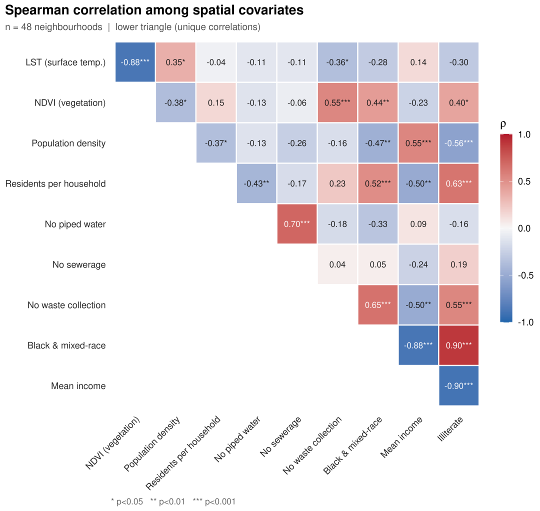

B Spearman Correlation Matrix

Figure S14: Correlation matrices of the analyzed socio-economic variables. The left panel shows the Pearson correlation coefficients, assuming linear relationships, while the right panel displays the Spearman rank correlation coefficients, capturing monotonic relationships.

$-0.88$ (Spearman). Income and illiteracy correlate at $-0.63$ and $-0.90$. Racial composition and illiteracy correlate at $+0.72$ and $+0.90$. The screening rule admits at most one of the three into a specification.

**S2.2.2 The satellite pair.** Land surface temperature and NDVI correlate at $-0.91$ (Pearson) and $-0.88$ (Spearman), which is the expected consequence of evaporative cooling by vegetation. This is the formal reason the environmental term is written generically as $\zeta_i$ in Equation (2) and why no specification contains both indices: they are excluded from co-occurrence by the same rule that separates the socioeconomic triad, not by a separate decision.

**S2.2.3 The sanitation pair.** Absence of piped water and absence of a sewage connection correlate at $+0.65$ and $+0.70$. Neighbourhoods lacking one service generally lack the other, which is unsurprising given that both are delivered by the same infrastructure programmes. The two are therefore not entered together.

**S2.2.4 Cross-domain associations.** Several pairs cross the environmental and socioeconomic domains. NDVI correlates with illiteracy at $+0.55$ (Pearson), with absence of waste collection at $+0.48$ and $+0.55$, and with the proportion of Black and mixed-race residents at $+0.47$ and $+0.44$; population density correlates with income at $+0.47$ and $+0.55$. These fall below the magnitudes of the groupings above but are large enough that the environmental and socioeconomic terms in the same model are not independent of one another. The consequence is that the environmental coefficient is conditional on whichever socioeconomic covariates accompany it, and describes the residual environmental contrast rather than a total association.

Three pairs reach the threshold under one coefficient but not the other, and all three do so under Pearson alone: NDVI with population density ($-0.52$ against $-0.38$), absence of sewage connection with illiteracy ($+0.44$ against $+0.19$), and land surface temperature with illiteracy and with population density. The discrepancy arises where a few extreme neighbourhoods drive the linear coefficient without displacing the rank ordering. Because the screening rule requires both coefficients to fall below 0.4, these pairs are excluded from co-occurrence on the strength of the Pearson value alone. This is the conservative direction, and it was preferred to the alternative of trusting either coefficient in isolation.

#### S2.3 Variance inflation

Pairwise correlation is a necessary but not a sufficient diagnostic: a covariate can be weakly correlated with every other one individually while still being closely predicted by them jointly. The variance inflation factor addresses this by regressing each covariate on all the others,

$$\mathrm{VIF}_k = \frac{1}{1 - R_k^2}, \tag{S8}$$

where $R_k^2$ is the coefficient of determination of that regression. The quantity is the factor by which the variance of $\hat{\beta}_k$ is inflated relative to a hypothetical design in which the covariates were orthogonal.

Values are shown in Figure S15 and listed in Table S11. They were computed with all ten covariates entered simultaneously, a configuration that no fitted model uses. The purpose of the calculation is diagnostic: it characterises the candidate pool and demonstrates what the screening rule prevents, rather than describing any of the twelve specifications.

The result is clear. Four covariates exceed the conventional threshold of ten at which collinearity is regarded as severe, and a fifth exceeds five. The four are precisely the members of the two groupings

Table S10: Pairs of spatial covariates reaching $|\rho| \geq 0.4$ under at least one coefficient, ordered by the larger of the two magnitudes. These are the pairs excluded from joint inclusion by the screening rule of Equation (3). The final column records whether the threshold is reached under both coefficients or under only one; the rule excludes a pair if either does. Correlations are computed across neighbourhoods ($n = 47$–$48$, varying with missingness in the census indicators). Significance: $^{*}p < 0.05$, $^{**}p < 0.01$, $^{***}p < 0.001$, unadjusted.

| Covariate 1 | Covariate 2 | $\rho^{P}$ | $\rho^{S}$ | Threshold reached |
| --- | --- | ---: | ---: | --- |
| *Socioeconomic core* | | | | |
| Black & mixed-race | Mean income | $-0.92^{***}$ | $-0.88^{***}$ | both |
| Black & mixed-race | Illiterate | $+0.72^{***}$ | $+0.90^{***}$ | both |
| Mean income | Illiterate | $-0.63^{***}$ | $-0.90^{***}$ | both |
| *Satellite pair* | | | | |
| LST | NDVI | $-0.91^{***}$ | $-0.88^{***}$ | both |
| *Sanitation pair* | | | | |
| No piped water | No sewerage | $+0.65^{***}$ | $+0.70^{***}$ | both |
| *Household composition and deprivation* | | | | |
| Residents per household | Black & mixed-race | $+0.59^{***}$ | $+0.52^{***}$ | both |
| Residents per household | Mean income | $-0.57^{***}$ | $-0.50^{***}$ | both |
| Residents per household | No piped water | $-0.55^{***}$ | $-0.43^{**}$ | both |
| Residents per household | Illiterate | $+0.47^{***}$ | $+0.63^{***}$ | both |
| No waste collection | Black & mixed-race | $+0.62^{***}$ | $+0.65^{***}$ | both |
| No waste collection | Mean income | $-0.49^{***}$ | $-0.50^{***}$ | both |
| No waste collection | Illiterate | $+0.43^{**}$ | $+0.55^{***}$ | both |
| *Population density* | | | | |
| Population density | Illiterate | $-0.53^{***}$ | $-0.56^{***}$ | both |
| Population density | Black & mixed-race | $-0.51^{***}$ | $-0.47^{**}$ | both |
| Population density | Mean income | $+0.47^{**}$ | $+0.55^{***}$ | both |
| *Environmental with socioeconomic* | | | | |
| NDVI | Illiterate | $+0.55^{***}$ | $+0.40^{**}$ | both |
| NDVI | No waste collection | $+0.48^{***}$ | $+0.55^{***}$ | both |
| NDVI | Black & mixed-race | $+0.47^{**}$ | $+0.44^{**}$ | both |
| NDVI | Population density | $-0.52^{***}$ | $-0.38^{**}$ | Pearson only |
| LST | Illiterate | $-0.46^{**}$ | $-0.30^{*}$ | Pearson only |
| LST | Population density | $+0.42^{**}$ | $+0.35^{*}$ | Pearson only |
| No sewerage | Illiterate | $+0.44^{**}$ | $+0.19$ | Pearson only |

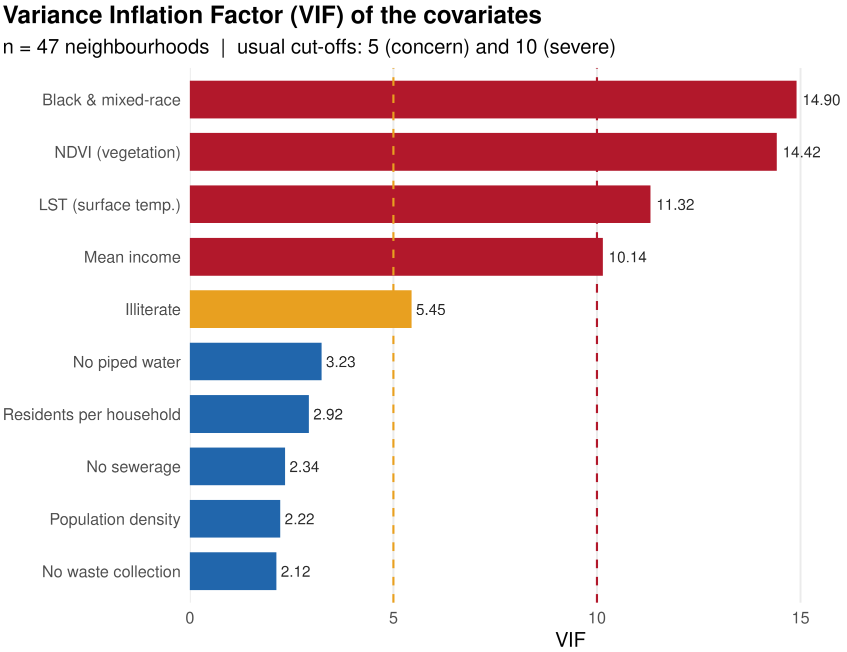

Figure S15: Variance Inflation Factor (VIF) values for the selected variables, assessing the severity of multicollinearity in the regression model.

identified above: the proportion of Black and mixed-race residents (14.90), NDVI (14.42), land surface temperature (11.32) and mean income (10.14). A model containing all ten covariates would therefore estimate the coefficients of these four with standard errors roughly three to four times larger than under an orthogonal design, and their point estimates would be correspondingly unstable with respect to small perturbations of the data or of the covariate set.

The remaining six covariates fall between 2.12 and 5.45, and would present no difficulty even in the unrestricted design. Under the screening rule, which admits at most one member of each collinear grouping, every fitted specification has all variance inflation factors below the conventional threshold of concern.

This exercise also supplies the justification for the value of the threshold itself. A rule set at 0.7 or 0.8, which is common practice and would be adequate to avoid numerically unstable estimation, would still admit pairs such as NDVI with illiteracy or absence of waste collection with racial composition. Those pairs would not break the fit, but they would make the between-model variation reported in Table 6 uninterpretable, since a coefficient could then shift between specifications either because the covariate set changed or because two near-equivalent covariates were exchanging a shared signal. The stricter threshold of 0.4 was adopted because the design of this study rests on comparing estimates across specifications, and that comparison requires the coefficients within each specification to be separately identifiable.

#### S2.4 Principal components

The socioeconomic covariates are strongly correlated with one another, and the combinations in which they can appear in a model are consequently constrained: several pairs cannot be fitted together without variance inflation, and the correlation between mean household income and the proportion of Black and mixed-race residents is close to $-1$ at this spatial scale. A principal component analysis was carried out to characterise this correlation structure independently of the epidemiological model, and the results serve two purposes here: they provide a compact description of the socioeconomic gradient in the study area, and they allow the model to be refitted with the gradient represented by two orthogonal axes instead of by

Table S11: Variance inflation factors with all ten candidate spatial covariates entered simultaneously ($n = 47$ neighbourhoods). This configuration is diagnostic and is not used by any fitted model: the screening rule of Equation (3) admits at most one member of each collinear grouping, and every specification in Table 2 has all factors below five. Conventional interpretation: values above 5 indicate moderate collinearity and values above 10 severe collinearity.

| Covariate | VIF | Collinear grouping |
|---|---:|---|
| Black & mixed-race | 14.90 | Socioeconomic core |
| NDVI | 14.42 | Satellite pair |
| LST (surface temperature) | 11.32 | Satellite pair |
| Mean income | 10.14 | Socioeconomic core |
| Illiterate | 5.45 | Socioeconomic core |
| No piped water | 3.23 | Sanitation pair |
| Residents per household | 2.92 | — |
| No sewerage | 2.34 | Sanitation pair |
| Population density | 2.22 | — |
| No waste collection | 2.12 | — |

named variables.

Two components had eigenvalues above one, together accounting for 69.6% of the total variance; three were required to reach 80% (Table S12). The scree plot in panel (a) of Figure S16 shows this: the first two components account for most of the variance and the profile flattens thereafter, with components three through six each contributing between 4.6 and 11.2%.

Table S12: Variance captured by the principal components of the standardised socioeconomic block, computed at area level (one observation per area).

| Component | Eigenvalue | Variance (%) | Cumulative (%) |
|---|---:|---:|---:|
| PC1 | 3.80 | 47.5 | 47.5 |
| PC2 | 1.77 | 22.1 | 69.6 |
| PC3 | 0.89 | 11.2 | 80.7 |
| PC4 | 0.54 | 6.7 | 87.5 |
| PC5 | 0.43 | 5.4 | 92.8 |
| PC6 | 0.37 | 4.6 | 97.4 |
| PC7 | 0.16 | 2.0 | 99.4 |
| PC8 | 0.05 | 0.6 | 100.0 |

The two leading components admit reasonably clear readings (Table S13 and panel (b) of Figure S16). PC1 loads positively on mean household income and population density, and negatively on the proportion of Black and mixed-race residents, illiteracy, residents per household and absence of waste collection. This is a general affluence axis: it contrasts wealthier, denser and better-served areas against poorer, less literate and less well served ones. PC2 loads most heavily and negatively on absence of piped water and absence of a sewage connection, with a smaller positive contribution from residents per household and a small negative one from illiteracy. It is therefore dominated by the sanitation indicators, which are comparatively weakly represented in PC1.

The distinction between the two axes matters, and it is not simply that one component is “wealth” and the other “sanitation”. An area can score high on PC1 without having an unusual sanitation profile, and vice versa; the two axes are orthogonal by construction, so a model containing both is able to attribute incidence to the affluence gradient and to the sanitation gradient separately. Among the named covariates, the sanitation indicators are only weakly correlated with income ($r = 0.176$ for absence of piped water and $r = -0.152$ for absence of a sewage connection), so they can enter the same model, as in M5, M7, M9, and M10. The pair that the screening rule excludes is income and absence of waste collection ($r = -0.489$).

The biplot in panel (c) of Figure S16 shows how the neighbourhoods distribute along the two axes. The separation is not complete, the study area does not contain two distinct populations of neighbourhoods, but there is a clear tendency for areas with a high PC1 score to cluster together, and the sanitation contrast runs partly across that clustering rather than replacing it. The intermediate areas where the two components disagree are, in our reading, the ones that make the modelling choice consequential: they are well served by one indicator of deprivation and poorly by the other.

These descriptions are readings, not identifications. A component is a linear combination chosen to maximise variance, not to correspond to a construct, and the labels above are our interpretation of the loading pattern. What the analysis establishes is the correlation structure, not the meaning of the axes.

Table S13: Loadings of the two leading principal components. The sign of a component is arbitrary; only the contrast between positive and negative loadings within a component is meaningful.

| Covariate | PC1 | PC2 |
| --- | ---: | ---: |
| Mean household income | +0.455 | −0.092 |
| Population density | +0.332 | +0.177 |
| No piped water | +0.069 | −0.680 |
| No sewage connection | −0.167 | −0.555 |
| No waste collection | −0.322 | +0.087 |
| Residents per household | −0.363 | +0.318 |
| Illiteracy | −0.422 | −0.276 |
| Black/mixed-race residents | −0.487 | +0.073 |

**S2.4.1 A model built on components** Replacing the socioeconomic covariates of the reference specification (M1) with the two leading components lowered the DIC by 34.4 units and the WAIC by 36.1 (Table S14). Both components were associated with relative risks below one: 0.854 (0.827–0.880) for PC1 and 0.768 (0.731–0.807) for PC2. Given the loading patterns, both signs are in the direction that would be expected if greater affluence and better sanitation coverage were associated with lower incidence.

The PC2 result is of some interest. Because PC2 is essentially a sanitation axis, its two largest loadings are the two sanitation indicators, both with the same signm, a protective association with this component corresponds to the same finding as the reported sanitation coefficients in the main experiment. The estimates are not directly comparable, but the two analyses agree on the direction and, in a loose sense, on the magnitude of the effect. That the sanitation association survives the substitution of a composite for the two named indicators is a further indication that it is not an artefact of the particular parametrisation adopted.

Table S14: Fit of three treatments of the socioeconomic block, applied to the reference specification. All three are fitted to the same 5 616 observations. $\Delta$ values are relative to the selected-variable specification; negative values favour the alternative.

| Socioeconomic block | DIC | WAIC | $\Delta$DIC | $\Delta$WAIC |
| --- | ---: | ---: | ---: | ---: |
| None | 13 345.0 | 13 355.2 | +51.4 | +55.6 |
| Selected variables (as reported) | 13 293.6 | 13 299.6 | 0 | 0 |
| Two principal components | 13 259.2 | 13 263.5 | −34.4 | −36.1 |

The other coefficients were largely unaffected by the substitution. The susceptibility index moved from 2.719 to 2.669, mosquito abundance from 1.218 to 1.191 and minimum temperature from 1.200 to 1.230. Land surface temperature moved somewhat more, from 1.126 (1.052–1.204) to 1.245 (1.165–1.329), which is consistent with the socioeconomic and environmental gradients being partially aligned in space, so that how the former is parametrised affects how much of the shared variation gets attributed to the latter.

We did not adopt the component-based specification. The gain in fit is real but modest, and it is obtained at the cost of replacing coefficients for named exposures with coefficients for composite axes. A relative risk of 0.854 for PC1 cannot be translated into a statement about any intervention, whereas a relative risk for absence of a sewage connection can, at least in principle. We report the analysis because it documents that the reported treatment of collinearity is not the only defensible one, and because the component structure characterises the socioeconomic gradient in a way the individual coefficients do not.

#### S2.5 Summary

The candidate covariates fall into a small number of groupings within which the members are close to interchangeable, and a residual set that is largely independent. Three groupings are identified: a socioeconomic core comprising income, racial composition and illiteracy; a satellite pair comprising land surface temperature and NDVI; and a sanitation pair comprising absence of piped water and of a sewage connection. The screening rule admits at most one member of each. What the twelve specifications explore is therefore, in part, the choice of which member of each grouping to use.

### S3 Model-selection experiment: design

#### S3.1 Candidate specifications

Each candidate model was defined by a combination of socioeconomic and environmental covariates. Twelve combinations were pre-specified, drawn from a pool of eight socioeconomic candidates plus at most one environmental covariate (LST or NDVI, mutually exclusive within a model; some combinations included neither). Combinations were constructed so that covariates entering the same model were not substantially collinear, requiring pairwise $|r_{\text{Pearson}}| < 0.4$ and $|\rho_{\text{Spearman}}| < 0.4$.

All other structural choices were held fixed across candidates: the Knorr-Held Type II space–time interaction, the population offset, the cyclic seasonal term, the linear one-month air-temperature lag, the linear three-month mosquito and, where an environmental covariate was included, the same area-collapsed spatial-anomaly construction of Section S1.5.

For each candidate, the entire pipeline was executed independently, with results stored separately.

#### S3.2 Composite score

Twelve metrics were collected per model: DIC, WAIC, the CPO-based log-score, the likelihood-ratio pseudo-$R^2$ of Magee and the Bayesian $R^2$ of Gelman et al., mean absolute error and root mean squared error from cross-validation, empirical coverage of the 95% posterior predictive interval, the Spearman correlation between observed and predicted counts, the area under the ROC curve for detecting high-incidence months, and the corresponding hit and false-alarm rates.

Each metric was min–max normalised across candidates, with the sign reversed beforehand for metrics where smaller is better (DIC, WAIC, log-score, MAE, RMSE, false-alarm rate), so that after normalisation higher is always better. Predictive-interval coverage was first transformed to the negative absolute deviation from its nominal 95% target, so that coverage closest to nominal scores highest. The composite score is the mean of the available normalised metrics.

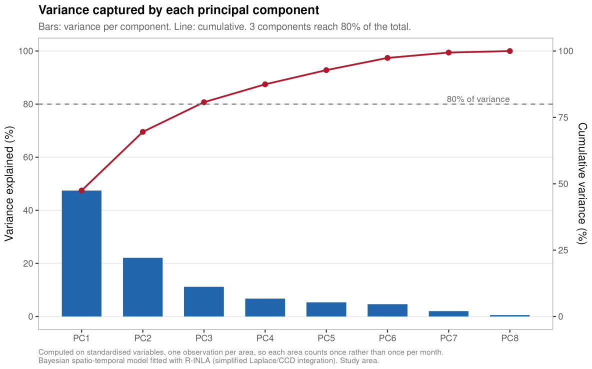

(a) Scree plot.

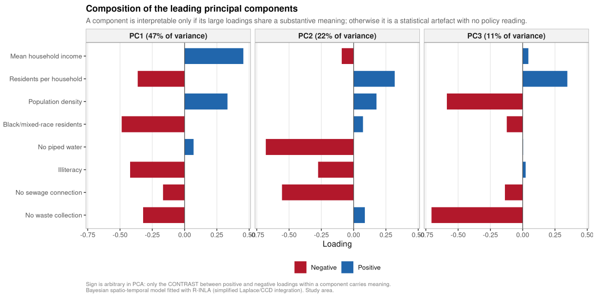

(b) Loadings of the two leading components.

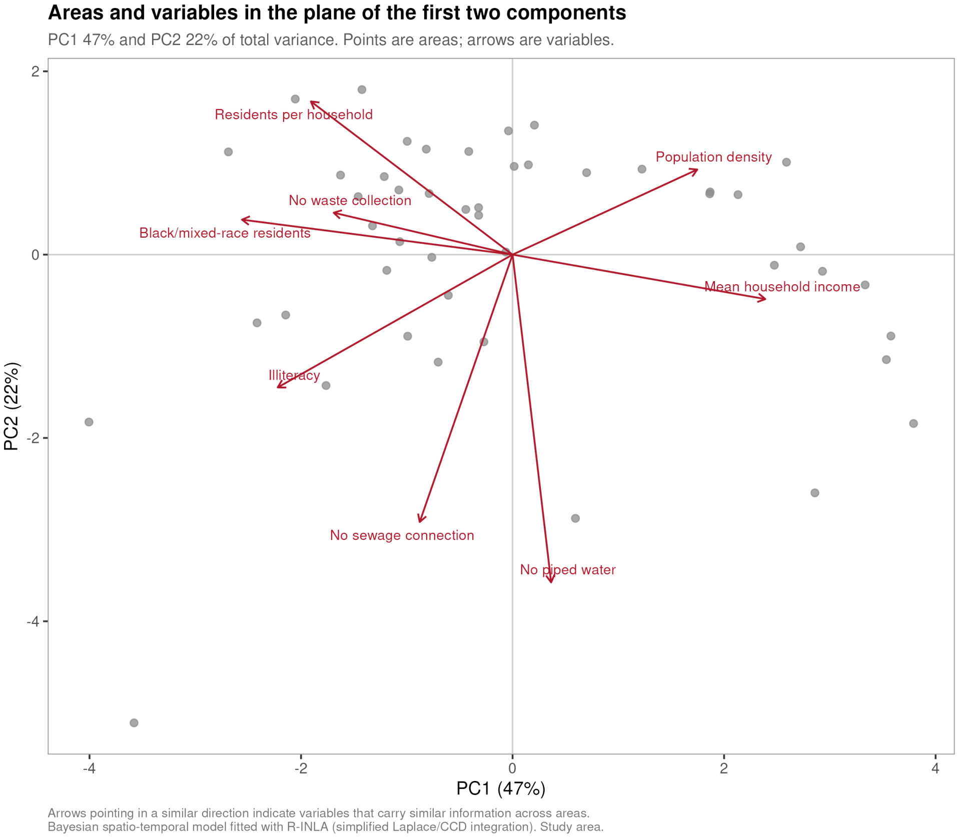

(c) Biplot of the neighbourhoods on PC1 and PC2.

Figure S16: Principal component analysis of the standardised socioeconomic block, computed at area level. Panel (a) shows the variance captured by each component, with the flattening of the profile after the second component motivating the two-axis representation. Panel (b) gives the loadings: higher PC1 scores indicate more affluent areas, and higher PC2 scores indicate better sanitation. PC1 and PC2 together account for 69.6% of the variance. Panel (c) shows how neighbourhoods distribute along the two axes; the areas where the two components disagree are discussed in the text. The sign of a component is arbitrary, so only the contrast between positive and negative loadings within a component carries meaning.

##### S3.3 Leave-one-out comparison

As a complementary and statistically principled comparison, the expected log predictive density under leave-one-out cross-validation (LOOCV) was computed directly from each model's Conditional Predictive Ordinates, $\mathrm{elpd}_{\mathrm{loo}} = \sum_i \log \mathrm{CPO}_i$, exploiting the fact that R-INLA's CPO already corresponds to the exact leave-one-out predictive density for each observation, so no importance-sampling approximation is required.

Because candidates including the lagged susceptibility index lose additional initial months relative to those without it, the comparison was restricted to observations with valid CPO common to *all* candidates, matched by a stable area×time key. The standard error of the elpd difference between each model and the best-performing one was computed from paired, observation-level differences in log-CPO. Models within two such standard errors of the best were treated as statistically indistinguishable from it; among tied models, preference was given to the more parsimonious and more readily interpretable specification, consistent with the interpretive rather than purely predictive aim of the analysis. Agreement between this ranking and the composite-score ranking was summarised by their Spearman rank correlation.

#### S4 Model-selection experiment: results

##### S4.1 Complete ranking of the candidate specifications

Twelve specifications were fitted under an identical structure, differing only in the covariates that are listed. All twelve shares the space–time interaction (Knorr-Held type II), the population offset, the cyclic seasonal term, the susceptibility index at a fixed two-month lag, mosquito abundance at a three-month lag, and minimum temperature at a one-month lag; none contains a latent autoregressive term or a year effect. The two highest-ranked are described in the main text; the rest are reported here.

Tables S15 and S16 give the complete ranking, with every metric computed for the model. They are separated for width only: the first carries the likelihood-based criteria and the in-sample fit, the second the predictive and discrimination metrics. The composite score is repeated in both so that either can be read on its own.

Table S15: Complete ranking of the twelve candidate specifications: likelihood-based criteria and in-sample fit. Lower is better for WAIC, DIC and the log-score; higher is better for the two $R^2$ measures. The log-score is the negative sum of the log conditional predictive ordinates, so it is a leave-one-out quantity despite appearing among the in-sample columns. Coverage is of the 95% posterior predictive interval.

| Rank | Model | Covariates | WAIC | DIC | Log-score | $R^2$ (LR) | $R^2$ (Bayes) | Coverage (%) | Score |
|---|---|---|---|---|---|---|---|---|---|
| 1 | M2 | Pop. density, Residents/hh, No sewage, No waste | 13 271.1 | 13 267.3 | 6 638.4 | 0.486 | 0.779 | 96.1 | 0.769 |
| 2 | M10 | NDVI, No sewage, Income | 13 280.9 | 13 276.0 | 6 642.9 | 0.484 | 0.777 | 96.0 | 0.662 |
| 3 | M6 | LST, No sewage, Black/mixed-race | 13 292.1 | 13 286.8 | 6 648.6 | 0.483 | 0.780 | 96.0 | 0.603 |
| 4 | M9 | NDVI, No piped water, Income | 13 281.5 | 13 274.7 | 6 644.1 | 0.485 | 0.788 | 96.1 | 0.590 |
| 5 | M11 | Pop. density, No piped water, No waste | 13 294.4 | 13 289.1 | 6 651.0 | 0.485 | 0.783 | 96.0 | 0.553 |
| 6 | M7 | LST, No sewage, Income | 13 289.8 | 13 285.0 | 6 647.4 | 0.483 | 0.778 | 96.1 | 0.546 |
| 7 | M4 | LST, No piped water, Black/mixed-race | 13 295.6 | 13 288.7 | 6 651.3 | 0.484 | 0.787 | 96.0 | 0.537 |
| 8 | M8 | NDVI, Residents/hh, No sewage | 13 298.2 | 13 292.2 | 6 651.6 | 0.483 | 0.782 | 96.0 | 0.510 |
| 9 | M1 | LST, Residents/hh, No sewage, No waste | 13 299.5 | 13 293.4 | 6 652.4 | 0.483 | 0.782 | 96.0 | 0.505 |
| 10 | M5 | LST, No piped water, Income | 13 295.4 | 13 288.7 | 6 651.3 | 0.484 | 0.788 | 96.1 | 0.464 |
| 11 | M12 | No piped water, Illiteracy | 13 329.0 | 13 323.2 | 6 667.8 | 0.481 | 0.786 | 96.0 | 0.327 |
| 12 | M3 | LST, No piped water, No waste | 13 340.4 | 13 330.7 | 6 673.8 | 0.480 | 0.796 | 95.9 | 0.289 |

Table S16: Complete ranking of the twelve candidate specifications: predictive accuracy and discrimination, under leave-one-year-out validation. Lower is better for MAE, RMSE and the false-alarm rate; higher is better for the Spearman correlation, the area under the ROC curve and the hit rate. Hit and false-alarm rates are computed against the 75th percentile of observed counts.

| Rank | Model | MAE | RMSE | Spearman | AUC | Hit Rate (%) | False alarm (%) | Score |
| --- | --- | --- | --- | --- | --- | --- | --- | --- |
| 1 | M2 | 4.10 | 15.01 | 0.593 | 0.884 | 80.9 | 20.0 | 0.769 |
| 2 | M10 | 4.22 | 15.81 | 0.595 | 0.885 | 80.3 | 20.0 | 0.662 |
| 3 | M6 | 4.21 | 15.70 | 0.594 | 0.884 | 80.2 | 20.1 | 0.603 |
| 4 | M9 | 4.06 | 14.82 | 0.590 | 0.881 | 79.3 | 20.4 | 0.590 |
| 5 | M11 | 3.95 | 14.43 | 0.585 | 0.880 | 79.8 | 20.3 | 0.553 |
| 6 | M7 | 4.18 | 15.56 | 0.593 | 0.884 | 79.9 | 20.1 | 0.546 |
| 7 | M4 | 4.01 | 14.58 | 0.587 | 0.880 | 79.4 | 20.3 | 0.537 |
| 8 | M8 | 4.39 | 16.49 | 0.596 | 0.885 | 80.1 | 20.2 | 0.510 |
| 9 | M1 | 4.36 | 16.36 | 0.595 | 0.885 | 79.9 | 20.2 | 0.505 |
| 10 | M5 | 4.00 | 14.56 | 0.586 | 0.880 | 79.4 | 20.4 | 0.464 |
| 11 | M12 | 4.04 | 14.73 | 0.584 | 0.880 | 79.9 | 20.3 | 0.327 |
| 12 | M3 | 4.30 | 15.70 | 0.589 | 0.881 | 79.7 | 20.5 | 0.289 |

**S4.1.1 What the composite score measures** The score is described as the mean of twelve normalised fit and predictive metrics, and the twelve columns reported above are, we take it that, exactly those metrics. Because normalisation rescales each metric onto its observed range, each is nominally given equal weight. In practice though, the ordering it produces is not an equal-weight compromise.

**S4.1.2 What can and cannot be said about the ordering** The identity of the highest-ranked specification is not in doubt on any criterion that separates the models at all. M2 has the lowest WAIC, the lowest DIC, the lowest log-score, the highest $R^2$ (LR) and the highest hit rate, and shares the lowest false-alarm rate and the highest coverage; no other specification leads on more than two of the twelve metrics. Its margin over the second-ranked model is nonetheless small: 9.8 units of WAIC, 8.7 of DIC and 4.5 of log-score.

At the other end, the separation of M12 and M3 from the rest is the clearest feature of the table. They are the only two specifications whose DIC exceeds 13,300, standing 30 and 37 units above the highest of the remaining ten (M1, 13,293.4) and 56 and 63 above M2. Their log-scores are likewise 15 and 21 units above the worst of the other ten. Whatever the resolution of the intervening ranks, these two are separated from the remaining ten by a margin an order of magnitude larger than what separates those ten from one another.

Ranks three to ten span 18.7 units of DIC, 18.0 of WAIC and 8.3 of log-score, and contain two exact ties on DIC (M4 and M5, both 13,288.7) that the composite score nonetheless separates by three positions and 0.073 points. In short, the table separates one leading specification and two clearly weaker ones from a middle group of nine that the criteria do not order reliably.

**S4.1.3 Spread of the performance metrics** Across all twelve specifications the metrics varied within narrow ranges: DIC from 13 267.3 to 13 330.7 (a spread of 63 units, or 0.5%), WAIC from 13 271.1 to 13 340.4, the log-score from 6 638.4 to 6 673.8, mean absolute error from 3.95 to 4.39 cases, RMSE from 14.43 to 16.49, the Spearman correlation from 0.584 to 0.596, the area under the ROC curve from 0.880 to 0.885, hit rates from 79.3% to 80.9%, false-alarm rates from 20.0% to 20.5%, and interval coverage from 95.9% to 96.1%. The composite score, by contrast, ranged from 0.29 to 0.77. This happens because normalisation rescales each metric onto the observed range, which makes a difference of 0.005 in the area under the ROC curve visually equivalent to a difference of 63 DIC units. The score is therefore not a neutral summary.

The disagreements between metrics are systematic rather than scattered. The model with the lowest mean absolute error and the lowest RMSE (M11, 3.95 and 14.43) ranks fifth. The models with the highest area under the ROC curve (M10, M8 and M1, all 0.885) occupy ranks two, eight and nine, and the model with the highest Spearman correlation (M8, 0.596) has simultaneously the worst MAE (4.39) and the worst RMSE (16.49) of the twelve. In other words, M8 ranks a neighbourhood–month among its peers better than any other specification while estimating its count worse than any other. The two properties are distinct, and a specification chosen for one is not thereby chosen for the other.

#### S4.2 Relative risks across all twelve specifications

The purpose of fitting twelve specifications was not to select one but to establish which coefficients hold their value when the surrounding covariates change. Table S17 reports every estimated relative risk in the experiment, and Table S18 summarises each covariate across the models containing it.

Table S17: Posterior relative risks for every covariate in every specification, with models in rank order. Entries are posterior means; a dash indicates the covariate is not in that model. Values in *italics* are those whose 95% credible interval includes one. The three terms in the upper block appear in all twelve specifications.

| | M2 | M10 | M6 | M9 | M11 | M7 | M4 | M8 | M1 | M5 | M12 | M3 |
|---|---|---|---|---|---|---|---|---|---|---|---|---|
| Rank | 1 | 2 | 3 | 4 | 5 | 6 | 7 | 8 | 9 | 10 | 11 | 12 |
| *Present in all twelve* | | | | | | | | | | | | |
| Susceptibility index | 2.653 | 2.713 | 2.704 | 2.678 | 2.626 | 2.700 | 2.663 | 2.727 | 2.719 | 2.662 | 2.663 | 2.735 |
| Mosquito abundance (log) | 1.238 | 1.225 | 1.211 | 1.088 | 1.093 | 1.219 | 1.082 | 1.227 | 1.218 | 1.071 | 1.102 | *1.014* |
| Minimum temperature | 1.213 | *1.202* | 1.209 | 1.261 | 1.272 | 1.205 | 1.266 | *1.199* | *1.200* | 1.267 | 1.253 | 1.274 |
| *Environmental* | | | | | | | | | | | | |
| Land surface temperature | — | — | 1.153 | — | — | 1.123 | 1.203 | — | 1.126 | 1.150 | — | 1.183 |
| NDVI | — | 0.821 | — | 0.781 | — | — | — | 0.845 | — | — | — | — |
| *Sanitation* | | | | | | | | | | | | |
| No sewage connection | 1.441 | 1.419 | 1.433 | — | — | 1.454 | — | 1.477 | 1.521 | — | — | — |
| No piped water | — | — | — | 1.363 | 1.159 | — | 1.391 | — | — | 1.391 | 1.230 | 1.222 |
| No waste collection | 0.923 | — | — | — | *0.999* | — | — | — | *0.951* | — | — | 1.083 |
| *Socioeconomic and demographic* | | | | | | | | | | | | |
| Mean household income | — | 0.808 | — | 0.742 | — | 0.857 | — | — | — | 0.796 | — | — |
| Population density | 0.840 | — | — | — | 0.789 | — | — | — | — | — | — | — |
| Residents per household | *1.066* | — | — | — | — | — | — | 1.173 | 1.143 | — | — | — |
| Black/mixed-race | — | — | 1.140 | — | — | — | 1.257 | — | — | — | — | — |
| Illiteracy | — | — | — | — | — | — | — | — | — | — | 1.290 | — |

**S4.2.1 The three terms present in every specification** Three terms appear in all twelve models and can be characterised across the whole experiment.

*The susceptibility index* was the most stable estimate in the analysis: a mean relative risk of 2.687, a range of 2.626 to 2.735, a coefficient of variation of 1.3%, and a credible interval excluding one in every model. The total variation across twelve different covariate sets is 4% of the point estimate, which is smaller than the width of any single model’s credible interval. The caveats attaching to the interpretation of this magnitude, and to the derivation of the index from the case series itself, are set out in the Methods and Discussion of the main text and in Section S5.2.

*Mosquito abundance* carried a relative risk above one in all twelve specifications, with the credible interval excluding one in eleven of them. Its mean was 1.149 and its range 1.014 to 1.238. A positive association between entomological indices and subsequent dengue incidence is expected according to literature[15–18], and the direction of this estimate is the one finding of the experiment that is both unanimous across specifications and independently predicted; on that basis, it is the most secure of the exposure terms.

Table S18: Consistency of each covariate across the specifications containing it. $n$ is the number of such specifications; CV is the coefficient of variation of the posterior mean relative risk. “Same side” records whether the estimate stays on one side of the null across all models; “all significant” whether the 95% credible interval excludes one in every model containing the covariate.

| Covariate | $n$ | Mean RR | Range | CV (%) | Same side | All significant |
|---|---|---|---|---|---|---|
| Susceptibility index | 12 | 2.687 | 2.626–2.735 | 1.3 | yes | yes |
| Minimum temperature | 12 | 1.235 | 1.199–1.274 | 2.6 | yes | no (9/12) |
| Mosquito abundance (log) | 12 | 1.149 | 1.014–1.238 | 7.0 | yes | no (11/12) |
| Land surface temperature | 6 | 1.156 | 1.123–1.203 | 2.7 | yes | yes |
| No sewage connection | 6 | 1.458 | 1.419–1.521 | 2.5 | yes | yes |
| No piped water | 6 | 1.293 | 1.159–1.391 | 7.8 | yes | yes |
| Mean household income | 4 | 0.801 | 0.742–0.857 | 5.9 | yes | yes |
| No waste collection | 4 | 0.989 | 0.923–1.083 | 7.1 | **no** | no (2/4) |
| NDVI | 3 | 0.816 | 0.781–0.845 | 4.0 | yes | yes |
| Residents per household | 3 | 1.127 | 1.066–1.173 | 4.9 | yes | no (2/3) |
| Population density | 2 | 0.815 | 0.789–0.840 | 4.4 | yes | yes |
| Black/mixed-race | 2 | 1.198 | 1.140–1.257 | 6.9 | yes | yes |
| Illiteracy | 1 | 1.290 | — | — | — | yes |

Its *magnitude*, however, is another matter, and the coefficient of variation of 7.0% is the widest among the three shared terms. That dispersion is not random: Section S4.2.6 shows it is almost entirely explained by which sanitation indicator accompanies it. The estimate should therefore be reported with its specification stated. It is also worth recalling that the entomological series required substantial imputation (Section S1.4).

*Minimum temperature* had a mean relative risk of 1.235 and a range of 1.199 to 1.274, with a coefficient of variation of 2.6%. It was above one in every specification but its credible interval excluded one in only nine of the twelve, and in the highest-ranked model its lower bound was 1.011.

###### S4.2.2 Environmental covariates

*Land surface temperature* appears in six specifications (M6, M7, M4, M1, M5, M3) with a mean relative risk of 1.156, a range of 1.123 to 1.203, a coefficient of variation of 2.7%, and a credible interval excluding one in all six. It is among the most stable estimates in the experiment. This stability, however, coexists with poor performance of the models containing it: their ranks are 3, 6, 7, 9, 10 and 12, and they include the lowest-ranked specification. Consistency of a coefficient and quality of the specifications carrying it are separate properties.

*NDVI* appears in three (M10, M9, M8) with a mean of 0.816, a range of 0.781 to 0.845, a coefficient of variation of 4.0%, and a credible interval excluding one in all three. The direction (greener areas at lower risk) is consistent in all three, and the models containing it rank second, fourth and eighth.

Neither environmental covariate is present in the highest-ranked specification, which contains no satellite-derived term at all. One could read this as evidence that the environmental terms are unnecessary, but that reading would misunderstand what the comparison was designed to do. Our objective in this analysis is not to build the best possible predictive model, nor to maximise any single fit criterion, but to characterise which neighbourhood characteristics are associated with dengue incidence and how stable those associations are when the surrounding covariates change. A specification that wins on WAIC or DIC by nine units is not thereby a better description of the underlying risk structure, and the choice between M2 and M10 should not be settled on that basis. What matters for our purposes is that both terms are stable wherever they appear, that their intervals exclude one throughout, and that their directions are interpretable. That the highest-ranked specification happens to contain neither of them is a fact about the information criteria, not a statement about the environmental gradient.

Read on their own terms, both environmental terms carry a clear epidemiological signal. *Land surface temperature* enters with a mean relative risk above one across the six specifications containing it, so warmer neighbourhoods carry the higher incidence: this behaves as a risk factor, and the direction is exactly what the thermal biology of the vector predicts. Higher surface temperatures in the urban core shorten the extrinsic incubation period of the virus, accelerate larval development and increase biting frequency, which is why urban heat islands have been repeatedly implicated in dengue transmission in tropical cities[19–24]. *NDVI*, by contrast, enters with a mean of 0.816, so greener neighbourhoods carry the lower incidence: this is a protective factor, and it is the companion result to the temperature finding, since vegetated surfaces are cooler and the two indices are inversely correlated at this spatial scale. The direction is also consistent with the ecology of the vector, which is highly urbanised and does not thrive in densely vegetated or forest-adjacent settings where artificial containers are scarce. The two estimates thus agree with one another and with the literature[22,24–29], and they are informative about the spatial risk structure even though they do not improve the fit ranking.

###### S4.2.3 Socioeconomic and demographic covariates

The socioeconomic and demographic terms point in a direction that is broadly consistent with the epidemiological literature on dengue. The paragraphs below set out which of them behave as risk factors and which as protective factors in these data.

*Absence of a sewage connection* is the strongest and among the most stable socioeconomic estimates: mean 1.458, range 1.419 to 1.521, CV 2.5%, interval excluding one in all six models containing it. The estimate is above one throughout, so the covariate behaves as a clear risk factor: areas with a larger share of households lacking a sewage connection carry a higher incidence of dengue. The mechanism most often invoked is a behavioural one. Where no sewage network exists, households tend to store water in tanks, drums, barrels and other containers to cover domestic demand, and these containers are among the preferred breeding sites of *Aedes aegypti*. The same absence of drainage infrastructure leaves stagnant water in open channels and poorly drained surfaces, which extends the available larval habitat beyond the household. Our estimate is of the same sign and broadly the same magnitude as those reported for other studiesSantos et al.[22], Myer et al.[25], Farinelli et al.[30], Cardim et al.[31], Almeida et al.[32], Silva et al.[33]. Its extremes correspond to the second-ranked (M10, 1.419) and ninth-ranked (M1, 1.521) specifications, so the variation does not track model quality.

*Absence of piped water* is also positive in all six models containing it with intervals excluding one throughout, but at a lower mean (1.293) and with three times the relative variation (CV 7.8%, range 1.159–1.391). This is likewise a risk factor, and it is best read as the other half of the same mechanism: an unreliable or absent piped supply is precisely what forces households into the storage practices described above[34,35]. That the two indicators cannot be fitted together, and that both are positive, is therefore what one would expect if they are indexing a common underlying condition rather than two independent exposures. The variation here is structured: the estimate is near 1.39 in the three models that also adjust for income or racial composition (M4, M5, M9), and between 1.16 and 1.23 in the three that adjust for population density, illiteracy or waste collection (M11, M12, M3). Given the correlation of $-0.921$ between income and the proportion of Black and mixed-race residents reported in Section S2.4, this most likely reflects the water coefficient absorbing part of a deprivation gradient in the models where that gradient is not otherwise represented.

*Mean household income* appears in four (M10, M9, M7, M5), protective in all four with intervals excluding one throughout: mean 0.801, range 0.742 to 0.857, CV 5.9%. The direction is that of a protective factor: wealthier neighbourhoods show lower incidence. This is the inverse socioeconomic gradient that has been reported repeatedly for dengue in urban settings[23,29,29,30,33,36].[32], and it is usually attributed to the same set of mechanisms as the sanitation terms: better water supply, better waste removal, less need for household storage, and greater access to private healthcare and vector control. The coefficient, however, is estimated jointly with the sanitation indicator in every model that contains it, so what it measures is the income gradient net of sanitation rather than the total association between deprivation and incidence.

*Population density* appears in two (M2, M11) and is protective in both, 0.840 and 0.789, with intervals excluding one. The direction runs against what would be expected if crowding facilitated transmission. A plausible explanation is that this covariate serves as a proxy for verticalisation: densely built, paved areas have fewer detached houses, empty plots, and unpaved yards, and thus fewer outdoor breeding sites[37], and in São Paulo State the mosquito is generally confined to the first four storeys of buildings[20].

*Residents per household* appears in three (M2, M8, M1), above one in all three but with the interval excluding one in only two; its estimate in the highest-ranked model, 1.066 (0.997–1.137), is the weakest of the three. To the extent the term is real, it points in the direction of a risk factor, which is what one would expect: higher household occupancy implies more people per unit of domestic space, more indoor biting opportunities, and more containers per dwelling, all of which have been associated with household-level dengue risk[31,36,38]. The evidence in these data, though, is too weak to rely on.

*The proportion of Black and mixed-race residents* appears in two (M6, M4), 1.140 and 1.257, both with intervals excluding one, and so also behaves as a risk factor. Given the near-perfect inverse correlation with income noted above, this term and mean household income should be understood as two parametrisations of one axis rather than as separable exposures, and no model contains both. The association most plausibly reflects the spatial concentration of structural deprivation, and the differential exposure to vector habitat that comes with it. The association between a higher proportion of Black and mixed-race (pardo) populations and increased disease risk should be interpreted in relation to socioeconomic and structural factors. In Brazilian urban contexts, race and ethnicity largely serve as proxies for historical inequality and spatial marginalization. The higher incidence in these areas thus could signal environmental injustice. The model estimates indicate that disease burden is associated with socio-environmental disparities, which suggests the need for equitable policies that address both vector control and urban inequality[39–42].

###### S4.2.4 Absence of waste collection: the one covariate that changes sign

Absence of waste collection is the only covariate in the experiment that does not stay on one side of the null. It appears in four specifications and takes the values 0.923 (0.868–0.982) in M2, 0.999 (0.942–1.059) in M11, 0.951 (0.890–1.015) in M1 and 1.083 (1.016–1.154) in M3. Two of the four intervals exclude one, and they do so in opposite directions.

The mean of 0.989 and the coefficient of variation of 7.1% in Table S18 both understate the problem: a summary that describes this covariate as “close to the null with moderate variability” conceals that the experiment produces a significantly protective estimate in the best-ranked specification and a significantly harmful one in the worst. The prior expectation, on the same reasoning that applies to the water and sewage terms, would be a risk factor: uncollected waste accumulates discarded containers, tyres and other receptacles that readily become breeding sites. Nothing in our results supports that expectation consistently.

Neither sign can be read as an effect of waste collection. The two signed estimates come from the two models at opposite ends of the ranking. The likeliest reading is that this term has no identified association with incidence in these data and is taking whatever residual spatial contrast the rest of its model leaves available. It appears in the highest-ranked specification, so it cannot be dropped from the reported model, but its coefficient there should not be interpreted: it is close to the null on average, but not consistently.

###### S4.2.5 Covariates appearing in few specifications

Illiteracy appears in one specification (M12, 1.290, 1.194–1.391), and population density and the proportion of Black and mixed-race residents in two each. For a covariate present in a single model no across-model stability can be computed, and the estimate is conditional on that specification alone. That caveat aside, the illiteracy coefficient is above one and its interval excludes one, so it points in the direction of a risk factor, again what one would expect of an education-based marker of deprivation, and consistent with the inverse educational gradient reported for dengue elsewhere[30,31,36]. But M12 ranks eleventh and is one of the two specifications clearly separated from the rest by every criterion, so we treat this estimate as a hypothesis for future work rather than as a result of the present analysis, and we have not drawn conclusions from it in the main text.

**S4.2.6 Mosquito abundance and the sanitation indicator** The dispersion of the mosquito coefficient across specifications is not scattered but splits the experiment cleanly in two. Every specification contains exactly one sanitation indicator, and the six containing absence of a sewage connection (M2, M10, M6, M7, M8, M1) return a mosquito relative risk between 1.211 and 1.238, mean 1.223, with a coefficient of variation of 0.8%. The six containing absence of piped water (M9, M11, M4, M5, M12, M3) return values between 1.014 and 1.102, mean 1.075, with a coefficient of variation of 2.9%. The two ranges do not overlap, and the single specification in which the credible interval for mosquito abundance includes one (M3) belongs to the second group.

The coefficient of variation of 7.0% reported in Table S18 is therefore not a measure of instability in the ordinary sense. It is the spread between two tightly clustered groups, and within either group the estimate is as stable as the susceptibility index. The most likely explanation is that the two sanitation indicators absorb different amounts of the spatial contrast that mosquito abundance would otherwise carry: absence of piped water varies over a wider range across the city than absence of a sewage connection, and where it enters, less of that contrast is left for the entomological term. The practical consequence is that the mosquito estimate should always be reported with the sanitation indicator of its specification stated, and that the two values are not alternative estimates of one quantity but estimates conditional on different adjustments.

### S5 Sensitivity analyses

#### S5.1 Scope and comparability

Three modelling choices were examined: the inclusion and lag of the susceptibility index, the lags applied to mosquito abundance and minimum temperature, and the choice of likelihood family.

#### S5.2 The susceptibility index

**S5.2.1 Fit across lags** *The reference specification.* These analyses were run on the covariate set of the specification identified as M1 in Table S15, which contains land surface temperature, residents per household, absence of a sewage connection and absence of waste collection. That specification ranked ninth of twelve in the model comparison. The results therefore describe the behaviour of that covariate set, and not that of the highest-ranked specification, which contains no environmental term. Where a conclusion is likely to be specific to the reference set, this is stated.

The suceptility index was removed, and then reintroduced at lags of zero to four months, with all specifications fitted to the same 5 520 observations (Table S19).

Fit is best at a one-month lag, degrades substantially at two months, and at three months is marginally worse than omitting the index altogether, before improving again at four.

We draw two cautious inferences. First, the published two-month lag is not the best-fitting choice among those tested, and its position on the profile sits between two settings that differ from it by several hundred DIC units in opposite directions. Second, the index's relationship with incidence is not a stable function of delay. We have used this lag based on the mentioned previous study[43], for which a causal association between $Lambda(t)$ and the number of dengue cases is found across a series of significant lags, particularly of up to 10 weeks. Nevertheless, the lag corresponding to two months was used as it is the second lag

Table S19: Fit of the reference specification without the susceptibility index and with it at five lags. All models are fitted to the same 5 520 observations. $\Delta$ values are relative to the model without the index; negative values favour including it. The zero-lag specification is reported for completeness and is not a candidate, for the reason given in the text.

| Specification | DIC | WAIC | $\Delta$DIC | $\Delta$WAIC |
| --- | ---: | ---: | ---: | ---: |
| Without the index | 13 364.7 | 13 344.1 | 0 | 0 |
| Index at lag 0 | 12 982.9 | 12 988.9 | −381.8 | −355.2 |
| Index at lag 1 | 12 510.4 | 12 531.4 | −854.3 | −812.7 |
| Index at lag 2 (as published) | 13 117.2 | 13 123.3 | −247.5 | −220.8 |
| Index at lag 3 | 13 380.7 | 13 379.5 | +16.0 | +35.4 |
| Index at lag 4 | 13 268.7 | 13 253.7 | −96.0 | −90.4 |

with the highest prediction skill. The first one corresponded to no lag between $\Lambda$ and the number of cases. However, this lag leads to data leakage, as it uses the number of cases at time $t$ to calculate $\Lambda$, which would then be used as a predictor of the number of cases. For applications in real surveillance contexts, this is not desirable, as the number of cases at a certain time $t$ suffer from notification delays, making accurate calculation of $\Lambda$ in real time impossible.

The zero-lag specification is reported for completeness only. Because the index is computed in part from contemporaneous cases, using it at lag zero amounts to predicting a month's counts from a quantity derived from those counts.

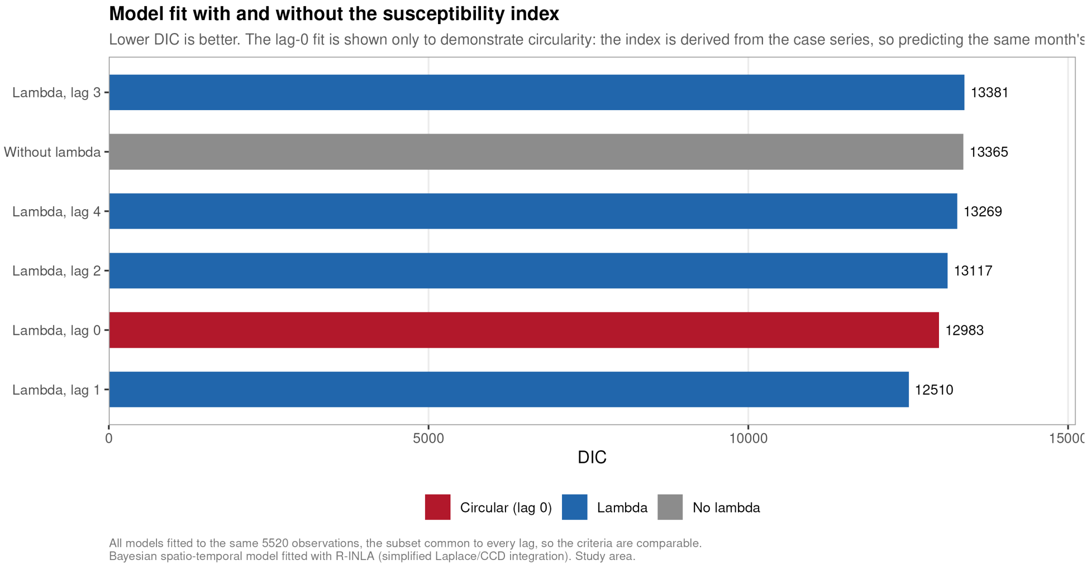

Figure S17: Fit of the reference specification without the susceptibility index and with it at each lag. The irregular profile, and in particular the deterioration at a three-month lag to below the level of the model omitting the index, is discussed in the text.

###### S5.2.2 Effect on the remaining coefficients

The question of more consequence is whether the substantive coefficients depend on how the index is specified. Across the five specifications, five of the six remaining covariates were stable (Table S20 and Figure S18). The standard deviation of the log relative risk was below 0.05 for all of them, and their estimated direction did not change.

Minimum temperature behaved differently. Its estimate ranged from 0.960 to 1.899 across the five specifications, an amplitude of almost twofold, with a standard deviation of the log relative risk of 0.250; its direction was not consistent, and its credible interval excluded one in only three of the five. This coefficient is not well identified in the presence of the index, and its value in the published specification can only be read as conditional on the lag chosen for the index.

Table S20: Variation of each remaining coefficient across the five susceptibility-index specifications. Amplitude is the ratio of the largest to the smallest estimate. The final column gives the percentage of specifications in which the 95% credible interval excluded one.

| Covariate | Mean RR | Range | SD of logRR | Direction consistent | Interval excludes 1 (%) |
|---|---:|---:|---:|:---:|:---:|
| Minimum temperature | 1.299 | 0.960–1.899 | 0.250 | no | 60 |
| Mosquito abundance (log) | 1.259 | 1.190–1.348 | 0.047 | yes | 100 |
| No sewage connection | 1.526 | 1.459–1.573 | 0.028 | yes | 100 |
| Residents per household | 1.144 | 1.118–1.167 | 0.016 | yes | 100 |
| No waste collection | 0.948 | 0.937–0.960 | 0.010 | yes | 0 |
| Land surface temperature | 1.129 | 1.120–1.144 | 0.009 | yes | 100 |

Two further observations follow from the same table and from Figure S18. Absence of a sewage connection was among the most stable coefficients, varying by less than 8% across specifications that differ by more than 850 DIC units, which suggests its estimate does not depend on how the temporal component is handled. Absence of waste collection was equally stable in magnitude but its interval excluded one in none of the five specifications, reinforcing the reading given in the main text that this coefficient is consistently close to the null rather than consistently informative. The figure makes the contrast between these two cases visible at a glance: the sewage estimates sit in a tight vertical band above the null, while the waste-collection estimates cluster equally tightly just below it.

#### S5.3 Lag structure of the exposure variables

Mosquito abundance was refitted at lags of zero to five months and minimum temperature at lags of zero to four, each sweep holding all other components fixed. Within a sweep, every model is fitted to the observations available at the longest lag, so that shorter lags gain no advantage from retaining more rows. The fit and effect profiles for both sweeps are shown together in Figure S19, which we refer to throughout this subsection.

**S5.3.1 Mosquito abundance** Fit improved substantially at the longest lags tested (Table S21 and the upper panel of Figure S19). The five-month lag gave the lowest DIC, 193.7 units below the published three-month lag. The estimated relative risk, however, moved in the opposite direction: it was between 1.21 and 1.32 at lags of zero to four, with intervals excluding one throughout, and fell to 1.059 (0.990–1.131) at five months, where the interval includes the null value. The divergence between the two panels of Figure S19 (fit improving monotonically with lag while the effect weakens) is the pattern we discuss below.

Table S21: Mosquito abundance at six lags, all fitted to the same 5 520 observations. RR is the relative risk of the mosquito term with its 95% credible interval.

| Lag (months) | DIC | WAIC | RR (95% CrI) |
|:---:|---:|---:|:---|
| 0 | 13 103.1 | 13 111.3 | 1.321 (1.233–1.414) |
| 1 | 13 118.0 | 13 126.7 | 1.224 (1.141–1.311) |
| 2 | 13 119.3 | 13 127.3 | 1.231 (1.148–1.318) |
| 3 (as published) | 13 117.5 | 13 123.7 | 1.230 (1.150–1.315) |
| 4 | 13 009.4 | 13 013.3 | 1.213 (1.134–1.297) |
| 5 | 12 923.9 | 12 928.1 | 1.059 (0.990–1.131) |

This combination (the best-fitting lag being the one at which the exposure is no longer distinguishable

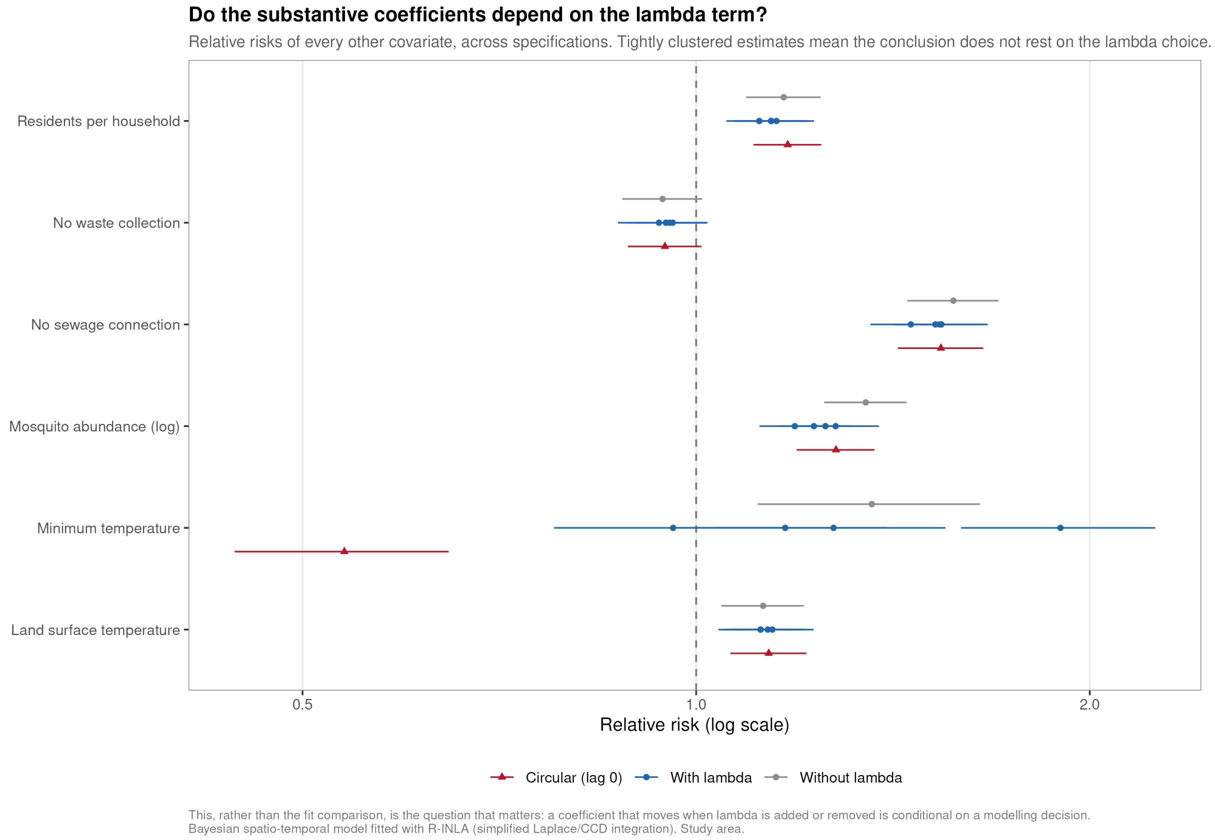

Figure S18: Relative risks of each covariate across six specifications of the susceptibility index: the model omitting it, and the model including it at lags of zero to four months. Every covariate is represented by the same six estimates. Where those estimates are nearly identical, as for land surface temperature and absence of waste collection, the points overlap and the row reads as a single thick marker; where they differ, as for minimum temperature, the points separate and the row appears to contain several distinct groups. That visual contrast is the result: five covariates vary by 7% or less across the six specifications, while minimum temperature varies by a factor of two. For that covariate the estimates run, from left to right: 0.538 at lag zero (red), 0.960 at lag three, 1.170 at lag two, 1.274 at lag four, 1.362 for the model without the index (grey), and 1.899 at lag one. The ordering is not monotonic in the lag: the two most extreme values are the adjacent lags zero and one, and the specification used in the main analysis (lag two) sits near the middle. The isolated estimate near 1.9 is therefore the one-month lag, which is also the best-fitting of the specifications tested. The zero-lag estimate is reported for completeness only; it is excluded from the stability summary in Table S20, which is why the range given there begins at 0.960 rather than at the lower value visible here.

from the null) means that the two criteria point in different directions. Adopting the five-month lag on the basis of fit would entail reporting that mosquito abundance has no detectable association with incidence; retaining the three-month lag preserves a detectable association at a cost of 194 DIC units. We have retained the three-month lag, which was fixed a priori on the basis of the combined extrinsic and intrinsic incubation periods and the interval to notification[44,45]. That choice is made on causal grounds rather than on fit, and we should be explicit about what this implies: the fit-optimal lag is not the one we report, so the published estimate rests on an external biological argument rather than on the information criteria. This is the same logic that runs through the whole section (even where a longer lag fits better, we prefer the specification that corresponds to a defensible transmission mechanism) and it should be read as a strength of the design rather than as a limitation of it.

###### S5.3.2 Minimum temperature

The estimates for minimum temperature varied more than any other quantity examined in this section (Table S22 and the lower panels of Figure S19). The relative risk was 0.578 (0.481–0.688) at lag zero, rose through 1.177 at one month and 1.739 at two, fell to 1.267 at three, and reached 2.353 (1.943–2.823) at four months, where fit was also best. The direction of the estimate changes across the range, and its magnitude varies by a factor of four.

Table S22: Minimum temperature at five lags, all fitted to the same 5 568 observations.

| Lag (months) | DIC | WAIC | RR (95% CrI) |
|:---:|---:|---:|:---|
| 0 | 13 250.0 | 13 254.0 | 0.578 (0.481–0.688) |
| 1 (as published) | 13 201.0 | 13 207.1 | 1.177 (0.976–1.406) |
| 2 | 13 168.2 | 13 172.7 | 1.739 (1.435–2.088) |
| 3 | 13 188.2 | 13 194.8 | 1.267 (1.044–1.524) |
| 4 | 12 957.5 | 12 959.0 | 2.353 (1.943–2.823) |

A protective association at lag zero is not readily reconcilable with any mechanism by which minimum temperature would act on transmission, and the whole profile is better taken as evidence that this term is poorly identified than as a description of a delayed effect. Two features of the model plausibly contribute. The covariate is a single city-wide series, so it carries no spatial variation and is identified only from the temporal signal, which it must share with the cyclic seasonal term. And the analysis in Section S5.2 showed this same coefficient to be the one most sensitive to the specification of the susceptibility index. These suggest the temperature term is absorbing residual temporal structure rather than estimating a distinct effect.

The same reasoning about causal grounds applies to the lag we retain here. The one-month lag used in the published analysis was not chosen because it fits best (the four-month lag has a lower DIC by roughly 240 units) but because it corresponds to the interval over which temperature is expected to act on adult survival and on the extrinsic incubation period[44,46]. This point holds for every coefficient reported in the main text: the lag structure of the model was fixed a priori on biological grounds, and the fact that a different lag happens to fit better in this particular series is not by itself a reason to abandon it. The information criteria in this subsection should therefore be read as descriptive of the data at hand, not as a substitute for the causal reasoning that determines which specification is appropriate for the question being asked.

###### S5.3.3 Effect on the remaining coefficients

The remaining coefficients were stable across both sweeps. In the mosquito sweep, the standard deviation of the log relative risk did not exceed 0.037 for any other covariate, and in the temperature sweep it did not exceed 0.053; all directions were consistent. Absence of a sewage connection varied between 1.51 and 1.52 across the two sweeps, and land surface temperature between 1.129 and 1.131.

The substantive socioeconomic and environmental estimates are therefore not sensitive to the lag choices, even though those choices matter considerably for fit.

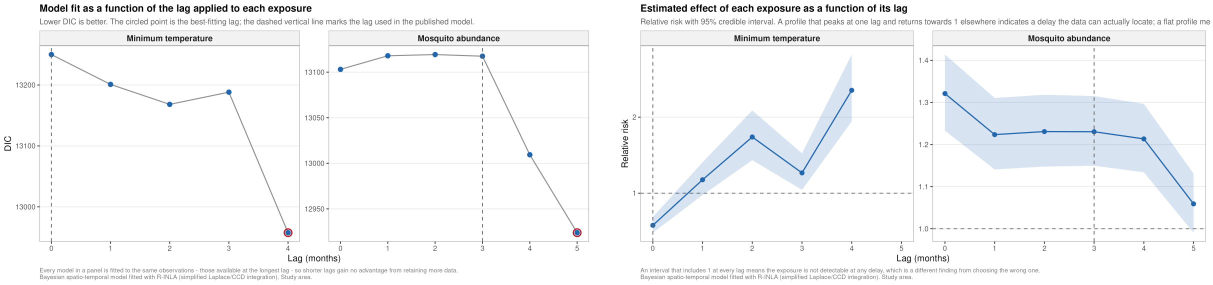

(a) Fit by lag.

(b) Estimated relative risk by lag.

Figure S19: Lag sensitivity of the two exposure variables. Panel (a) shows the fit criteria (DIC and WAIC) as a function of the lag applied to mosquito abundance and to minimum temperature; panel (b) shows the corresponding posterior relative risks with their 95% credible intervals. Dashed vertical lines mark the lags retained in the published analysis, which were chosen on causal grounds rather than on fit. The divergence between the two panels for mosquito abundance (best fit where the effect is weakest) and the change of direction for minimum temperature are discussed in the text.

#### S5.4 Remarks

*The socioeconomic estimates are the most robust element of the model.* Absence of a sewage connection retained a relative risk between 1.44 and 1.57 across every alternative examined here, different socioeconomic parametrisations, five susceptibility-index specifications differing by more than 850 DIC units, and eleven lag settings. Land surface temperature and residents per household were similarly stable. These estimates do not appear to depend on the modelling choices tested.

*Min. Temperature* Minimum temperature changed direction across lags and was the coefficient most sensitive to the specification of the susceptibility index. The index itself showed a varying profile across lags, and mosquito abundance had its best fit at a lag where its effect was not distinguishable from the null.

*Fit varies more with these choices than with the choice of covariates.* The twelve candidate specifications of the main experiment spanned 64 DIC units in total, whereas within the present analyses the lag of the susceptibility index spans 870 units, the mosquito lag 195 and the temperature lag 293. Under these criteria, the specification decisions examined here mattered considerably more for fit than the covariate selection that the main comparison addressed. This tests assess the stability of the socioeconomic estimates.

#### S5.5 Choice of likelihood family

**S5.5.1 The distribution of the counts** Of the 5 616 area–months, 3 820 (68.0%) carry no reported case. The mean count is 3.95 and the variance-to-mean ratio 91.0, so any likelihood used here must carry a dispersion parameter; the question addressed in this subsection is a narrower one, namely whether the excess of zeros requires a zero-inflation component in addition to that dispersion, or whether the negative binomial accommodates it unaided. Writing $\mathfrak{B}^-$ for the negative binomial and $\mathfrak{B}_0^-$ for its zero-inflated form, the reference specification was refitted under both, with formula, data, priors and integration strategy held identical. Four quantities are reported: the information criteria, the estimated hyperparameters, the number of zeros each family implies, and the coverage of its predictive intervals.

**S5.5.2 Fit** The two families were indistinguishable, differing by 2.3 units of DIC and 2.3 of WAIC in favour of the simpler one (Table S23), an order of magnitude below the difference conventionally regarded as substantive. Their CPO log-scores differed by 1.2, also in favour of $\mathfrak{B}^-$.

The direction is consistent across all three criteria: the simpler family fits marginally better. The differences

Table S23: Fit of the reference specification under the two likelihood families, both fitted to the same 5 616 observations. $\Delta$ values are relative to $\mathfrak{B}^-_0$; negative values favour the alternative.

| Family | DIC | WAIC | CPO log-score | $\Delta$DIC | $\Delta$WAIC |
|---|---:|---:|---:|---:|---:|
| $\mathfrak{B}^-$ | 13 291.4 | 13 297.4 | −6651.3 | −2.3 | −2.3 |
| $\mathfrak{B}^-_0$ | 13 293.8 | 13 299.8 | −6652.5 | 0 | 0 |

are small enough that no strong preference can be drawn from them alone, and the remaining subsections examine whether the other quantities separate the two more clearly.

**S5.5.3 Estimated hyperparameters** The two families differ not only in their likelihoods but in what their random effects are left to absorb (Table S24).

Table S24: Posterior means and 95% credible intervals of the hyperparameters under each family. The size parameter is the inverse of the overdispersion; smaller values indicate greater dispersion. Precisions are on the log scale, so a precision of $\tau$ corresponds to a standard deviation of $\tau^{-1/2}$.

| Family | Hyperparameter | Mean | 95% CrI |
|---|---|---:|---|
| $\mathfrak{B}^-$ | Size (1/overdispersion) | 0.648 | 0.584–0.714 |
| | Precision, seasonal term | 0.722 | 0.261–1.557 |
| | Precision, temporal term | 5.047 | 3.088–7.981 |
| $\mathfrak{B}^-_0$ | Size (1/overdispersion) | 0.661 | 0.594–0.733 |
| | Zero-inflation probability | 0.0103 | 0.0022–0.0282 |
| | Precision, seasonal term | 0.719 | 0.260–1.530 |
| | Precision, temporal term | 5.014 | 3.073–7.910 |

The size parameters of the two families are 0.648 and 0.661, with almost entirely overlapping intervals, and their random-effect precisions agree to within 1%. The zero-inflated model is not using its extra component to change how the rest of the model behaves. Its zero-inflation probability is estimated at 0.0103, with an interval running from 0.0022 to 0.0282: a component affecting on the order of one per cent of observations, whose interval extends to about a fifth of its own point estimate. A parameter this weakly identified would not be expected to alter much, and, as the following sections show, it does not.

**S5.5.4 Reproduction of the zero count** Information criteria summarise overall fit; the question at issue is specifically whether a family can generate the observed number of zeros. This was assessed in two ways. The first computes the expected number analytically from the fitted means and the estimated hyperparameters. The second simulates 1 000 replicate datasets from each fitted model’s posterior predictive distribution and counts the zeros in each, which yields an interval rather than a point and, unlike the first, is a check the model can fail.

Analytically, both families reproduce the observed count of 3 820 almost exactly: 3 814.5 under $\mathfrak{B}^-$, an error of $-0.14\%$, and 3 819.3 under $\mathfrak{B}^-_0$, an error of $-0.02\%$. The dispersion parameter alone therefore accounts for the entire excess of zeros in these data, and the zero-inflation component does not improve on it.

**S5.5.5 What the two methods say together** Taken together, the two methods show three things.

*The zero count does not separate the two families.* The observed value of 3 820 falls inside the 95% posterior predictive interval of both, close to the median of each. This check was introduced as a potential discriminator; the specific failure zero inflation exists to remedy is a likelihood that cannot generate

Table S25: Reproduction of the observed zero count (3 820 of 5 616 area–months) under each family, by two methods. The analytic column evaluates $P(Y_i = 0)$ at the posterior mean of each fitted value and sums. The posterior predictive columns summarise the zero counts of 1 000 replicate datasets simulated from each fitted model; $p$ is the proportion of replicates with at least as many zeros as were observed.

| | Analytic | | Posterior predictive | | |
| --- | --- | --- | --- | --- | --- |
| Family | Expected | Error (%) | Median | 95% interval | $p$ |
| $\mathfrak{B}^-$ | 3 814.5 | −0.14 | 3 838 | 3 772–3 901 | 0.70 |
| $\mathfrak{B}_0^-$ | 3 819.3 | −0.02 | 3 842 | 3 774–3 908 | 0.74 |

enough zeros, and on this evidence neither family commits that failure. It is therefore a null result, and one that does not argue for retaining the zero-inflation component.

*The analytic differences are far smaller than the posterior uncertainty.* The gap between the two families is 4.8 zeros. The posterior predictive interval for either is about 130 zeros wide. The analytic figures were therefore being read at a resolution some twenty-seven times finer than the posterior supports, and the apparent superiority of $\mathfrak{B}_0^-$ by about a tenth of a percentage point is not a quantity these data determine. We give the analytic column to one decimal place because that is the precision of the computation, not of the estimate.

*The analytic method is biased low, as expected, and by a measurable amount.* $P(Y_i = 0)$ is convex in the mean, so evaluating it at the posterior mean rather than integrating over the posterior must understate the expected zero count. The predicted direction is what the two columns show, for both families: the posterior predictive medians exceed the analytic values by 23.5 and 22.7 zeros respectively. The agreement between prediction and observation here is a check on the computation rather than a finding about the data, but it does mean the analytic column should be read as a lower bound.

A caveat applies to the posterior predictive check generally: the data are used both to fit the model and to evaluate the replicates, which makes such checks conservative, with $p$ values pulled towards 0.5. The values of 0.70 and 0.74 should therefore not be read as calibrated tail probabilities. A cross-validated version would be the stronger test, and we have not performed one.

###### S5.5.6 What the decision rests on

Since the zero count does not discriminate, the case for the simpler family rests on the other three lines of evidence. The zero-inflation probability is estimated at $\hat{\pi} = 0.0103$ with a 95% credible interval of 0.0022 to 0.0282: a component affecting about one per cent of observations, whose interval spans an order of magnitude and approaches zero, and which is therefore weakly identified. Its inclusion costs 2.4 units of DIC and 2.3 of WAIC (Table S23). And it changes neither the predictive interval width nor any relative risk to three decimal places (Table S27).

In short, the excess of zeros in these data is fully accounted for by overdispersion; a separate structural-zero process is not needed to explain it, and the parameter intended to represent one is estimated at close to zero with little precision. That is a reason to prefer $\mathfrak{B}^-$ on grounds of parsimony and interpretability. It is not a demonstration that $\mathfrak{B}_0^-$ is wrong, and since the two families give the same relative risks, nothing reported in the main text turns on the choice.

###### S5.5.7 Predictive coverage

Information criteria compare families on how well they locate the counts; coverage asks whether the spread each family allows around that location matches the data. The two need not agree, and a family with a favourable criterion but poorly calibrated intervals is of limited use for any predictive application. The 95% posterior predictive interval of each family was computed at its own fitted means and hyperparameters, and the proportion of observations falling inside it recorded (Table S26).

The comparison separates them by nothing: 98.6% against 98.7% coverage, at mean widths of 21.92 and

Table S26: Coverage of the 95% posterior predictive interval under each family, with the mean interval width in cases.

| Family | Coverage (%) | Mean width |
|---|---:|---:|
| $\mathfrak{B}^-$ | 98.6 | 21.92 |
| $\mathfrak{B}_0^-$ | 98.7 | 21.95 |

21.95 cases. The zero-inflation component does not change the width of the predictive distribution any more than it changes its location.

Both families exceed the nominal 95% level, so at this level the intervals are conservative rather than too narrow. Part of the reason is structural: with 68% of the observations equal to zero, an interval whose lower bound is zero contains most of the data at very little cost in width, so a high coverage proportion is not by itself evidence that the predictive distribution is well calibrated; and the mean width is an average across many area–months whose fitted means are near zero. The log-score, which is sensitive to the probability mass a family places on each observed value rather than to whether that value falls inside an interval, is the more informative criterion here, and it ranks $\mathfrak{B}^-$ marginally ahead.

**S5.5.8 Effect on the relative risks** The estimates were essentially unchanged between the two families (Table S27). No relative risk differed by more than 0.009, the largest movement being in the susceptibility index (2.728 to 2.719). No credible interval shifted materially. The two covariates whose intervals include one under $\mathfrak{B}_0^-$, absence of waste collection and minimum temperature, do so equally under $\mathfrak{B}^-$.

Table S27: Relative risks under the two families. Values are $\mathrm{E}[\exp(\beta)]$ with 95% credible intervals.

| Covariate | $\mathfrak{B}^-$ | $\mathfrak{B}_0^-$ |
|---|---|---|
| Susceptibility index | 2.728 (2.530–2.937) | 2.719 (2.524–2.926) |
| No sewage connection | 1.521 (1.411–1.638) | 1.521 (1.410–1.637) |
| Mosquito abundance (log) | 1.219 (1.139–1.302) | 1.218 (1.138–1.301) |
| Minimum temperature | 1.203 (0.998–1.438) | 1.200 (0.996–1.433) |
| Residents per household | 1.142 (1.074–1.213) | 1.143 (1.075–1.214) |
| Land surface temperature | 1.127 (1.052–1.205) | 1.126 (1.052–1.204) |
| No waste collection | 0.950 (0.890–1.014) | 0.951 (0.890–1.015) |

**S5.5.9 Remarks** Four lines of evidence point the same way. $\mathfrak{B}^-$ and $\mathfrak{B}_0^-$ fit equivalently, by DIC, WAIC and log-score alike, with a marginal advantage to the simpler family on each. The dispersion parameter alone reproduces the observed zero count to within 0.1%. The zero-inflation probability is small (0.0103) and weakly identified (0.0022–0.0282), and the remaining hyperparameters are unchanged by its presence. Neither the point estimates nor the predictive intervals differ between the two families. On this evidence the zero-inflation component does not appear to be necessary in these data, and the simpler family would be defensible.

The implication is a modest one. The published results are not altered by this analysis, since the two families give the same relative risks to three decimal places, and nothing reported in the main text would change were the model refitted under $\mathfrak{B}^-$. What the analysis does suggest is that the excess of zeros in these data is a consequence of overdispersion rather than of a distinct structural process, and that describing it as zero inflation attributes to a separate mechanism something the count distribution already accommodates. Whether that distinction matters depends on the interpretation being placed on the zeros; where the intention is to model areas or periods in which transmission could not occur, the present data do not appear to support such a component.

### S6 Software and reproducibility

All analyses were implemented in R. Spatial processing used `terra`[47] and `sf`[48]; models were fitted with `R-INLA`. Both pipelines are organised as sequences of independent modules driven by a single configuration file, and were executed inside a Singularity container so that library versions are fixed across runs.

Monthly dengue case counts at the neighbourhood level were obtained from the Notifiable Diseases Information System (SINAN) of the Brazilian Ministry of Health via the Santos municipal health surveillance service, and entomological surveillance data (*Aedes aegypti* trap counts and the number of traps per neighbourhood–month) were obtained from the same service upon request. Neither dataset is publicly available at this spatial resolution, as neighbourhood-level case records carry a risk of individual re-identification; both may be requested directly from the Secretaria Municipal de Saúde de Santos. Climatic variables were obtained from the Mosqlimate platform[49,50], which distributes data derived from the ERA-5 Copernicus reanalysis, and are openly accessible through its API. Landsat Collection 2 Level-2 Science Products are openly available from the USGS[1], and the pipeline used to derive the land surface temperature and NDVI covariates from them is available at `https://github.com/G-Vian/landsat-ndvi-lst`. Socioeconomic and demographic indicators are openly available from the 2010 Brazilian Census[51], with the extraction sources listed in Supplementary Table S2.

### References

1 U.S. Geological Survey. Landsat collection 2 Level-2 science products, . https://www.usgs.gov/landsat-missions/landsat-collection-2-level-2-science-products (accessed 2026-08-30).

2 U.S. Geological Survey. Landsat collection 2 level-1 data. https://www.usgs.gov/landsat-missions/landsat-collection-2-level-1-data, 2024.

3 U.S. Geological Survey. How do i use a scale factor with Landsat Level-2 science products?, . Scale factors, additive offsets, fill values and valid ranges. https://www.usgs.gov/faqs/how-do-i-use-a-scale-factor-landsat-level-2-science-products (accessed 2026-08-30).

4 Rouse JW, Haas RH, Schell JA, Deering DW. Monitoring vegetation systems in the Great Plains with ERTS. In *Third Earth Resources Technology Satellite-1 Symposium*, volume 1 of *NASA SP-351*, pages 309–317, Washington, DC, 1974. NASA.

5 Tucker CJ. Red and photographic infrared linear combinations for monitoring vegetation. *Remote Sensing of Environment* 1979; **8**: 127–150.

6 Malakar NK, Hulley GC, Hook SJ, Laraby K, Cook M, Schott JR. An operational land surface temperature product for Landsat thermal data: Methodology and validation. *IEEE Transactions on Geoscience and Remote Sensing* 2018; **56**: 5717–5735.

7 Cook M, Schott JR, Mandel J, Raqueno N. Development of an operational calibration methodology for the Landsat thermal data archive and initial testing of the atmospheric compensation component of a land surface temperature (LST) product from the archive. *Remote Sensing* 2014; **6**: 11244–11266.

8 Voogt JA, Oke TR. Thermal remote sensing of urban climates. *Remote Sensing of Environment* 2003; **86**: 370–384.

9 Zhu Z, Woodcock CE. Object-based cloud and cloud shadow detection in Landsat imagery. *Remote Sensing of Environment* 2012; **118**: 83–94.

10 Zhu Z, Wang S, Woodcock CE. Improvement and expansion of the Fmask algorithm: cloud, cloud shadow, and snow detection for Landsats 4–7, 8, and Sentinel 2 images. *Remote Sensing of Environment* 2015; **159**: 269–277.

11 U.S. Geological Survey. CFMask algorithm, . Landsat Missions documentation. https://www.usgs.gov/landsat-missions/cfmask-algorithm (accessed 2026-08-30).

12 Foga S, Scaramuzza PL, Guo S, et al. Cloud detection algorithm comparison and validation for operational Landsat data products. *Remote Sensing of Environment* 2017; **194**: 379–390.

13 Skakun S, et al. Cloud Mask Intercomparison eXercise (CMIX): An evaluation of cloud masking algorithms for Landsat 8 and Sentinel-2. *Remote Sensing of Environment* 2022. VERIFY volume, pages and full author list before submission.

14 Roy DP, Kovalskyy V, Zhang HK, et al. Characterization of Landsat-7 to Landsat-8 reflective wavelength and normalized difference vegetation index continuity. *Remote Sensing of Environment* 2016; **185**: 57–70.

15 Cromwell EA, Stoddard ST, Barker CM, et al. The relationship between entomological indicators of aedes aegypti abundance and dengue virus infection. *PLoS neglected tropical diseases* 2017; **11**: e0005429.

16 Liyanage P, Tozan Y, Tissera HA, Overgaard HJ, Rocklöv J. Assessing the associations between aedes larval indices and dengue risk in kalutara district, sri lanka: a hierarchical time series analysis from 2010 to 2019. *Parasites & vectors* 2022; **15**: 277.

17 Yadav D, Raj A, Vijayan SM. Effectiveness of vector control interventions in preventing dengue outbreaks: A systematic review and meta-analysis. *Journal of Chemical Health Risks* 2025; **15**: 2250.

18 Bowman LR, Runge-Ranzinger S, McCall PJ. Assessing the relationship between vector indices and dengue transmission: a systematic review of the evidence. *PLoS neglected tropical diseases* 2014; **8**: e2848.

19 Nakhapakorn K, Sancharoen W, Mutchimwong A, et al. Assessment of urban land surface temperature and vertical city associated with dengue incidences. *Remote Sensing* 2020; **12**: 3802.

20 Araújo RV, Albertini MR, Costa-da Silva AL, et al. São paulo urban heat islands have a higher incidence of dengue than other urban areas. *The Brazilian Journal of Infectious Diseases* 2015; **19**: 146–155.

21 De Azevedo TS, Bourke BP, Piovezan R, Sallum MAM, et al. The influence of urban heat islands and socioeconomic factors on the spatial distribution of aedes aegypti larval habitats. *Geospatial health* 2018; **13**.

22 Santos JPC, Honório NA, Barcellos C, Nobre AA. A perspective on inhabited urban space: land use and occupation, heat islands, and precarious urbanization as determinants of territorial receptivity to dengue in the city of rio de janeiro. *International Journal of Environmental Research and Public Health* 2020; **17**: 6537.

23 Santos SAFd, Karam HA. Partitioned variance analysis of dengue incidence in rio de janeiro city: Exploring the impact of urban thermal structure and neighborhood clustering. *Anuário do Instituto de Geociências* 2025; **48**: e58204.

24 Sureshkumar S, Shekhar S. Impact of urban heat island effect on dengue incidence: a remote sensing approach using thermal and high-resolution optical imagery. *BMC Public Health* 2025; **25**: 2914.

25 Myer MH, Campbell SR, Johnston JM. Spatiotemporal modeling of ecological and sociological predictors of west nile virus in suffolk county, ny, mosquitoes. *Ecosphere* 2017; **8**: e01854.

26 Gibb R, Colón-González FJ, Lan PT, et al. Interactions between climate change, urban infrastructure and mobility are driving dengue emergence in vietnam. *Nature communications* 2023; **14**: 8179.

27 Araújo MRd. *Incidência de dengue e suas características socioeconômicas e ambientais na zona urbana de Manaus*. PhD thesis, Universidade de São Paulo, 2025.

28 Andrade AC, Falcão LAD, Borges MAZ, Leite ME, Espírito Santo MMd. Are land use and cover changes and socioeconomic factors associated with the occurrence of dengue fever? a case study in minas gerais state, brazil. *Resources* 2024; **13**: 38.

29 Zellweger RM, Cano J, Mangeas M, et al. Socioeconomic and environmental determinants of dengue transmission in an urban setting: An ecological study in nouméa, new caledonia. *PLoS Neglected Tropical Diseases* 2017; **11**: e0005471.

30 Farinelli EC, Baquero OS, Stephan C, Chiaravalloti-Neto F. Low socioeconomic condition and the risk of dengue fever: A direct relationship. *Acta Tropica* 2018; **180**: 47–57.

31 Cardim LL, Teixeira MdG, Costa MdCN, et al. Socioeconomic markers of dengue mortality in the 100 million brazilian cohort (2007–2018): A nationwide registry-based cohort study. *PLoS neglected tropical diseases* 2025; **19**: e0013660.

32 Almeida ASd, Medronho RdA, Valencia LIO. Análise espacial da dengue e o contexto socioeconômico no município do rio de janeiro, rj. *Revista de Saúde Pública* 2009; **43**: 666–673.

33 Silva MdSd, Branco MdRFC, Aquino J, et al. Spatial-temporal analysis of dengue deaths: identifying social vulnerabilities. *Revista da Sociedade Brasileira de Medicina Tropical* 2017; **50**: 104–109.

34 Gómez-Dantés H, Willoquet JR. Dengue in the americas: challenges for prevention and control. *Cadernos de Saúde Pública* 2008.

35 Barrera R, Amador M, MacKay AJ. Population dynamics of aedes aegypti and dengue as influenced by weather and human behavior in san juan, puerto rico. *PLoS neglected tropical diseases* 2011; **5**: e1378.

36 Kikuti M, Cunha GM, Paploski IA, et al. Spatial distribution of dengue in a brazilian urban slum setting: role of socioeconomic gradient in disease risk. *PLoS neglected tropical diseases* 2015; **9**: e0003937.

37 Chan Y, Ho B, Chan K. Aedes aegypti (l.) and aedes albopictus (skuse) in singapore city: 5. observations in relation to dengue haemorrhagic fever. *Bulletin of the World Health Organization* 1971; **44**: 651.

38 Stewart-Ibarra AM, Ryan SJ, Beltrán E, Mejía R, Silva M, Muñoz Dengue vector dynamics (aedes aegypti) influenced by climate and social factors in ecuador: Implications for targeted control. *PLoS ONE* 2013; **8**: e78263.

39 Barata RB. Como e por que as desigualdades sociais fazem mal à saúde. Editora Fiocruz, 2009.

40 Werneck J. Racismo institucional e saúde da população negra. *Saúde e sociedade* 2016; **25**: 535–549.

41 dos Santos Alves M, de Araújo WC, da Silva FAM. Uma revisão sistemática da literatura: análise sobre desigualdade estrutural em decorrência de casos de dengue e sua influência no cenário brasileiro. *Research, Society and Development* 2021; **10**: e71101119355–e71101119355.

42 Mendoza GE, Moreira CJ, Sornoza BR, Merchán L, Andrade MK. Determinantes sociales de la salud asociados al dengue en américa del sur: revisión sistemática. *Revista Gregoriana de Ciencias de la Salud* 2025; **2**: 138–149.

43 Cammarota D, Coutinho RM, Santos K, Kraenkel RA, Suesdek L. Untangling causal effects of climate and vector abundance on dengue. Manuscript under review on Nature Communications, 2026.

44 Watts DM, Burke DS, Harrison BA, Whitmire RE, Nisalak A. Effect of temperature on the vector efficiency of aedes aegypti for dengue 2 virus. *The American journal of tropical medicine and hygiene* 1987; **36**: 143–152.

45 Tjaden NB, Thomas SM, Fischer D, Beierkuhnlein C. Extrinsic incubation period of dengue: knowledge, backlog, and applications of temperature dependence. *PLoS neglected tropical diseases* 2013; **7**: e2207.

46 Mordecai EA, Cohen JM, Evans MV, et al. Detecting the impact of temperature on transmission of zika, dengue, and chikungunya using mechanistic models. *PLoS neglected tropical diseases* 2017; **11**: e0005568.

47 Hijmans RJ. *terra: Spatial Data Analysis*, 2024. https://CRAN.R-project.org/package=terra. R package.

48 Pebesma E. Simple features for R: Standardized support for spatial vector data. *The R Journal* 2018; **10**: 439–446.

49 Ganem F, et al. Mosqlimate: a platform to providing automatable access to data and forecasting models for arbovirus disease. *arXiv preprint arXiv:2410.18945* 2024. doi: 10.48550/arXiv.2410.18945.

50 Mosqlimate Project. Mosqlimate api documentation: Climate data, 2026. Acessado em: 21 maio 2026. https://api.mosqlimate.org/docs/datastore/GET/climate/.

51 IBGE I. Censo demográfico 2010. *IBGE: Insituto Brasileiro de Geografia e* 2010.
